# Nutrient profiling models and ultra-processed food consumption in relation to childhood obesity risk: a prospective study in the ALSPAC cohort

**DOI:** 10.64898/2026.12.14.26370404

**Authors:** Mathuramat Seesen, Kiara Chang, Christopher Millett, Fernanda Rauber, Renata B Levy, Mathilde Touvier, Edward W Gregg, Gyorgy Scrinis, Eszter P Vamos

## Abstract

**Background:** High fat, sugar and salt (HFSS) nutrient profiling models (NPMs) underpin policies aimed at improving dietary quality and child health, yet prospective evidence linking HFSS classifications to childhood obesity risk remains limited. Ultra-processed food (UPF) consumption is increasingly considered in research and policy, but has not been evaluated alongside HFSS classifications within the same population.

**Methods:** We analysed data from the Avon Longitudinal Study of Parents and Children (ALSPAC) prospective cohort. Three-day food diaries at ages 7, 10, and 13 years assessed baseline dietary intake. Primary exposures (%g/day of total food intake) were categorised by Nova (UPF) and three HFSS models: the UK 2004-2005 NPM (HFSS-UK), the Pan American Health Organization NPM (HFSS-PAHO) and the revised 2018 UK model (HFSS-UK2018). Multivariable Cox regression estimated associations with obesity defined by body mass index (BMI), waist-to-height ratio, body fat percentage, and fat mass index.

**Findings:** Among 7,814 participants followed for a median of 10.5 years (50.3% girls; 89.5% White; 808-1,902 incident cases across outcomes), higher UPF consumption was consistently associated with greater hazards across all obesity outcomes. Comparing the highest versus lowest quartile, UPF intake was associated with higher hazard of BMI-defined obesity (HR 1.4, 95% CI 1.2–1.6), with similar associations for other outcomes. HFSS-PAHO showed comparable associations (BMI-defined obesity HR 1.3, 1.1–1.5). HFSS-UK associations were less consistent, whereas HFSS-UK2018 was associated with a 4-7% higher hazard in three of four outcomes per 10% increase. Associations for intakes classified as both UPF and HFSS were consistent with those for UPF and HFSS consumption analysed separately.

**Interpretation:** Dietary classification approach influenced associations with childhood obesity. The current UK model showed weaker associations than the revised HFSS-UK2018, while UPF and HFSS-PAHO showed consistent associations. These differences highlight the importance of evaluating food classification approaches against health outcomes when informing dietary policy.

## Introduction

Obesity remains a global public health challenge, prompting governments to adopt policies to improve dietary quality and reducing exposure to unhealthy foods, particularly among children^1^. Central to many of these policies is the identification of foods considered less healthy, often operationalised through high fat, sugar and salt (HFSS) nutrient profiling models, some of which also account for beneficial components^2,3^. HFSS classifications underpin regulatory actions worldwide, including restrictions on food marketing, product placement, fiscal measures, and front-of-pack labelling^1,4^. However, multiple HFSS classifications exist with differences in nutrient thresholds and scoring approaches affecting which foods are classified as HFSS and the interpretation of policy-relevant evidence^2,3^.

Prominent examples include the UK Food Standards Agency Nutrient Profiling Model (FSA NPM), which scores products based on nutrients to limit and beneficial components, and the Pan American Health Organization Nutrient Profile Model^5^, which applies fixed nutrient thresholds without compensatory scoring and additionally considers non-nutritive sweeteners^6,7^. Although HFSS models are policy instruments rather than consumer-facing tools, their use assumes they capture dietary exposures relevant to obesity risk^8^. However, evidence linking HFSS classifications to obesity risk remains limited, particularly in children and adolescents, with studies predominantly relying on cross-sectional data^9^.

In recent years, ultra-processed foods (UPF), defined by the Nova system according to the degree and purpose of food processing, have gained prominence in public health research and policy debate^4,10^. Although UPF consumption has been consistently associated with obesity and other adverse health outcomes in adults, evidence in children is still evolving, and the role of the UPF concept relative to nutrient profiling approaches continues to be explored^10^. This evidence is particularly relevant in the UK, where UPF consumption is among the highest reported internationally, particularly among children, and where the food system has been identified as requiring structural change to address persistently high levels of obesity^11,12^. Despite growing recognition of the potential role of food processing characteristics, current UK regulatory approaches remain largely focused on HFSS definitions^11^.

To our knowledge, prospective evaluation of HFSS classifications in relation to childhood obesity remains scarce, and no study has directly compared multiple HFSS classifications with UPF within the same population^9^. This prospective cohort study therefore examines HFSS (PAHO and FSA NPM) and UPF consumption in relation to obesity risk in the Avon Longitudinal Study of Parents and Children (ALSPAC) UK birth cohort to assess how different dietary classification approaches identify exposures associated with obesity risk in children.

## Methods

### Data Source

ALSPAC is a prospective cohort of children born to 14,541 pregnancies among 14,203 women in Avon, England, between 1 April 1991 and 31 December 19921^3,14^. Cohort details have been described previously^15^. Ethical approval was obtained from the ALSPAC Ethics and Law Committee and the Local Research Ethics Committees, and all participants provided informed consent. Please note that the study website contains details of all the data that is available through a fully searchable data dictionary and variable search tool (http://www.bristol.ac.uk/alspac/researchers/our-data/). In the core sample, 13,988 children were alive at one year of age. This number increased to 14,901 when children recruited from age 7 onwards were included. Of these, 9,034 attended at least one clinic visit between ages 7 and 24 years and were eligible for the study. After excluding children with missing baseline dietary or adiposity data, the analytical sample comprised 7,814 participants (**Figure 1**).

**Figure 1:**
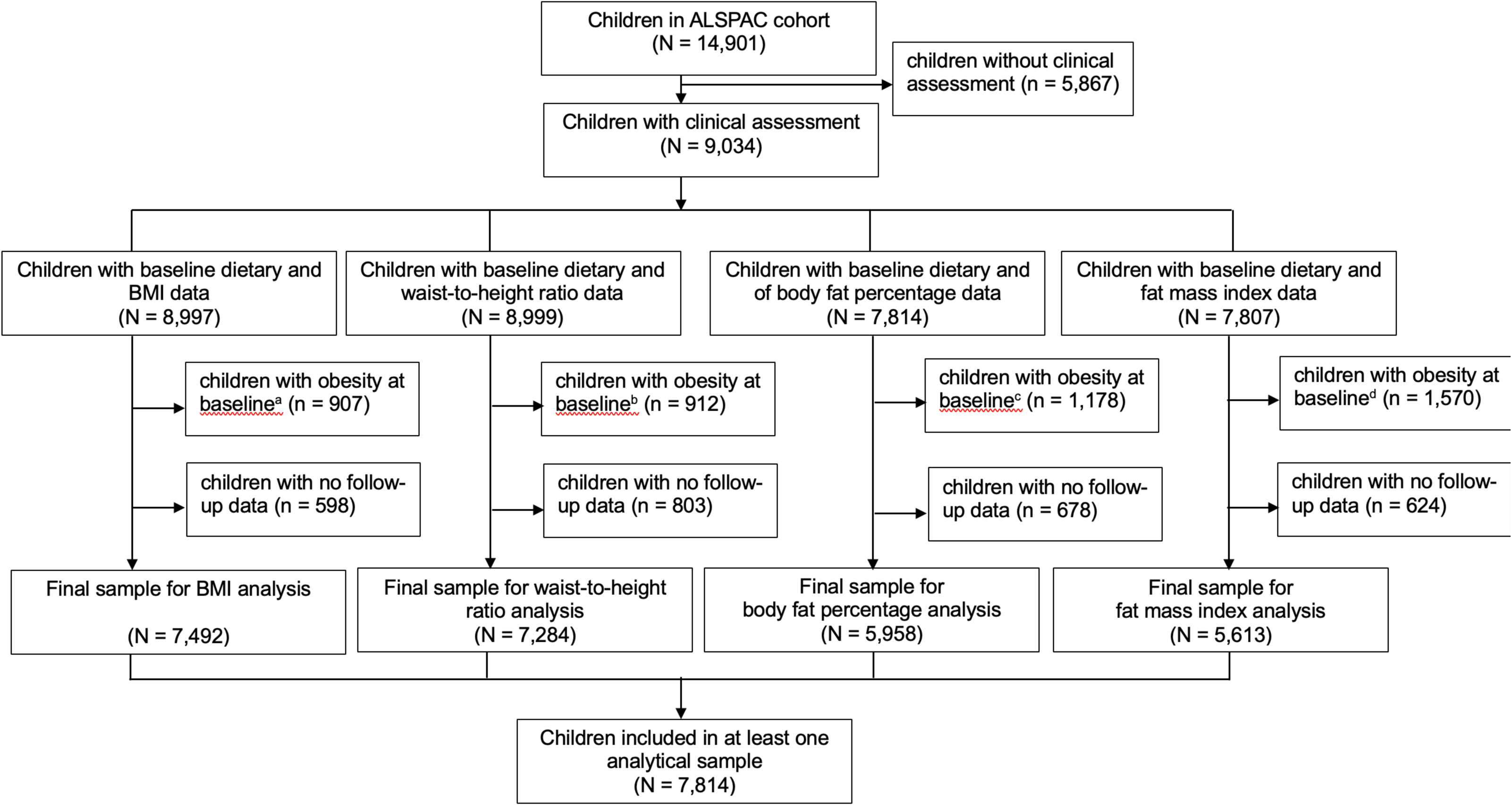
Flowchart of participants from the Avon Longitudinal Study of Parents and Children (ALSPAC) included in this study.

### Study exposures

Dietary exposures were derived from 3-day food diaries collected at ages 7, 10, and 13 years, with exposure defined at that assessment. At age 7, diaries were completed by caregivers; at ages 10 and 13, children completed diaries with parental assistance^16^. Dietary intake was recorded over two weekdays and one weekend day; records were coded using DIDO (Data In, Diet Out), with nutrient composition derived from McCance and Widdowson’s 5th Edition food composition tables^16^. Alcohol and dietary supplements were excluded.

Four dietary exposures were examined. UPFs were classified using the Nova classification, as previously described (**Supplementary Table 1**)^15,17,18^. HFSS classification was based on three nutrient profiling models (NPMs): the UK FSA NPM (HFSS-UK; 2004-2005), currently used in UK policy, the PAHO NPM (HFSS-PAHO)^6,7^, and the revised UK FSA model (HFSS-UK2018; 2018), which has not been implemented in UK policy^19^.

The FSA NPM model (HFSS-UK) uses a scoring system assigning points for nutrients to limit (energy, saturated fat, total sugars, sodium) and subtracting points for beneficial components (fruit, vegetables and nuts, fibre, and protein)^6^. The PAHO model (HFSS-PAHO) classifies products as HFSS if they exceed thresholds for nutrients associated with adverse health outcomes or contain non-sugar sweeteners^7^. As specified by PAHO, unprocessed or minimally processed foods, culinary ingredients, and freshly prepared dishes were excluded (corresponding to Nova 1 and 2 groups)^7^. HFSS-UK2018 retains the scoring framework but replaces total sugars with free sugars, updates references values and scoring thresholds and adds seeds to the fruits, vegetables and nuts component^19^. FSA NPM classifications were also restricted to processed and ultra-processed items (Nova 3 and 4 groups) to reflect the packaged food categories targeted by UK HFSS policies and align the analyses^20^. However, secondary analyses extended the application of HFSS-UK and HFSS-UK2018 models to all food groups without exemption.

Some components required for HFSS classifications were unavailable in ALSPAC dietary data. These included percentages of fruit, vegetable and nut content for the UK FSA model and free sugar content for PAHO and HFSS-UK2018. These missing components were estimated by mapping ALSPAC food groups to corresponding food groups from the UK National Diet and Nutrition Survey (NDNS; years 1-4; 2008/09-2011/12), from which these components were assigned^12,21^ (**Supplementary Methods and Supplementary Table 2)**.

Participants were categorised into quartiles according to baseline consumption of UPF, HFSS-UK, HFSS-PAHO, HFSS-UK2018 and exposures of UPF overlapping with each respective HFSS model. The primary exposure metric was the percentage contribution to total daily food intake by weight (% g/day), and energy-based exposure estimates (% kcal/day) were examined in supplementary analyses.

### Outcomes

Study outcomes were adiposity measures, including body mass index (BMI), waist-to-height ratio, percentage body fat, and fat mass index. These were derived from anthropometric and body composition measurements collected by trained staff during up to 10 repeated clinical assessments, conducted approximately annually between ages 7 and 17 years and again at age 24 years. Adiposity measurement timing and frequency are summarised in **Supplementary Table 3**. Standardised protocols were used at all assessments^22^.

Height was measured using stadiometer (Harpenden; Holtain), and weight using a body composition analyser (Tanita)^22^. BMI was calculated as weight in kilograms divided by height in meters squared. At ages 7 to 17 years, obesity was defined as BMI at or above the 95th percentile according to International Obesity Task Force (IOTF) reference data^23^. At age 24 years, obesity was defined as BMI ≥30 kg/m².

Waist circumference was measured at the narrowest point between the iliac crest and the lowest rib^22^. Waist-to-height ratio was calculated as waist circumference divided by height (both in centimeters), with obesity defined as ≥0.5, according to National Institute for Health and Care Excellence guideline^24^.

Fat mass was assessed using dual-energy X-ray absorptiometry (DXA) with Lunar Prodigy narrow fan beam densitometer^22^. Body fat percentage was derived as fat mass divided by total mass x100. Because established cutoffs are unavailable, obesity was defined as the sex- and age-specific 95th percentile, based on published reference values derived using bioelectrical impedance analysis, which showed high correlation with DXA measurements^25^, also used in prior ALSPAC analyses^26^.

Fat mass index was calculated as DXA fat mass (kg) divided by height squared (m²). Without consensus thresholds, obesity was defined as values above the 80th percentile, consistent with prior ALSPAC studies^27,28^.

### Study covariates

Child characteristics included sex (male/female), ethnicity (White/non-White), and birthweight, grouped as low (<2,500 g), normal (2,500–3,999 g), and high (≥4,000 g)^22^. Socioeconomic status was measured using the Index of Multiple Deprivation (IMD), a 7-domain composite area-based measure of deprivation, and analysed in quintiles (1=least deprived to 5=most deprived)^29^. Baseline physical activity was assessed using a seven-day ActiGraph AM7164 accelerometer at ages 11, 13, or 15 years, with moderate-to-vigorous physical activity (MVPA) dichotomised as ≥60 or <60 minutes/day^22^. Maternal variables included marital status (married/single), highest educational attainment (Certificate of Secondary Education or none, vocational, O level, A level, or degree or above), and pre-pregnancy BMI, calculated from self-reported height and weight and categorised as underweight (<18.5 kg/m²), normal (18.5–24.9), overweight (25.0–29.9), and obese (≥30.0)^14^. Mother’s social class was excluded because of correlation with maternal education (Spearman’s ρ=0.3).

### Statistical analysis

Participants without obesity at baseline were followed from the first available dietary assessment at ages 7, 10 or 13 until the first recorded obesity outcome according to each of the four outcome measures or the last clinical assessment, whichever occurred first. Sample sizes varied across analyses depending on outcome-specific data availability (**Figure 1**).

Baseline participant characteristics are presented as frequencies and means with standard deviations (SDs) across UPF consumption quartiles. Group differences were assessed using the χ² test for categorical variables and analysis of variance for continuous variables.

Missing covariate data (range, 0.1%–22.1%) were handled using multiple imputation by chained equations, generating 20 imputed datasets. The imputation model included all analytical covariates, anthropometric measures at all available ages, all primary baseline dietary exposures (both %g/day and %kcal/day), and maternal social class as auxiliary variables; results were combined using Rubin’s rules.

Kaplan-Meier estimates of obesity-free survival were used to derive cumulative incidence curves (1-survival probability) for each obesity outcome across quartiles of UPF, HFSS-UK, HFSS-PAHO and HFSS-UK2018 consumption. Differences between quartiles were tested using the log-rank test. Cox proportional hazards regression models estimated hazard ratios (HRs) with 95% confidence intervals across exposure quartiles, using the lowest quartile as reference and age as timescale. Two models were fitted: Model 1, unadjusted; Model 2, adjusted for sex, ethnicity, birth weight, IMD, physical activity, maternal pre-pregnancy BMI, maternal marital status, and maternal educational level. P for trend was assessed by modelling quartiles as continuous variables. The proportional hazards assumption was assessed using scaled Schoenfeld residuals, and visual inspection of residual plots against survival time. Covariates violating the assumption were included as stratification variables, after which the assumption was satisfied. Where statistical tests suggested minor violation but graphical inspection indicated deviation only at the end of follow-up, where few participants remained at risk, the assumption was considered adequately met, as estimates in this region may be unstable.

Additional analyses applied HFSS-UK and HFSS-UK2018 models to all food groups without exemptions. These analyses were restricted to the main analyses. Sensitivity analyses included complete-case analyses estimating HRs and 95% CIs for obesity outcomes across levels of baseline UPF and HFSS consumption. Cox models for UPF exposure were additionally adjusted for total energy intake (kcal/day) and for saturated fat, total sugar, sodium, and fibre intakes (all g/day).

All analyses were conducted in R version 4.2.2. Statistical significance was defined as a two-sided P<0.05.

## Results

The analytical sample included 7,814 children (50.3% girls; 89.5% White). **Table 1** presents baseline characteristics by UPF quartile (g %/day). Sex, ethnicity, and birth weight distributions were similar across UPF quartiles. Compared with the highest UPF quartile, children in the lowest quartile had higher proportions achieving ≥60 min/day MVPA, having mothers with degree-level education, living in the least deprived neighbourhood, and lower proportions with maternal pre-pregnancy overweight or obesity and single-mother households. Median follow-up was 10.5 years and was shorter among children with higher UPF consumption. During follow-up, 1,262, 1,902, 808, and 924 incident cases of BMI-, waist-to-height ratio-, body fat percentage-, and fat mass index-defined obesity were identified, respectively (median follow-up 10.0, 7.8, 8.0, and 7.9 years).

**Table 1:**
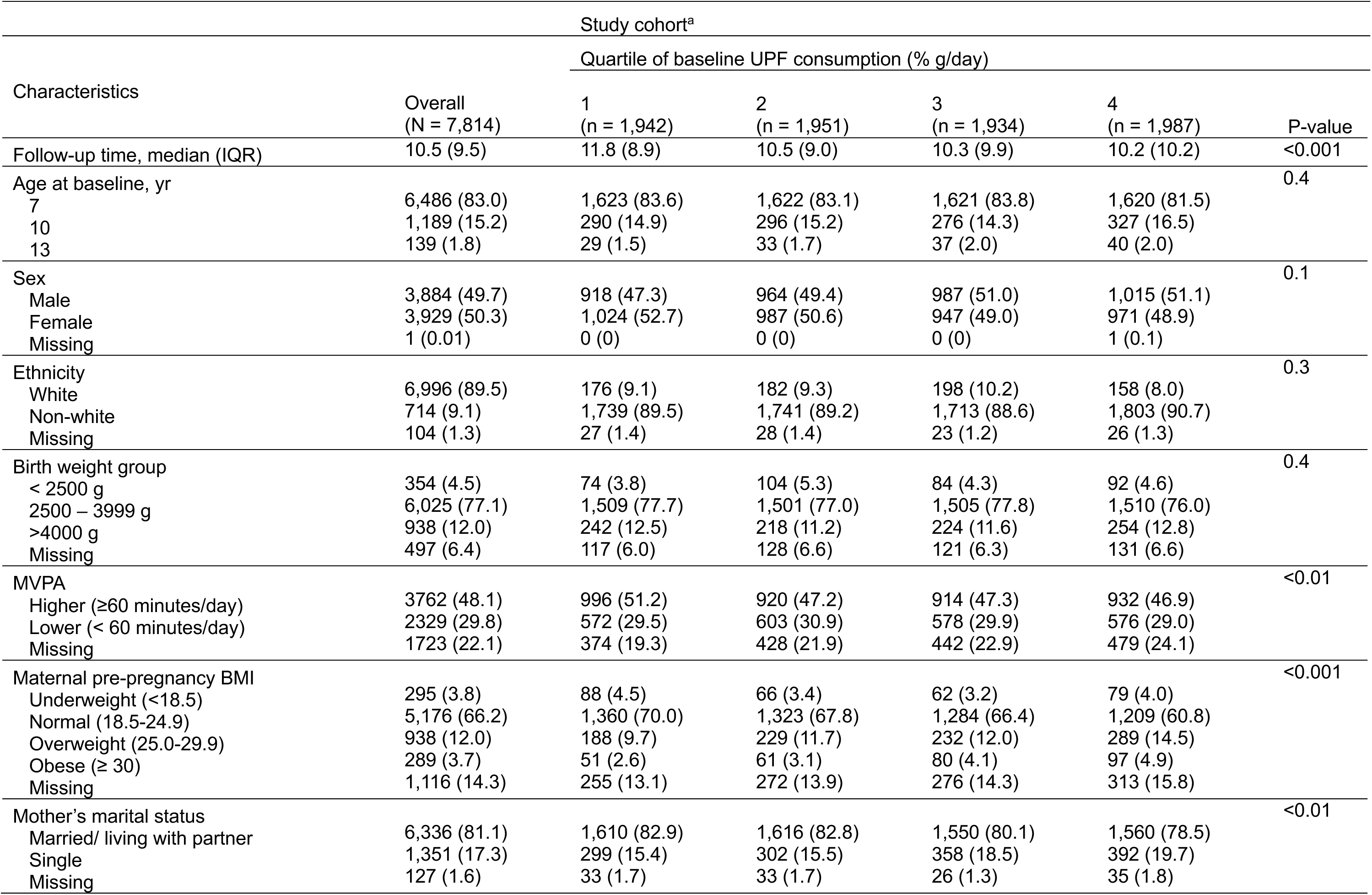
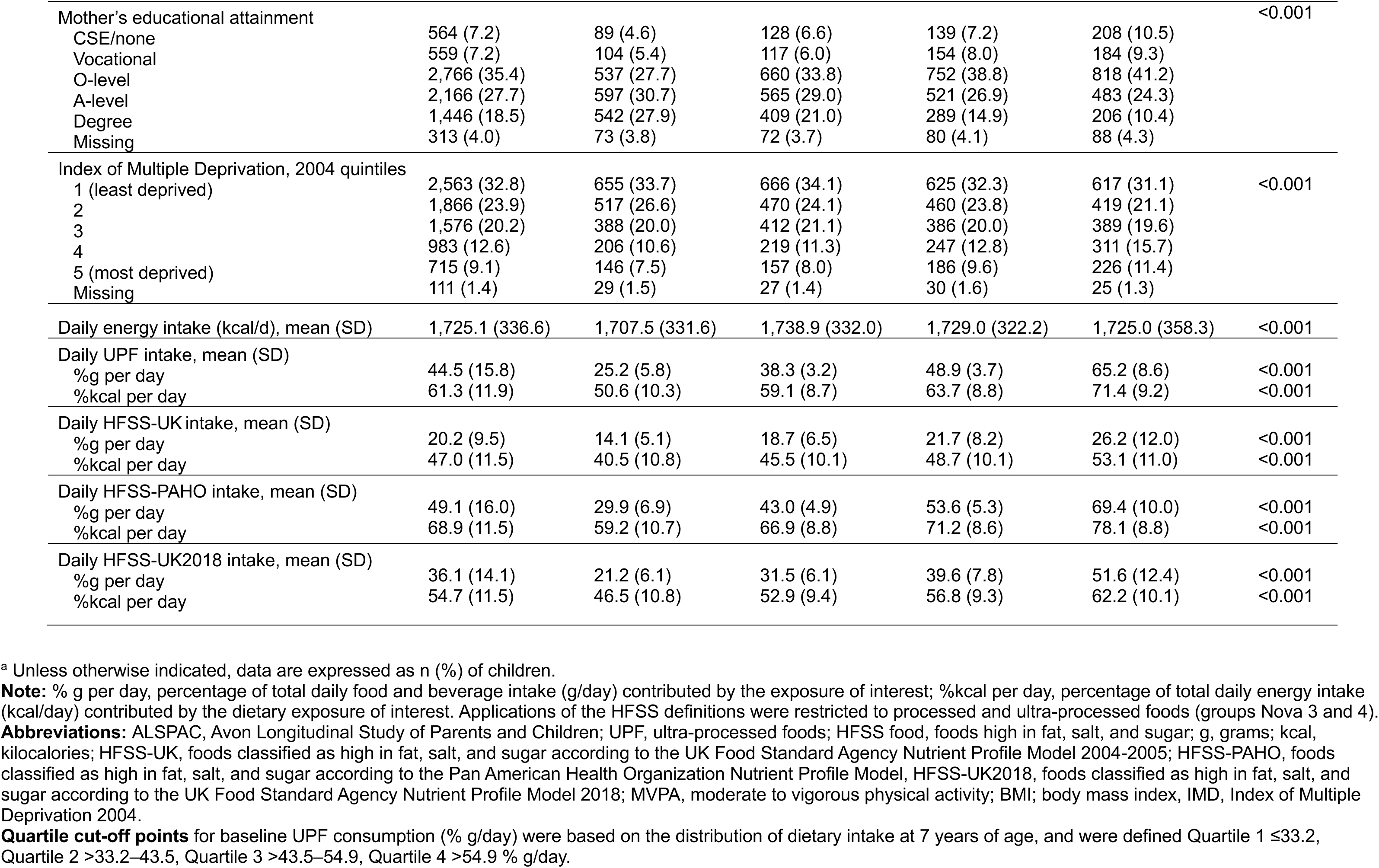
Participant characteristics at baseline by quartile of ultra-processed food consumption among children in the Avon Longitudinal Study of Parents and Children (ALSPAC) cohort study, 1998-2017, England. **Note:** % g per day, percentage of total daily food and beverage intake (g/day) contributed by the exposure of interest; %kcal per day, percentage of total daily energy intake (kcal/day) contributed by the dietary exposure of interest. Applications of the HFSS definitions were restricted to processed and ultra-processed foods (groups Nova 3 and 4). **Abbreviations:** ALSPAC, Avon Longitudinal Study of Parents and Children; UPF, ultra-processed foods; HFSS food, foods high in fat, salt, and sugar; g, grams; kcal, kilocalories; HFSS-UK, foods classified as high in fat, salt, and sugar according to the UK Food Standard Agency Nutrient Profile Model 2004-2005; HFSS-PAHO, foods classified as high in fat, salt, and sugar according to the Pan American Health Organization Nutrient Profile Model, HFSS-UK2018, foods classified as high in fat, salt, and sugar according to the UK Food Standard Agency Nutrient Profile Model 2018; MVPA, moderate to vigorous physical activity; BMI; body mass index, IMD, Index of Multiple Deprivation 2004. **Quartile cut-off points** for baseline UPF consumption (% g/day) were based on the distribution of dietary intake at 7 years of age, and were defined Quartile 1 ≤33.2, Quartile 2 >33.2–43.5, Quartile 3 >43.5–54.9, Quartile 4 >54.9 % g/day.

|  |  | Study cohort<sup>a</sup> |  |  |  |  |
| Characteristics |  | Quartile of baseline UPF consumption (% g/day) |  |  |  |  |
|  | Overall<br>(N = 7,814) | 1<br>(n = 1,942) | 2<br>(n = 1,951) | 3<br>(n = 1,934) | 4<br>(n = 1,987) | P-value |
|---|---|---|---|---|---|---|
| Follow-up time, median (IQR) | 10.5 (9.5) | 11.8 (8.9) | 10.5 (9.0) | 10.3 (9.9) | 10.2 (10.2) | <0.001 |
| Age at baseline, yr |  |  |  |  |  | 0.4 |
| 7 | 6,486 (83.0) | 1,623 (83.6) | 1,622 (83.1) | 1,621 (83.8) | 1,620 (81.5) |  |
| 10 | 1,189 (15.2) | 290 (14.9) | 296 (15.2) | 276 (14.3) | 327 (16.5) |  |
| 13 | 139 (1.8) | 29 (1.5) | 33 (1.7) | 37 (2.0) | 40 (2.0) |  |
| Sex |  |  |  |  |  | 0.1 |
| Male | 3,884 (49.7) | 918 (47.3) | 964 (49.4) | 987 (51.0) | 1,015 (51.1) |  |
| Female | 3,929 (50.3) | 1,024 (52.7) | 987 (50.6) | 947 (49.0) | 971 (48.9) |  |
| Missing | 1 (0.01) | 0 (0) | 0 (0) | 0 (0) | 1 (0.1) |  |
| Ethnicity |  |  |  |  |  | 0.3 |
| White | 6,996 (89.5) | 176 (9.1) | 182 (9.3) | 198 (10.2) | 158 (8.0) |  |
| Non-white | 714 (9.1) | 1,739 (89.5) | 1,741 (89.2) | 1,713 (88.6) | 1,803 (90.7) |  |
| Missing | 104 (1.3) | 27 (1.4) | 28 (1.4) | 23 (1.2) | 26 (1.3) |  |
| Birth weight group |  |  |  |  |  | 0.4 |
| < 2500 g | 354 (4.5) | 74 (3.8) | 104 (5.3) | 84 (4.3) | 92 (4.6) |  |
| 2500 – 3999 g | 6,025 (77.1) | 1,509 (77.7) | 1,501 (77.0) | 1,505 (77.8) | 1,510 (76.0) |  |
| >4000 g | 938 (12.0) | 242 (12.5) | 218 (11.2) | 224 (11.6) | 254 (12.8) |  |
| Missing | 497 (6.4) | 117 (6.0) | 128 (6.6) | 121 (6.3) | 131 (6.6) |  |
| MVPA |  |  |  |  |  | <0.01 |
| Higher (≥60 minutes/day) | 3762 (48.1) | 996 (51.2) | 920 (47.2) | 914 (47.3) | 932 (46.9) |  |
| Lower (< 60 minutes/day) | 2329 (29.8) | 572 (29.5) | 603 (30.9) | 578 (29.9) | 576 (29.0) |  |
| Missing | 1723 (22.1) | 374 (19.3) | 428 (21.9) | 442 (22.9) | 479 (24.1) |  |
| Maternal pre-pregnancy BMI |  |  |  |  |  | <0.001 |
| Underweight (<18.5) | 295 (3.8) | 88 (4.5) | 66 (3.4) | 62 (3.2) | 79 (4.0) |  |
| Normal (18.5-24.9) | 5,176 (66.2) | 1,360 (70.0) | 1,323 (67.8) | 1,284 (66.4) | 1,209 (60.8) |  |
| Overweight (25.0-29.9) | 938 (12.0) | 188 (9.7) | 229 (11.7) | 232 (12.0) | 289 (14.5) |  |
| Obese (≥ 30) | 289 (3.7) | 51 (2.6) | 61 (3.1) | 80 (4.1) | 97 (4.9) |  |
| Missing | 1,116 (14.3) | 255 (13.1) | 272 (13.9) | 276 (14.3) | 313 (15.8) |  |
| Mother’s marital status |  |  |  |  |  | <0.01 |
| Married/ living with partner | 6,336 (81.1) | 1,610 (82.9) | 1,616 (82.8) | 1,550 (80.1) | 1,560 (78.5) |  |
| Single | 1,351 (17.3) | 299 (15.4) | 302 (15.5) | 358 (18.5) | 392 (19.7) |  |
| Missing | 127 (1.6) | 33 (1.7) | 33 (1.7) | 26 (1.3) | 35 (1.8) |  |
| Mother’s educational attainment |  |  |  |  |  | <0.001 |
| CSE/none | 564 (7.2) | 89 (4.6) | 128 (6.6) | 139 (7.2) | 208 (10.5) |  |
| Vocational | 559 (7.2) | 104 (5.4) | 117 (6.0) | 154 (8.0) | 184 (9.3) |  |
| O-level | 2,766 (35.4) | 537 (27.7) | 660 (33.8) | 752 (38.8) | 818 (41.2) |  |
| A-level | 2,166 (27.7) | 597 (30.7) | 565 (29.0) | 521 (26.9) | 483 (24.3) |  |
| Degree | 1,446 (18.5) | 542 (27.9) | 409 (21.0) | 289 (14.9) | 206 (10.4) |  |
| Missing | 313 (4.0) | 73 (3.8) | 72 (3.7) | 80 (4.1) | 88 (4.3) |  |
| Index of Multiple Deprivation, 2004 quintiles |  |  |  |  |  |  |
| 1 (least deprived) | 2,563 (32.8) | 655 (33.7) | 666 (34.1) | 625 (32.3) | 617 (31.1) | <0.001 |
| 2 | 1,866 (23.9) | 517 (26.6) | 470 (24.1) | 460 (23.8) | 419 (21.1) |  |
| 3 | 1,576 (20.2) | 388 (20.0) | 412 (21.1) | 386 (20.0) | 389 (19.6) |  |
| 4 | 983 (12.6) | 206 (10.6) | 219 (11.3) | 247 (12.8) | 311 (15.7) |  |
| 5 (most deprived) | 715 (9.1) | 146 (7.5) | 157 (8.0) | 186 (9.6) | 226 (11.4) |  |
| Missing | 111 (1.4) | 29 (1.5) | 27 (1.4) | 30 (1.6) | 25 (1.3) |  |
| Daily energy intake (kcal/d), mean (SD) | 1,725.1 (336.6) | 1,707.5 (331.6) | 1,738.9 (332.0) | 1,729.0 (322.2) | 1,725.0 (358.3) | <0.001 |
| Daily UPF intake, mean (SD) |  |  |  |  |  |  |
| %g per day | 44.5 (15.8) | 25.2 (5.8) | 38.3 (3.2) | 48.9 (3.7) | 65.2 (8.6) | <0.001 |
| %kcal per day | 61.3 (11.9) | 50.6 (10.3) | 59.1 (8.7) | 63.7 (8.8) | 71.4 (9.2) | <0.001 |
| Daily HFSS-UK intake, mean (SD) |  |  |  |  |  |  |
| %g per day | 20.2 (9.5) | 14.1 (5.1) | 18.7 (6.5) | 21.7 (8.2) | 26.2 (12.0) | <0.001 |
| %kcal per day | 47.0 (11.5) | 40.5 (10.8) | 45.5 (10.1) | 48.7 (10.1) | 53.1 (11.0) | <0.001 |
| Daily HFSS-PAHO intake, mean (SD) |  |  |  |  |  |  |
| %g per day | 49.1 (16.0) | 29.9 (6.9) | 43.0 (4.9) | 53.6 (5.3) | 69.4 (10.0) | <0.001 |
| %kcal per day | 68.9 (11.5) | 59.2 (10.7) | 66.9 (8.8) | 71.2 (8.6) | 78.1 (8.8) | <0.001 |
| Daily HFSS-UK2018 intake, mean (SD) |  |  |  |  |  |  |
| %g per day | 36.1 (14.1) | 21.2 (6.1) | 31.5 (6.1) | 39.6 (7.8) | 51.6 (12.4) | <0.001 |
| %kcal per day | 54.7 (11.5) | 46.5 (10.8) | 52.9 (9.4) | 56.8 (9.3) | 62.2 (10.1) | <0.001 |

<sup>a</sup> Unless otherwise indicated, data are expressed as n (%) of children.

Overall, mean daily UPF intake was 44.5% (SD 15.8) of total food intake by weight (%g/day), contributing 61.3% (SD 11.9) of daily energy intake. Mean daily intake of HFSS foods varied substantially by NPM, with HFSS-UK, HFSS-PAHO and HFSS-UK2018 accounting for 20.2%, 49.1% and 36.1% of total food intake by weight, respectively. Energy contributions were 47.0%, 68.9%, and 54.7%, respectively. Across HFSS definitions, HFSS consumption increased across UPF quartiles for both %g/day and %kcal/day (**Table 1**).

Among Nova 3 and 4 foods, overlap was greatest between UPF and HFSS-PAHO (**Supplementary Figures 1-3**). Using the original HFSS-UK model,18.5% of intake by weight (41.5% by energy) comprised foods classified as UPF, HFSS-UK and HFSS-PAHO. A further 26.0% by weight (19.7% by energy) comprised foods classified as UPF and HFSS-PAHO but not HFSS-UK. Additional overlap between UPF and HFSS-UK intake was minimal (0.2% by weight; 0.4% by energy). When HFSS-UK2018 was used, three-way overlap increased to 34.3% by weight (49.6% by energy), while proportions additionally classified as UPF and HFSS-PAHO but not HFSS-UK2018 decreased to 10.2% by weight (11.6% by energy).

Cumulative incidence curves for BMI- and fat mass index-defined obesity are presented in **Figures 2 and 3**, with corresponding curves for waist-to-height ratio- and body fat percentage-defined obesity provided in **Supplementary Figures 4 and 5**. Log-rank tests indicated that higher UPF, HFSS-PAHO and HFSS-UK2018 consumption showed greater cumulative incidence across all four outcomes. HFSS-UK showed weaker associations, with significant differences limited to body fat percentage-defined obesity.

**Figure 2:**
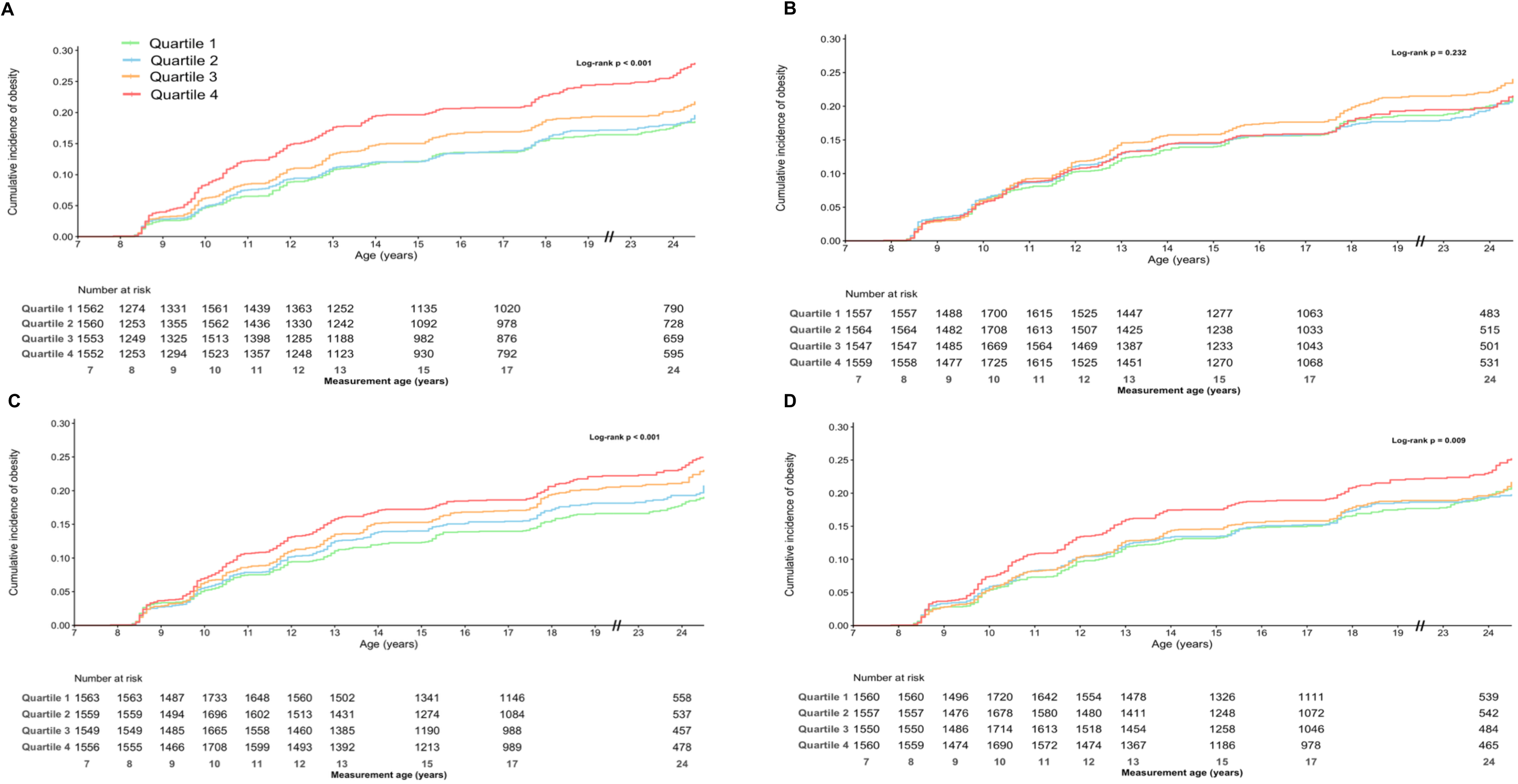
Kaplan-Meier estimates of cumulative incidence of BMI-defined obesity according to quartiles of baseline dietary exposure (% g/day) A. Ultra-processed food consumption (quartiles); B. HFSS-UK consumption (quartiles); C. HFSS-PAHO consumption (quartiles); D. HFSS-UK 2018 consumption (quartiles). // indicates an axis break. Ages 20–22 years were omitted from the x-axis due to a few incident obesity events during this period. Curves represent 1 – Kaplan–Meier estimates of obesity-free survival (cumulative incidence of BMI-defined obesity). P values were calculated using the log-rank test. Curves are plotted against participants’ actual age at clinical assessment. Numbers at risk represent participants with a valid obesity assessment at each scheduled clinic visit who had not yet developed obesity, actual age at assessment may differ slightly from the scheduled visit age shown on the x-axis. **Abbreviations:** UPF, ultra-processed foods; HFSS food, foods high in fat, salt, and sugar; g, grams; % g/day, percentage of total daily food and beverage intake (g/day) contributed by the exposure of interest; HFSS-UK, foods classified as high in fat, salt, and sugar according to the UK Food Standards Agency Nutrient Profile Model 2004-2005; HFSS-PAHO, foods classified as high in fat, salt, and sugar according to the Pan American Health Organization Nutrient Profile Model; HFSS-UK2018, foods classified as high in fat, salt, and sugar according to the UK Food Standards Agency Nutrient Profile Model 2018.

**Figure 3:**
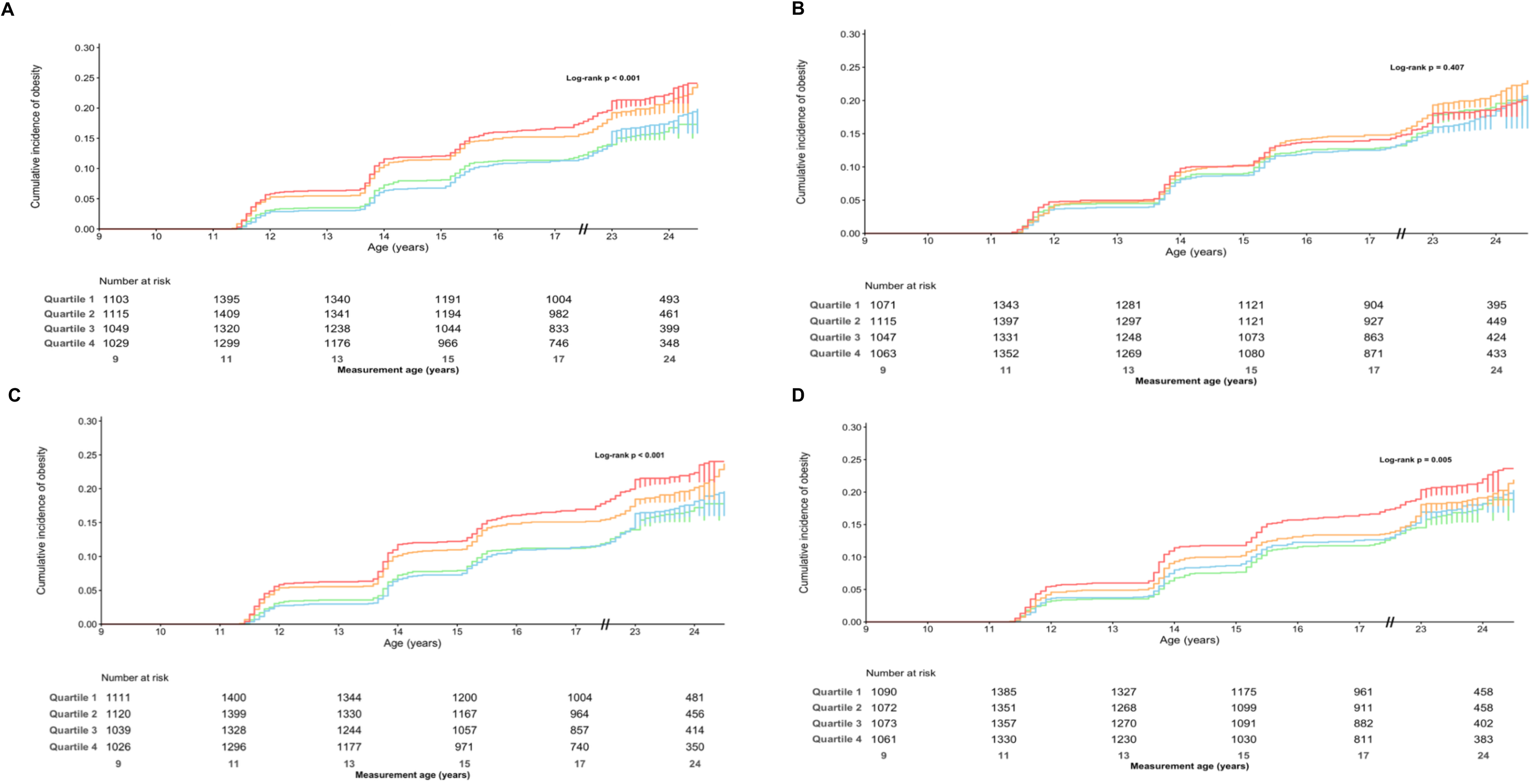
Kaplan-Meier estimates of cumulative incidence of fat mass index-defined obesity according to quartiles of baseline dietary exposure (% g/day) **Note:** // indicates an axis break. Ages 20–22 years were omitted from the x-axis due to a few incident obesity events during this period. Curves represent 1 – Kaplan–Meier estimates of obesity-free survival (cumulative incidence of BMI-defined obesity). P values were calculated using the log-rank test. Curves are plotted against participants’ actual age at clinical assessment. Numbers at risk represent participants with a valid obesity assessment at each scheduled clinic visit who had not yet developed obesity, actual age at assessment may differ slightly from the scheduled visit age shown on the x-axis. **Abbreviations:** UPF, ultra-processed foods; HFSS food, foods high in fat, salt, and sugar; g, grams; % g/day, percentage of total daily food and beverage intake (g/day) contributed by the exposure of interest; HFSS-UK, foods classified as high in fat, salt, and sugar according to the UK Food Standards Agency Nutrient Profile Model 2004-2005; HFSS-PAHO, foods classified as high in fat, salt, and sugar according to the Pan American Health Organization Nutrient Profile Model; HFSS-UK2018, foods classified as high in fat, salt, and sugar according to the UK Food Standards Agency Nutrient Profile Model 2018.

Cox regression analyses showed that higher UPF consumption was consistently associated with a higher hazard of obesity across all outcomes, both when modelled continuously (7-10% higher hazard per 10% increase in consumption) and across quartiles, with positive trends across quartiles in fully adjusted models (**Table 2**). Compared with the lowest quartile, the highest UPF quartile was associated with higher hazard of BMI-defined obesity (HR 1.4, 95% CI 1.2-1.6 for % g/day), waist-to-height ratio-defined obesity (1.3; 1.1-1.5), body fat percentage-defined obesity (1.4; 1.2-1.7), and fat mass index-defined obesity (1.4; 1.1-1.7).

**Table 2:**
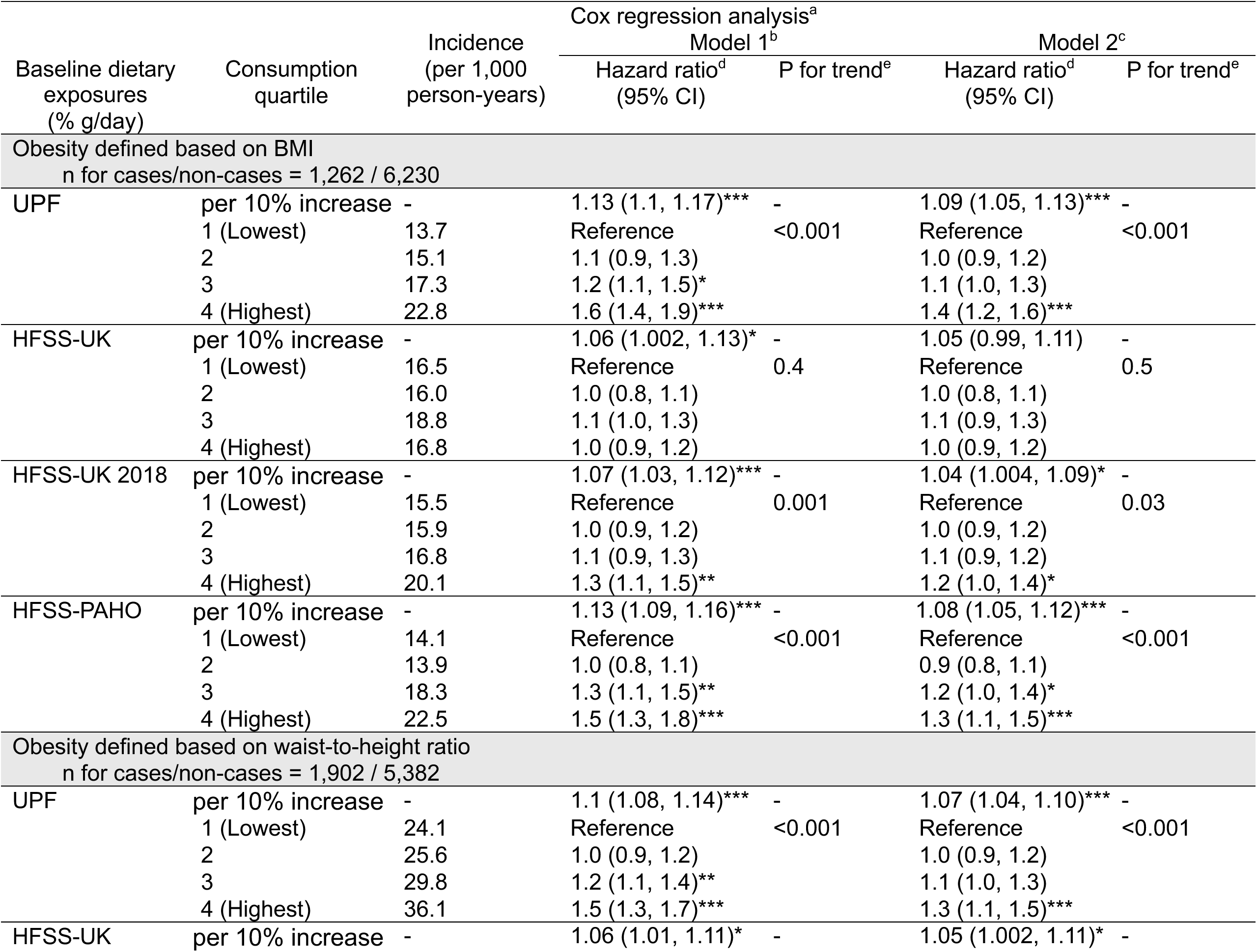
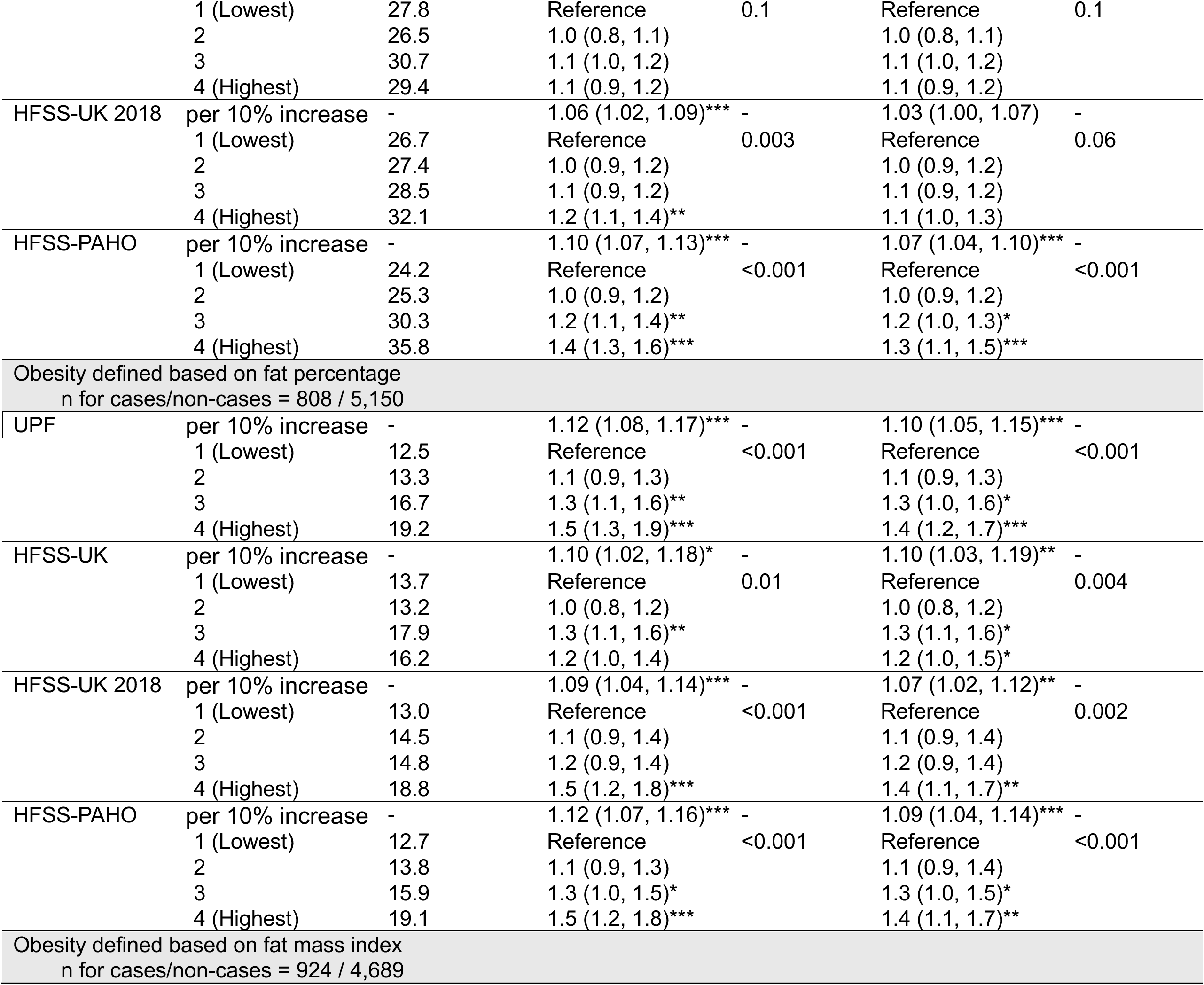
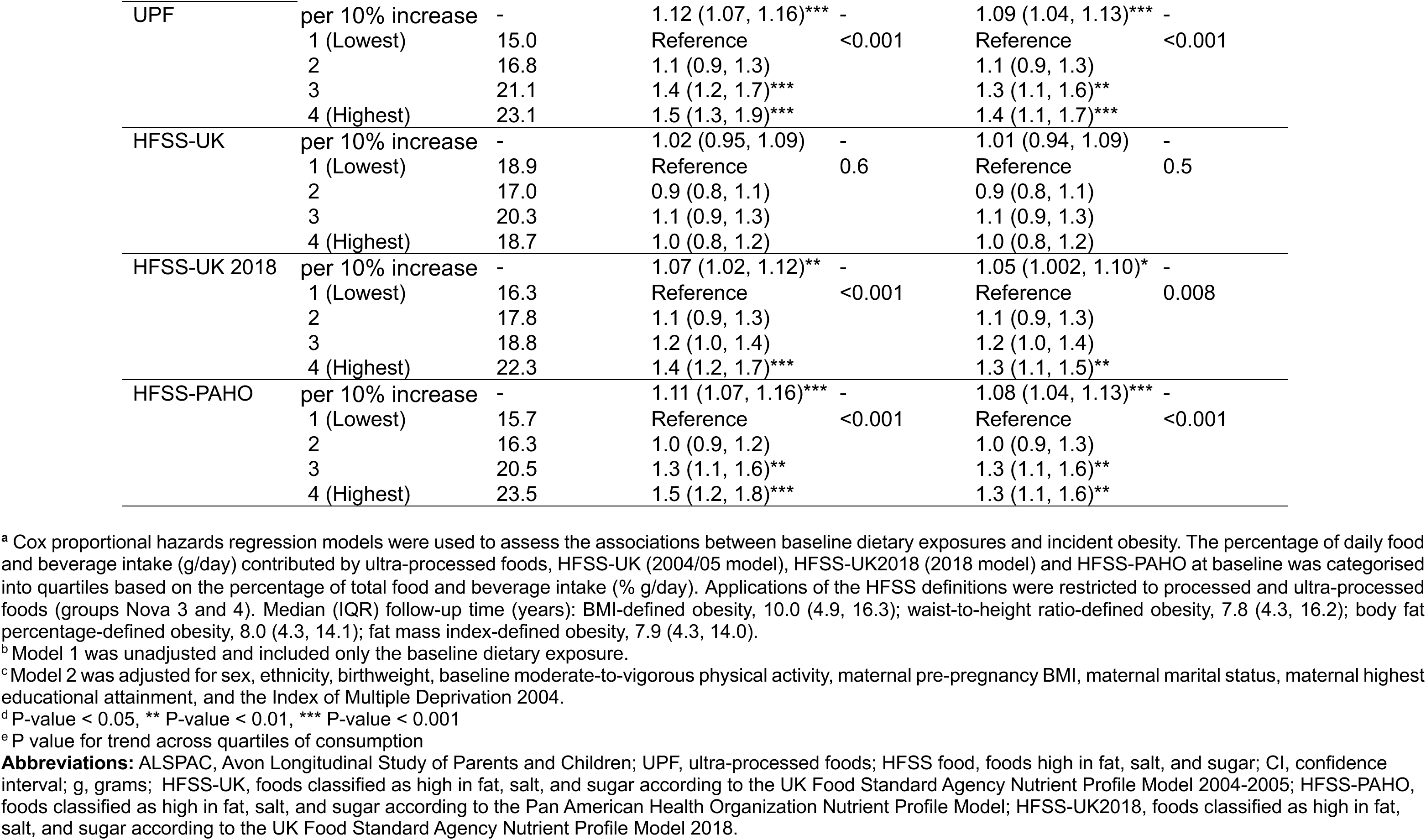
Multivariable Cox regression analysis of the associations between baseline dietary measures (% g/day) and incident obesity among children in the ALSPAC cohort. **Abbreviations:** ALSPAC, Avon Longitudinal Study of Parents and Children; UPF, ultra-processed foods; HFSS food, foods high in fat, salt, and sugar; CI, confidence interval; g, grams; HFSS-UK, foods classified as high in fat, salt, and sugar according to the UK Food Standard Agency Nutrient Profile Model 2004-2005; HFSS-PAHO, foods classified as high in fat, salt, and sugar according to the Pan American Health Organization Nutrient Profile Model; HFSS-UK2018, foods classified as high in fat, salt, and sugar according to the UK Food Standard Agency Nutrient Profile Model 2018.

| Baseline dietary exposures (% g/day) | Consumption quartile | Incidence (per 1,000 person-years) | Cox regression analysis<sup>a</sup> |  |  |  |
|  |  |  | Model 1<sup>b</sup> |  | Model 2<sup>c</sup> |  |
|  |  |  | Hazard ratio<sup>d</sup> (95% CI) | P for trend<sup>e</sup> | Hazard ratio<sup>d</sup> (95% CI) | P for trend<sup>e</sup> |
|---|---|---|---|---|---|---|
| Obesity defined based on BMI<br>n for cases/non-cases = 1,262 / 6,230 |  |  |  |  |  |  |
| UPF | per 10% increase | - | 1.13 (1.1, 1.17)*** | - | 1.09 (1.05, 1.13)*** | - |
|  | 1 (Lowest) | 13.7 | Reference | <0.001 | Reference | <0.001 |
|  | 2 | 15.1 | 1.1 (0.9, 1.3) |  | 1.0 (0.9, 1.2) |  |
|  | 3 | 17.3 | 1.2 (1.1, 1.5)* |  | 1.1 (1.0, 1.3) |  |
|  | 4 (Highest) | 22.8 | 1.6 (1.4, 1.9)*** |  | 1.4 (1.2, 1.6)*** |  |
| HFSS-UK | per 10% increase | - | 1.06 (1.002, 1.13)* | - | 1.05 (0.99, 1.11) | - |
|  | 1 (Lowest) | 16.5 | Reference | 0.4 | Reference | 0.5 |
|  | 2 | 16.0 | 1.0 (0.8, 1.1) |  | 1.0 (0.8, 1.1) |  |
|  | 3 | 18.8 | 1.1 (1.0, 1.3) |  | 1.1 (0.9, 1.3) |  |
|  | 4 (Highest) | 16.8 | 1.0 (0.9, 1.2) |  | 1.0 (0.9, 1.2) |  |
| HFSS-UK 2018 | per 10% increase | - | 1.07 (1.03, 1.12)*** | - | 1.04 (1.004, 1.09)* | - |
|  | 1 (Lowest) | 15.5 | Reference | 0.001 | Reference | 0.03 |
|  | 2 | 15.9 | 1.0 (0.9, 1.2) |  | 1.0 (0.9, 1.2) |  |
|  | 3 | 16.8 | 1.1 (0.9, 1.3) |  | 1.1 (0.9, 1.2) |  |
|  | 4 (Highest) | 20.1 | 1.3 (1.1, 1.5)** |  | 1.2 (1.0, 1.4)* |  |
| HFSS-PAHO | per 10% increase | - | 1.13 (1.09, 1.16)*** | - | 1.08 (1.05, 1.12)*** | - |
|  | 1 (Lowest) | 14.1 | Reference | <0.001 | Reference | <0.001 |
|  | 2 | 13.9 | 1.0 (0.8, 1.1) |  | 0.9 (0.8, 1.1) |  |
|  | 3 | 18.3 | 1.3 (1.1, 1.5)** |  | 1.2 (1.0, 1.4)* |  |
|  | 4 (Highest) | 22.5 | 1.5 (1.3, 1.8)*** |  | 1.3 (1.1, 1.5)*** |  |
| Obesity defined based on waist-to-height ratio<br>n for cases/non-cases = 1,902 / 5,382 |  |  |  |  |  |  |
| UPF | per 10% increase | - | 1.1 (1.08, 1.14)*** | - | 1.07 (1.04, 1.10)*** | - |
|  | 1 (Lowest) | 24.1 | Reference | <0.001 | Reference | <0.001 |
|  | 2 | 25.6 | 1.0 (0.9, 1.2) |  | 1.0 (0.9, 1.2) |  |
|  | 3 | 29.8 | 1.2 (1.1, 1.4)** |  | 1.1 (1.0, 1.3) |  |
|  | 4 (Highest) | 36.1 | 1.5 (1.3, 1.7)*** |  | 1.3 (1.1, 1.5)*** |  |
| HFSS-UK | per 10% increase | - | 1.06 (1.01, 1.11)* | - | 1.05 (1.002, 1.11)* | - |
|  | 1 (Lowest) | 27.8 | Reference | 0.1 | Reference | 0.1 |
|  | 2 | 26.5 | 1.0 (0.8, 1.1) |  | 1.0 (0.8, 1.1) |  |
|  | 3 | 30.7 | 1.1 (1.0, 1.2) |  | 1.1 (1.0, 1.2) |  |
|  | 4 (Highest) | 29.4 | 1.1 (0.9, 1.2) |  | 1.1 (0.9, 1.2) |  |
| HFSS-UK 2018 | per 10% increase | - | 1.06 (1.02, 1.09)*** | - | 1.03 (1.00, 1.07) | - |
|  | 1 (Lowest) | 26.7 | Reference | 0.003 | Reference | 0.06 |
|  | 2 | 27.4 | 1.0 (0.9, 1.2) |  | 1.0 (0.9, 1.2) |  |
|  | 3 | 28.5 | 1.1 (0.9, 1.2) |  | 1.1 (0.9, 1.2) |  |
|  | 4 (Highest) | 32.1 | 1.2 (1.1, 1.4)** |  | 1.1 (1.0, 1.3) |  |
| HFSS-PAHO | per 10% increase | - | 1.10 (1.07, 1.13)*** | - | 1.07 (1.04, 1.10)*** | - |
|  | 1 (Lowest) | 24.2 | Reference | <0.001 | Reference | <0.001 |
|  | 2 | 25.3 | 1.0 (0.9, 1.2) |  | 1.0 (0.9, 1.2) |  |
|  | 3 | 30.3 | 1.2 (1.1, 1.4)** |  | 1.2 (1.0, 1.3)* |  |
|  | 4 (Highest) | 35.8 | 1.4 (1.3, 1.6)*** |  | 1.3 (1.1, 1.5)*** |  |
| Obesity defined based on fat percentage<br>n for cases/non-cases = 808 / 5,150 |  |  |  |  |  |  |
| UPF | per 10% increase | - | 1.12 (1.08, 1.17)*** | - | 1.10 (1.05, 1.15)*** | - |
|  | 1 (Lowest) | 12.5 | Reference | <0.001 | Reference | <0.001 |
|  | 2 | 13.3 | 1.1 (0.9, 1.3) |  | 1.1 (0.9, 1.3) |  |
|  | 3 | 16.7 | 1.3 (1.1, 1.6)** |  | 1.3 (1.0, 1.6)* |  |
|  | 4 (Highest) | 19.2 | 1.5 (1.3, 1.9)*** |  | 1.4 (1.2, 1.7)*** |  |
| HFSS-UK | per 10% increase | - | 1.10 (1.02, 1.18)* | - | 1.10 (1.03, 1.19)** | - |
|  | 1 (Lowest) | 13.7 | Reference | 0.01 | Reference | 0.004 |
|  | 2 | 13.2 | 1.0 (0.8, 1.2) |  | 1.0 (0.8, 1.2) |  |
|  | 3 | 17.9 | 1.3 (1.1, 1.6)** |  | 1.3 (1.1, 1.6)* |  |
|  | 4 (Highest) | 16.2 | 1.2 (1.0, 1.4) |  | 1.2 (1.0, 1.5)* |  |
| HFSS-UK 2018 | per 10% increase | - | 1.09 (1.04, 1.14)*** | - | 1.07 (1.02, 1.12)** | - |
|  | 1 (Lowest) | 13.0 | Reference | <0.001 | Reference | 0.002 |
|  | 2 | 14.5 | 1.1 (0.9, 1.4) |  | 1.1 (0.9, 1.4) |  |
|  | 3 | 14.8 | 1.2 (0.9, 1.4) |  | 1.2 (0.9, 1.4) |  |
|  | 4 (Highest) | 18.8 | 1.5 (1.2, 1.8)*** |  | 1.4 (1.1, 1.7)** |  |
| HFSS-PAHO | per 10% increase | - | 1.12 (1.07, 1.16)*** | - | 1.09 (1.04, 1.14)*** | - |
|  | 1 (Lowest) | 12.7 | Reference | <0.001 | Reference | <0.001 |
|  | 2 | 13.8 | 1.1 (0.9, 1.3) |  | 1.1 (0.9, 1.4) |  |
|  | 3 | 15.9 | 1.3 (1.0, 1.5)* |  | 1.3 (1.0, 1.5)* |  |
|  | 4 (Highest) | 19.1 | 1.5 (1.2, 1.8)*** |  | 1.4 (1.1, 1.7)** |  |
| Obesity defined based on fat mass index<br>n for cases/non-cases = 924 / 4,689 |  |  |  |  |  |  |
| UPF | per 10% increase | - | 1.12 (1.07, 1.16)*** | - | 1.09 (1.04, 1.13)*** | - |
|  | 1 (Lowest) | 15.0 | Reference | <0.001 | Reference | <0.001 |
|  | 2 | 16.8 | 1.1 (0.9, 1.3) |  | 1.1 (0.9, 1.3) |  |
|  | 3 | 21.1 | 1.4 (1.2, 1.7)*** |  | 1.3 (1.1, 1.6)** |  |
|  | 4 (Highest) | 23.1 | 1.5 (1.3, 1.9)*** |  | 1.4 (1.1, 1.7)*** |  |
| HFSS-UK | per 10% increase | - | 1.02 (0.95, 1.09) | - | 1.01 (0.94, 1.09) | - |
|  | 1 (Lowest) | 18.9 | Reference | 0.6 | Reference | 0.5 |
|  | 2 | 17.0 | 0.9 (0.8, 1.1) |  | 0.9 (0.8, 1.1) |  |
|  | 3 | 20.3 | 1.1 (0.9, 1.3) |  | 1.1 (0.9, 1.3) |  |
|  | 4 (Highest) | 18.7 | 1.0 (0.8, 1.2) |  | 1.0 (0.8, 1.2) |  |
| HFSS-UK 2018 | per 10% increase | - | 1.07 (1.02, 1.12)** | - | 1.05 (1.002, 1.10)* | - |
|  | 1 (Lowest) | 16.3 | Reference | <0.001 | Reference | 0.008 |
|  | 2 | 17.8 | 1.1 (0.9, 1.3) |  | 1.1 (0.9, 1.3) |  |
|  | 3 | 18.8 | 1.2 (1.0, 1.4) |  | 1.2 (1.0, 1.4) |  |
|  | 4 (Highest) | 22.3 | 1.4 (1.2, 1.7)*** |  | 1.3 (1.1, 1.5)** |  |
| HFSS-PAHO | per 10% increase | - | 1.11 (1.07, 1.16)*** | - | 1.08 (1.04, 1.13)*** | - |
|  | 1 (Lowest) | 15.7 | Reference | <0.001 | Reference | <0.001 |
|  | 2 | 16.3 | 1.0 (0.9, 1.2) |  | 1.0 (0.9, 1.3) |  |
|  | 3 | 20.5 | 1.3 (1.1, 1.6)** |  | 1.3 (1.1, 1.6)** |  |
|  | 4 (Highest) | 23.5 | 1.5 (1.2, 1.8)*** |  | 1.3 (1.1, 1.6)** |  |

<sup>**a**</sup> Cox proportional hazards regression models were used to assess the associations between baseline dietary exposures and incident obesity. The percentage of daily food and beverage intake (g/day) contributed by ultra-processed foods, HFSS-UK (2004/05 model), HFSS-UK2018 (2018 model) and HFSS-PAHO at baseline was categorised into quartiles based on the percentage of total food and beverage intake (% g/day). Applications of the HFSS definitions were restricted to processed and ultra-processed foods (groups Nova 3 and 4). Median (IQR) follow-up time (years): BMI-defined obesity, 10.0 (4.9, 16.3); waist-to-height ratio-defined obesity, 7.8 (4.3, 16.2); body fat percentage-defined obesity, 8.0 (4.3, 14.1); fat mass index-defined obesity, 7.9 (4.3, 14.0).
<sup>b</sup> Model 1 was unadjusted and included only the baseline dietary exposure.
<sup>c</sup> Model 2 was adjusted for sex, ethnicity, birthweight, baseline moderate-to-vigorous physical activity, maternal pre-pregnancy BMI, maternal marital status, maternal highest educational attainment, and the Index of Multiple Deprivation 2004.
<sup>d</sup> P-value < 0.05, \*\* P-value < 0.01, \*\*\* P-value < 0.001
<sup>e</sup> P value for trend across quartiles of consumption

HFSS-PAHO showed a similar pattern, with consumption modelled continuously associated with approximately 7-9% higher hazard per 10% increase in consumption and positive trends across quartiles for all four obesity outcomes. Compared with the lowest quartile, the highest quartile was associated with higher hazard of BMI-defined obesity (HR 1.3, 95% CI 1.1-1.5 for % g/day), waist-to-height ratio-defined obesity (1.3, 1.1-1.5), body fat percentage-defined obesity (1.4, 1.1-1.7), and fat mass index-defined obesity (HR 1.3; 1.1-1.6).

HFSS-UK associations with obesity risk were less consistent: consumption modelled continuously was associated with greater hazard of waist-to-height-percentage- and body fat percentage-defined obesity, but associations were not consistently observed across quartiles (**Table 2**).

HFSS-UK2018 consumption, expressed as % g/day, was associated with a 4-7% higher hazard for three of the four obesity outcomes (based on BMI, body fat percentage and fat mass index) per 10% increase in consumption (**Table 2)**.

Associations were generally similar when expressed as % kcal/day, particularly for UPF and HFSS-PAHO, but were less consistent for HFSS-UK and HFSS-UK2018, with statistically significant associations limited to fat percentage-defined obesity for both (**Supplementary Table 4**).

To assess whether associations with obesity differed when HFSS exposures were restricted to those also classified as UPF, we examined associations for UPF-HFSS intersections. Across all outcomes, associations were largely consistent with those observed for HFSS classifications alone (**Supplementary Tables 5 and 6)**. When HFSS-UK and HFSS-UK2018 classifications were extended to all Nova groups, associations were mostly null or reversed, including an inverse association between HFSS-UK and BMI (HR 0.94; 0.91, 0.99 for 10% g/day increase in consumption) (**Supplementary Tables 7 and 8)**.

Sensitivity analyses using complete-case data showed results broadly consistent with the main analyses with weaker associations when exposures were expressed as % kcal/day but consistent directions of effect (**Supplementary Tables 9 and 10**). Associations between UPF consumption and obesity outcomes remained after additional adjustment for total energy intake and individual nutrients (saturated fat, total sugar, sodium, and fibre) (**Supplementary Tables 11 and 12**).

## Discussion

In this large prospective ALSPAC cohort of children, associations between dietary exposures and incident childhood obesity varied by classification approach. UPF and HFSS-PAHO dietary patterns showed consistent associations across all four obesity outcomes. In contrast, associations for HFSS-UK were less consistent, whereas revised HFSS-UK2018 demonstrated associations across three of the four outcomes, indicating greater consistency than the original model (2004-05), which underpins current UK policy. Findings for dietary exposures classified as both UPF and HFSS greatly reflected those for the corresponding HFSS classifications. These findings highlight how food classification approaches influence identified dietary exposures and the evidence linking them to childhood obesity.

Baseline UPF consumption was comparable with previous estimates from UK children and adolescents, with UPFs contributing approximately 60-65% of total energy intake^30,31^. HFSS consumption varied substantially according to the NPM applied, ranging from 47.0% of total energy intake using the UK FSA 2004-05 model to 68.9% using the PAHO model. The HFSS-UK estimate was comparable to that reported in a UK study using the same NPM including both children and adults^32^. Comparable population-level estimates using PAHO and UK FSA 2018 models in children have not been reported.

Overlap between UPF and HFSS classification varies by NPM, consistent with evidence that food processing characteristics and nutritional quality represent related but distinct dimensions of dietary quality, with incomplete concordance between Nova and nutrient-based systems^33,34^. In Brazil, the PAHO model identified 97.1% of UPFs as exceeding at least one nutrient threshold, whereas the UK FSA NPM classified approximately 56% of UPFs and HFSS; 38.3% of weight from UPFs was classified as HFSS^11,35^. The greater overlap reflects the substantial contributions of UPFs to intakes of free sugars, saturated fat, and sodium, which may contribute to their identification by NPMs applying absolute thresholds^36,37^. The inclusion of non-nutritive sweeteners as a criterion in the PAHO model may further increase this overlap^7^. In contrast, the lower overlap with HFSS-UK likely reflects differences in model design, including the nutrient offsetting approach.

These findings highlight that food classification approaches are not interchangeable. Applying HFSS-UK and HFSS-UK2018 across all Nova groups attenuated associations, nullified or occasionally reversed associations, suggesting that extending HFSS classification beyond Nova groups 3 and 4 to groups 1 and 2 captures a substantially different dietary exposure, and obesity risk. The stronger associations observed for HFSS-UK2018 than HFSS-UK may reflect updates to model parameters, including replacement of total sugars with free sugars and revised nutrient thresholds^19^. These findings provide relevant evidence to inform consideration of the HFSS-UK2018 model for UK policy applications^38^.

Evidence evaluating whether nutrient profiling systems identify dietary exposures associated with obesity risk remains limited, despite their widespread policy use^2,9^. NPMs vary in the nutrients considered, threshold applied, and classification rules, resulting in variations in foods identified as nutritionally unfavourable^3^. A recent systematic review and meta-analysis identified 29 studies evaluating nine nutrient profiling systems, with varying results across systems and outcomes examined^9^. The UK NPM system was among those with intermediate validation evidence, supported by studies examining associations with diet quality, obesity markers, and other health indicators. However, much of this evidence is cross-sectional, and prospective evidence linking HFSS classifications with incident obesity remains limited, particularly in children^9^. In contrast, evidence linking UPF consumption with obesity and other adverse health outcomes is more extensive, although less established in children and adolescents^10^.

The present findings extend the limited evidence on UPF consumption and obesity risk in children and adolescents. A recent systematic review reported inconsistent associations across observational studies, with positive associations in only a subset of cohort and cross-sectional studies^39^. Previous prospective studies largely examined adiposity changes rather than incident obesity and had shorter follow-up, limiting assessment of longer-term associations. Our findings are consistent with previous ALSPAC analyses showing greater increases in adiposity among children with higher UPF consumption, but extend these findings by examining obesity risk^15^. Differences from other cohorts may reflect variation in age at exposure, follow-up duration, dietary assessment, and study setting^10,39^.

The association between HFSS-UK consumption and body fat percentage, despite null or inconsistent associations with other obesity outcomes, may reflect differences in how these outcomes capture variation in body composition. Body fat percentage directly quantifies relative fat mass, whereas BMI and waist-to-height ratio are indirect measures influenced by other body components. Previous evidence indicates that BMI variation in children can partly reflect differences in fat-free mass, and that BMI and waist circumference show only moderate correlations with DXA-derived estimates of body fat^40,41^. However, given the inconsistent associations across obesity outcomes, this finding should be interpreted cautiously.

This study has several strengths, including the prospective design, long follow-up from childhood to early adulthood, repeated three-day food records, and multiple measures. This is also the first study to compare UPF and multiple HFSS classification approaches within the same child population.

Limitations include potential reporting error due to self-reported food records and exposure misclassification from the use of proxy data and assumptions for some HFSS classifications. Dietary intake was assessed during childhood and may not capture subsequent dietary changes. As with many longitudinal cohorts, attrition may have introduced selection bias, although missing data were handled using multiple imputation. Finally, residual confounding cannot be excluded despite adjustment for several sociodemographic, maternal, and behavioural factors.

To our knowledge, this is the first prospective assessment of UPF and multiple HFSS classifications in relation to incident childhood obesity. Our findings demonstrate that associations with childhood obesity vary according to the classification approach used, highlighting that these systems are not interchangeable and that the criteria used shape the dietary exposures identified and their association with obesity risk. These findings underscore the importance of carefully evaluating food classification systems against health outcomes to inform policies aimed at improving children’s diets and preventing obesity.

## Data Availability

The informed consent obtained from ALSPAC (Avon Longitudinal Study of Parents and Children) participants does not allow the data to be made available through any third party maintained public repository. Supporting data are available from ALSPAC on request under the approved proposal number, B4795. Full instructions for applying for data access can be found here: http://www.bristol.ac.uk/alspac/researchers/access/. The ALSPAC study website contains details of all available data (http://www.bristol.ac.uk/alspac/researchers/our-data/).

http://www.bristol.ac.uk/alspac/researchers/our-data/

## Contributors

MS and KC had full access to the data in the study and take responsibility for the integrity of the data and the accuracy of the data analysis. EPV and KC conceived the study. KC, MS, and EPV developed the study design. MS performed the statistical analyses with input from KC and EPV. All authors provided expert input and methodological advice, contributed to the interpretation of findings, provided important intellectual content, reviewed the manuscript, and approved the final version for submission.

## Data Sharing

The informed consent obtained from ALSPAC (Avon Longitudinal Study of Parents and Children) participants does not allow the data to be made available through any third party maintained public repository. Supporting data are available from ALSPAC on request under the approved proposal number, B4795. Full instructions for applying for data access can be found here: http://www.bristol.ac.uk/alspac/researchers/access/. The ALSPAC study website contains details of all available data (http://www.bristol.ac.uk/alspac/researchers/our-data/).

## Ethical approval and informed consent

Ethical approval for the study was obtained from the ALSPAC Ethics and Law Committee and the Local Research Ethics Committees. Informed consent for the use of all data collected was obtained from participants following the recommendations of the ALSPAC Ethics and Law Committee at the time. Participants can contact the study team at any time to retrospectively withdraw consent for their data to be used. Study participation is voluntary and during all data collection sweeps, information was provided on the intended use of data.

## Acknowledgements

This research has received funding from the National Institute for Health and Care Research (NIHR) Public Health Research programme (NIHR174105). The views expressed are those of the author(s) and not necessarily those of the NIHR or the Department of Health and Social Care. A comprehensive list of grant funding is available on the ALSPAC website (http://www.bristol.ac.uk/alspac/external/documents/grant-acknowledgements.pdf). We thank the families who took part in this study, the midwives for their help in recruiting them, and the ALSPAC team, which includes interviewers, computer and laboratory technicians, clerical workers, research scientists, volunteers, managers, receptionists, and nurses.

## References

1. World Health Organization. Policies to protect children from the harmful impact of food marketing: WHO guideline. Geneva: World Health Organization; 2023. Available from: https://www.who.int/publications/i/item/9789240075412 [cited 2026 Jan 5].

2. Labonté ME, Poon T, Gladanac B, et al. Nutrient Profile Models with Applications in Government-Led Nutrition Policies Aimed at Health Promotion and Noncommunicable Disease Prevention: A Systematic Review. Adv Nutr. Nov 1 2018;9(6):741–788. doi:10.1093/advances/nmy045

3. Martin C, Turcotte M, Cauchon J, et al. Systematic Review of Nutrient Profile Models Developed for Nutrition-Related Policies and Regulations Aimed at Noncommunicable Disease Prevention -An Update. Adv Nutr. Nov 2023;14(6):1499–1522. doi:10.1016/j.advnut.2023.08.013

4. Scrinis G, Popkin BM, Corvalan C, et al. Policies to halt and reverse the rise in ultra-processed food production, marketing, and consumption. Lancet. Dec 6 2025;406(10520):2685–2702. doi:10.1016/S0140-6736(25)01566-1

5. FAO, PAHO, UNICEF. Front-of-pack nutrition labelling in Latin America and the Caribbean – Guidance note. Santiago: FAO; 2023. doi:10.4060/cc1545en. Available from: https://openknowledge.fao.org/server/api/core/bitstreams/72c6788c-d339-4f98-9a2f-3b06e01b97f6/content [cited 2025 Aug 18].

6. Department of Health and Social Care. The nutrient profiling model 2004 to 2005. London: DHSC; 2011. Available from: https://www.gov.uk/government/publications/the-nutrient-profiling-model [cited 2025Oct 7].

7. Pan American Health Organization. Pan American Health Organization nutrient profile model. Washington, D.C.: PAHO; 2016. Available from: https://www.paho.org/en/nutrient-profile-model [cited 2025 Oct 7].

8. World Health Organization Regional Office for Europe. WHO Regional Office for Europe nutrient profile model: second edition. Copenhagen: WHO Regional Office for Europe; 2023. Available from: https://www.who.int/europe/publications/i/item/WHO-EURO-2023-6894-46660-68492 [cited 2026 Jan 12].

9. Barrett EM, Afrin H, Rayner M, et al. Criterion validation of nutrient profiling systems: a systematic review and meta-analysis. Am J Clin Nutr. Jan 2024;119(1):145–163. doi:10.1016/j.ajcnut.2023.10.013

10. Monteiro CA, Louzada ML, Steele-Martinez E, et al. Ultra-processed foods and human health: the main thesis and the evidence. Lancet. Dec 6 2025;406(10520):2667–2684. doi:10.1016/S0140-6736(25)01565-X

11. UK Parliament House of Lords Food, Diet and Obesity Committee. Recipe for health: a plan to fix our broken food system. HL Paper 19. London: House of Lords; 2024. Available from: https://publications.parliament.uk/pa/ld5901/ldselect/ldmfdo/19/19.pdf [cited 2025 Nov 4].

12. Rauber F, da Costa Louzada ML, Steele EM, Millett C, Monteiro CA, Levy RB. Ultra-Processed Food Consumption and Chronic Non-Communicable Diseases-Related Dietary Nutrient Profile in the UK (2008-2014). Nutrients. May 9 2018;10(5):587. doi:10.3390/nu10050587

13. Boyd A, Golding J, Macleod J, et al. Cohort Profile: the ’children of the 90s’--the index offspring of the Avon Longitudinal Study of Parents and Children. Int J Epidemiol. Feb 2013;42(1):111–27. doi:10.1093/ije/dys064

14. Fraser A, Macdonald-Wallis C, Tilling K, et al. Cohort Profile: the Avon Longitudinal Study of Parents and Children: ALSPAC mothers cohort. Int J Epidemiol. Feb 2013;42(1):97–110. doi:10.1093/ije/dys066

15. Chang K, Khandpur N, Neri D, et al. Association Between Childhood Consumption of Ultraprocessed Food and Adiposity Trajectories in the Avon Longitudinal Study of Parents and Children Birth Cohort. JAMA Pediatr. Sep 1 2021;175(9):e211573. doi:10.1001/jamapediatrics.2021.1573

16. Emmett P. Dietary assessment in the Avon Longitudinal Study of Parents and Children. Eur J Clin Nutr. Feb 2009;63 Suppl 1:S38–44. doi:10.1038/ejcn.2008.63

17. Monteiro CA, Cannon G, Levy RB, et al. Ultra-processed foods: what they are and how to identify them. Public Health Nutr. Apr 2019;22(5):936–941. doi:10.1017/S1368980018003762

18. Martinez-Steele E, Khandpur N, Batis C, et al. Best practices for applying the Nova food classification system. Nat Food. Jun 2023;4(6):445–448. doi:10.1038/s43016-023-00779-w

19. Department of Health and Social Care. Nutrient profiling model 2018: technical guidance. London: DHSC; 2026. Available from: https://www.gov.uk/government/publications/nutrient-profiling-model-2018/nutrient-profiling-model-2018-technical-guidance [cited 2025 Nov 23].

20. Department of Health and Social Care. Restricting promotions of products high in fat, sugar and salt by location and by price: government response to public consultation. London: DHSC; 2021. Available from: https://www.gov.uk/government/consultations/restricting-promotions-of-food-and-drink-that-is-high-in-fat-sugar-and-salt/outcome/restricting-promotions-of-products-high-in-fat-sugar-and-salt-by-location-and-by-price-government-response-to-public-consultation [cited 2025 Dec 1].

21. Department of Health and Social Care, Food Standards Agency. National Diet and Nutrition Survey. London: DHSC; 2026. Available from: https://www.gov.uk/government/collections/national-diet-and-nutrition-survey [cited 2026 Apr 11].

22. Avon Longitudinal Study of Parents and Children. Access data and samples. Bristol: University of Bristol; 2026. Available from: https://www.bristol.ac.uk/alspac/researchers/our-data/ [cited 2026 Apr 4].

23. Cole TJ, Bellizzi MC, Flegal KM, Dietz WH. Establishing a standard definition for child overweight and obesity worldwide: international survey. BMJ. May 6 2000;320(7244):1240–3. doi:10.1136/bmj.320.7244.1240

24. National Institute for Health and Care Excellence. Overweight and obesity management (NICE guideline NG246). London: NICE; 2025. Available from: https://www.nice.org.uk/guidance/ng246/chapter/identifying-and-assessing-overweight-obesity-and-central-adiposity#how-to-take-measurements-in-adults [cited 2025 Aug 11].

25. McCarthy HD, Cole TJ, Fry T, Jebb SA, Prentice AM. Body fat reference curves for children. Int J Obes (Lond). Apr 2006;30(4):598–602. doi:10.1038/sj.ijo.0803232

26. Wright CM, Emmett PM, Ness AR, Reilly JJ, Sherriff A. Tracking of obesity and body fatness through mid-childhood. Arch Dis Child. Aug 2010;95(8):612–7. doi:10.1136/adc.2009.164491

27. Johnson L, Mander AP, Jones LR, Emmett PM, Jebb SA. Energy-dense, low-fiber, high-fat dietary pattern is associated with increased fatness in childhood. Am J Clin Nutr. Apr 2008;87(4):846–54. doi:10.1093/ajcn/87.4.846

28. Ambrosini GL, Emmett PM, Northstone K, Howe LD, Tilling K, Jebb SA. Identification of a dietary pattern prospectively associated with increased adiposity during childhood and adolescence. Int J Obes (Lond). Oct 2012;36(10):1299–1305. doi:10.1038/ijo.2012.127

29. Noble M, Wright G, Dibben C, et al. The English indices of deprivation 2004. London: Office of the Deputy Prime Minister; 2004.

30. Onita BM, Azeredo CM, Jaime PC, Levy RB, Rauber F. Eating context and its association with ultra-processed food consumption by British children. Appetite. Feb 1 2021;157:105007. doi:10.1016/j.appet.2020.105007

31. Chavez-Ugalde IY, de Vocht F, Jago R, et al. Ultra-processed food consumption in UK adolescents: distribution, trends, and sociodemographic correlates using the National Diet and Nutrition Survey 2008/09 to 2018/19. Eur J Nutr. Oct 2024;63(7):2709–2723. doi:10.1007/s00394-024-03458-z

32. Kesaite V, Chavez-Ugalde Y, White M, Adams J. Overlap between ultra-processed food and food that is high in fat, salt or sugar: analysis of 11 annual waves of the UK National Diet and Nutrition Survey 2008/2009-2018/2019. BMJ Nutr Prev Health. 2025;8(1):e001035. doi:10.1136/bmjnph-2024-001035

33. Romero Ferreiro C, Lora Pablos D, Gómez de la Cámara A. Two Dimensions of Nutritional Value: Nutri-Score and NOVA. Nutrients. Aug 13 2021;13(8):2783. doi:10.3390/nu13082783

34. Sarda B, Kesse-Guyot E, Deschamps V, et al. Complementarity between the updated version of the front-of-pack nutrition label Nutri-Score and the food-processing NOVA classification. Public Health Nutr. Feb 1 2024;27(1):e63. doi:10.1017/S1368980024000296

35. Canella DS, Pereira Montera VDS, Oliveira N, Mais LA, Andrade GC, Martins APB. Food additives and PAHO’s nutrient profile model as contributors’ elements to the identification of ultra-processed food products. Sci Rep. Aug 30 2023;13(1):13698. doi:10.1038/s41598-023-40650-3

36. Martini D, Godos J, Bonaccio M, Vitaglione P, Grosso G. Ultra-Processed Foods and Nutritional Dietary Profile: A Meta-Analysis of Nationally Representative Samples. Nutrients. Sep 27 2021;13(10):3390. doi:10.3390/nu13103390

37. Neri D, Steele EM, Khandpur N, et al. Ultraprocessed food consumption and dietary nutrient profiles associated with obesity: A multicountry study of children and adolescents. Obes Rev. Jan 2022;23 Suppl 1:e13387. doi:10.1111/obr.13387

38. Department of Health and Social Care. UK nutrient profiling model: review and consultation outcome. London: DHSC; 2026. Available from: https://www.gov.uk/government/consultations/consultation-on-the-uk-nutrient-profiling-model-2018-review/outcome/uk-nutrient-profiling-model-review-and-consultation-outcome [cited 2026 Apr 5].

39. Robles B, Mota-Bertran A, Saez M, Solans M. Association between ultraprocessed food consumption and excess adiposity in children and adolescents: A systematic review. Obes Rev. Oct 2024;25(10):e13796. doi:10.1111/obr.13796

40. Freedman DS, Wang J, Maynard LM, et al. Relation of BMI to fat and fat-free mass among children and adolescents. Int J Obes (Lond). Jan 2005;29(1):1–8. doi:10.1038/sj.ijo.0802735

41. Jensen NS, Camargo TF, Bergamaschi DP. Comparison of methods to measure body fat in 7-to-10-year-old children: a systematic review. Public Health. Apr 2016;133:3–13. doi:10.1016/j.puhe.2015.11.025

