## Supplementary Material for "Nutrient profiling models and ultra-processed food consumption in relation to childhood obesity risk: a prospective study in the ALSPAC cohort"

**Table of contents**

**Supplementary Methods: Derivation of HFSS dietary exposure classifications**

**Supplementary Table 1. Description of Nova food groups with examples**

**Supplementary Table 2. Food group classification for deriving additional nutrient components required for HFSS classification in the ALSPAC cohort using the UK National Diet and Nutrition Survey data, 2008/09-2011/12.**

**Supplementary Table 3. Timing of anthropometric and body composition data collection across follow up of participants of the ALSPAC cohort**

**Supplementary Table 4. Multivariable Cox regression analysis of the associations between baseline dietary measures (% kcal/day) and incident obesity among children in the ALSPAC cohort**

**Supplementary Table 5. Cox regression analysis of the association between foods classified as both UPF and HFSS (UPF-HFSS intersection) expressed as % g/day and obesity outcomes in the ALSPAC cohort study**

**Supplementary Table 6. Cox regression analysis of the association between foods classified as both UPF and HFSS (UPF-HFSS intersection) expressed as % kcal/day and obesity outcomes in the ALSPAC cohort study**

**Supplementary Table 7: Multivariable Cox regression analysis of the associations between baseline dietary measures derived from the UK Food Standards Agency Nutrient Profiling Models (% g/day) and incident obesity among children in the ALSPAC cohort.** The Nutrient Profiling Models were applied to all food groups without exemption.

**Supplementary Table 8: Multivariable Cox regression analysis of the associations between baseline dietary measures derived from the UK Food Standards Agency Nutrient Profiling Models (% kcal/day) and incident obesity among children in the ALSPAC cohort.** The Nutrient Profiling Models were applied to all food groups without exemption.

**Supplementary Table 9.** **Complete-case Cox regression analysis of associations between ultra-processed food and HFSS consumption (% g/day) and obesity outcomes in the ALSPAC cohort (N = 5,098)**

**Supplementary Table 10.** **Complete-case Cox regression analysis of the associations between ultra-processed food and HFSS consumption (% kcal/day) and obesity outcomes in the ALSPAC cohort (N = 5,098)**

**Supplementary Table 11. Cox regression analysis of the association between UPF consumption (% g/day) and obesity outcomes, with additional adjustment for total energy intake, saturated fat, total sugar, sodium, and fibre**

**Supplementary Table 12. Cox regression analysis of the association between UPF consumption (% kcal/day) and obesity outcomes, with additional adjustment for total energy intake, saturated fat, total sugar, sodium, and fibre**

**Supplementary Figure 1.** **Overlap between foods high in fat, sugar and salt (HFSS) and processed and ultra-processed foods (Nova groups 3 and Nova 4) consumed at baseline among study participants.**

**Supplementary Figure 2. Distribution of children across HFSS food consumption quartiles within UPF consumption quartiles (% g/day), according to the UK Nutrient Profiling Model (HFSS-UK) and the Pan American Health Organization Nutrient Profile Model (HFSS-PAHO)**

**Supplementary Figure 3. Supplement Figure 2: Distribution of children across HFSS food consumption quartiles within UPF consumption quartiles (% kcal/day), according to the UK Nutrient Profiling Model (HFSS-UK) and the Pan American Health Organization Nutrient Profile Model (HFSS-PAHO)**

**Supplementary Figure 4. Kaplan-Meier estimates of cumulative incidence of waist-to-height-ratio-defined obesity according to quartiles of baseline dietary exposure (% g/day)**

**Supplementary Figure 5. Kaplan-Meier estimates of cumulative incidence of body fat percentage-defined obesity according to quartiles of baseline dietary exposure (% g/day)**

**Supplementary Methods: Derivation of HFSS dietary exposure classifications**

HFSS classifications were derived using three nutrient profiling models:

(1) **UK Food Standards Agency Nutrient Profiling Model (2004-2005; HFSS-UK)**

The HFSS-UK classification was based on the UK FSA Nutrient Profile Model developed in 2004-2005.

The model applies a points-based scoring system per 100g. The model assigns points for nutrients considered less favourable (A points), including energy, saturated fat, total sugars, and sodium. Points are also assigned for beneficial components (C points), including fruit, vegetables and nuts, non-starch polysaccharide (NSP) fibre, and protein. The final nutrient profile score is calculated by subtracting C points from A points. For foods, products with a final score ≥4 points are classified as HFSS. For drinks, products with a final score ≥1 point are classified as HFSS.

For products requiring reconstitution, nutrient profile scores were calculated based on the product as consumed. The nutrient composition of the powdered product and the specified liquid component were combined to determine the nutrient composition of the reconstituted product. Nutrient values were then converted to a per 100 g basis before application of the nutrient profile algorithm.

Foods with a final score ≥4 and drinks with a final score ≥1 were classified as HFSS.

For products requiring reconstitution, nutrient profile scores were calculated using the product as consumed. Nutrient values of the powdered product and liquid component were combined and converted to a per 100g basis before application of the nutrient profiling algorithm.

(2) **Pan American Health Organization Nutrient Profile Model (HFSS-PAHO)**

HFSS-PAHO classification was based on the PAHO Nutrient Profile Model. A food item was classified as HFSS if it met any of the following criteria:

- free sugars contributed ≥10% of total energy;
- total fat contributed ≥30% of total energy;
- saturated fat contributed ≥10% of total energy;
- trans fat contributed ≥1% of total energy;
- sodium content was ≥1 mg/kcal.
- The product contained non-sugar sweeteners (any amount).

Because the PAHO model was developed for packaged products, classification was restricted to processed and ultra-processed foods (Nova groups 3 and 4).

(3) **Revised UK Food Standards Agency Nutrient Profiling Model (2018; HFSS-UK2018)**

The revised UK Food Standards Agency Nutrient Profile Model (HFSSUK2018) was derived as a secondary exposure. The model represents an update of the original UK FSA Nutrient Profile Model (2004-2005) and was developed to reflect changes in dietary recommendations and scientific evidence but it has not yet been implemented in UK policy.

The HFSSUK2018 model retains the points-based scoring structure of the 2004-2005 model. However, several components of the nutrient profile algorithm were updated. The nutrient components used to assign points for nutrients to limit were changed from total sugars to free sugars and from sodium to salt. The fibre component used for beneficial points was updated from non-starch polysaccharide (NSP) fibre to AOAC fibre. In addition, the fruit, vegetable and nut component was expanded to include seeds.

The classification thresholds remained unchanged from the 2004-2005 model (i.e. foods scoring ≥4 points and drinks scoring ≥1 point classified as HFSS).

Seed content data were unavailable within the nutrient composition database used in this study. Therefore, seeds were not included in the fruit, vegetable, nut and seed component when applying the HFSS-UK2018 model. This represents a limitation of the HFSS-UK2018 classification applied in this analysis.

For products requiring reconstitution, nutrient profile scores were calculated using the product as consumed. The nutrient composition of the powdered product and the specified liquid component were combined, converted to a per 100g basis, and then used to calculate the HFSS-UK2018 score.

**Estimation of unavailable nutrient profile components**

Multiple components required for nutrient profiling were unavailable in ALSPAC. The UK FSA 2004-2005 model required fruit, vegetable and nut content. The PAHO model required free sugar content. The UK FSA 2018 model required free sugar and AOAC fibre content.

NDNS years 1-4 (2008/09-2011/12) were used as a proxy dataset because these represented the closest available dietary data collection period to ALSPAC. Because the PAHO model applies to packaged processed products, HFSSPAHO classification was restricted to Nova groups 3 and 4.

The 1,842 eligible processed and ultra-processed ALSPAC food items were mapped to 103 NDNS-derived food groups. Grouping considered: Nova group; whether products required reconstitution; free sugar content; fruit, vegetable and nut content. Mean values for free sugars, fruit, vegetables, and nuts were calculated for each NDNS group and assigned to corresponding ALSPAC food groups. The list of the mapped food groups is provided in **Supplementary Table 2**.

Salt was derived from sodium using the WHO conversion:

Salt (g) = sodium (mg) × 2.542 ÷ 1000

Seed content was unavailable in both datasets and was therefore not included in the fruit, vegetable and nut component.

Information on the liquid used and volume of liquid added to reconstituted products was unavailable in ALSPAC. Therefore, products requiring reconstitution were assumed to be prepared with water. NDNS dietary records were used to estimate representative diluent volumes based on consumption of “water as a diluent” alongside comparable reconstituted products. Mean diluent volumes were calculated for each of the 105 food groups and assigned to corresponding ALSPAC groups. Nutrient composition was then calculated for the product as consumed before HFSS classification.

**Supplementary Table 1. Description of Nova food groups with examples**

| Food group | Description | Examples |
| --- | --- | --- |
| Nova 1 minimally processed foods and beverages | Edible parts of plants or animals altered only by processes that preserve them without adding substances including squeezing, boiling, pasteurisation, chilling, drying, and freezing. | Pasteurised milk, plain yoghurt without added sugar or flavours, fresh or frozen fruits and vegetables, dried legumes, whole grains, plain nuts and seeds, eggs, and fresh meat. |
| Nova 2 processed culinary ingredients | Substances extracted from Group 1 foods or nature and used to prepare meals. Processing methods include pressing, refining, extraction, and mining. | Butter, sugar, honey, salt, lard, and oils. |
| Nova 3 processed foods | Foods made by Group 1 foods with Group 2 culinary ingredients, and remain recognisable as modified versions of the original food, using processing techniques such as canning, bottling, and non-alcoholic fermentation. | Cheeses, breads made from flour, water, salt and yeast, canned vegetables with added salt, canned legumes with added salt, canned fish, salted or smoked foods, fermented vegetables, and preserved fruits. |
| Nova 4 ultra-processed foods and beverages | Industrial formulations manufactured using ingredients of mostly or exclusive industrial use, derived from food constituents or other sources, produced through complex industrial processes. They typically contain additives designed to modify flavour, colour, texture, or appearance (such as flavourings, colourings, emulsifiers, sweeteners, and thickeners) and substances not commonly used in home cooking. | Industrially manufactured baked goods, breakfast cereals, packaged snack foods, ready-made meals (ready-to-eat or ready-to-heat), confectionery items, sweetened milk- or yoghurt-based drinks, carbonated beverages, and products containing low- or no-calorie sweeteners. |

Note: Food items in ALSPAC were classified according to the Nova food processing classification system. This classification was used to identify ultra-processed foods. In addition, HFSS classifications were applied to foods in Nova groups 3 and 4, representing processed and ultra-processed foods, respectively.

**Supplementary Table 2. Food group classification for deriving additional nutrient components required for HFSS classification in the Avon Longitudinal Study of Parents and Children using the UK National Diet and Nutrition Survey data, 2008/09-2011/12.**

| Food group | Food group description |
| --- | --- |
| Items classified as Nova 3 - processed foods | |
| 1 | Bread |
| 2 | Other bread products (e.g., croissant, brioche, teacake) |
| 3 | Cheese |
| 4 | Cheese sauce |
| 5 | White sauce |
| 6 | Bacon and salt beef |
| 7 | Sausage (including chorizo, corned beef, meat paste) |
| 8 | Cured and canned fish and seafood |
| 9 | Pickled foods (e.g., pickle, olive, sauerkraut) |
| 10 | Canned vegetable |
| 11 | Tomato juice |
| 12 | Tomato puree |
| 13 | Sun dried tomato |
| 14 | Canned tomato |
| 15 | Vegetable snacks (e.g., vegetable crisps, crispy seaweed) |
| 16 | Canned and prepared legume products (e.g., canned bean, baked bean, hummus) |
| 17 | Tofu |
| 18 | Nuts and nut butter |
| 19 | Coconut milk |
| 20 | Fruits preserved or prepared with added sugar (e.g., fruits in syrup, fruit stew with sugar, fruit chutney) |
| 21 | Canned fruit in juice |
| 22 | Dried fruits |
| 23 | Banana chips |
| 24 | Wine and sherry |
| 25 | Beer and cider |
| 26 | Scone |
| 27 | Condense milk |
| 28 | Jam |
| 29 | Dried raw seaweed |
| Items classified as Nova 4 – Ultra-processed foods | |
| 30 | Soft drinks |
| 31 | Low-calorie carbonated beverages |
| 32 | Fruit juice beverages |
| 33 | Diet fruit juice beverages |
| 34 | Dried milk |
| 35 | Alternative milk |
| 36 | Flavoured milk and powdered beverages reconstituted with milk |
| 37 | Milk shake |
| 38 | Powdered beverages |
| 39 | Yogurt (dairy and non-dairy) |
| 40 | White bread |
| 41 | Wholemeal and brown breads |
| 42 | Dried pasta (gluten free) |
| 43 | Other bread (e.g., crumpet, garlic bread, tortilla, naan, ciabatta) |
| 44 | Breakfast cereal and cereal bars |
| 45 | Cereal bars with dried fruit |
| 46 | Cereal bars with dried fruit and nut |
| 47 | Chocolate confectionery |
| 48 | Sugar confectionery |
| 49 | Sugar free and diabetic confectionery |
| 50 | Package savoury snacks (e.g., crisps, crackers, pretzels, popcorn) |
| 51 | Packaged sweet snacks (e.g., biscuits, shortbread, teacake, chocolate covered bar) |
| 52 | Sweet snacks with fruits and nuts |
| 53 | Sweet snacks with nuts |
| 54 | Non-sweet crackers (e.g., breadstick, rusk, oatcake, crispbread) |
| 55 | Cake and sweet pastries |
| 56 | Fruit pie |
| 57 | Sweet bread |
| 58 | Ice-cream |
| 59 | Packaged desserts (e.g., mousse, custard, pudding, jelly, fudge, meringues) |
| 60 | Meat products (e.g., cured meat, pork crackling, pastrami) |
| 61 | Bacon and ham |
| 62 | Processed seafood (e.g., crab sticks, fish paste) |
| 63 | Meat pies and pastries |
| 64 | Chips and potato products |
| 65 | Burger and hotdog |
| 66 | Red meat dishes with sauce (e.g., meat curry, meatball with sauce, stew, meat in gravy, ribs with barbeque sauce) |
| 67 | Red meat dishes without sauce (e.g., roast meat, meatballs) |
| 68 | Red meat dishes with carbohydrates (e.g., beef with potatoes, beef with noodles, beef curry with rice, pasta with meat) |
| 69 | Coated poultry products (e.g., battered fried chicken, chicken nuggets) |
| 70 | Poultry dishes with sauce (e.g., curry) |
| 71 | Poultry dishes without sauce (e.g., turkey slices) |
| 72 | Poultry dishes with carbohydrates (e.g., chicken curry with rice) |
| 73 | **Coated or fried fish and seafood (e.g., fish fingers)** |
| 74 | Fish dishes with sauce (e.g., fish curry) |
| 75 | Fish dishes with carbohydrates |
| 76 | Pre-packaged salads |
| 77 | Vegetable dishes with carbohydrates (e.g., vegetable lasagna, vegetable curry with rice) |
| 78 | Vegetable dishes without carbohydrates |
| 79 | Meat alternative |
| 80 | Meat alternative ready meals with carbohydrates |
| 81 | Meat alternative ready meals without carbohydrates |
| 82 | Baked bean |
| 83 | Other cereal-based products (e.g., Yorkshire pudding, nachos with cheese, sesame prawn toast) |
| 84 | Margarine and fat spreads |
| 85 | Cheese |
| 86 | Cream |
| 87 | Condiments and cooking sauces |
| 88 | Reduced-sugar jam |
| 89 | Diabetic jam |
| 90 | Sweet spreads |
| 91 | Artificial sweeteners |
| 92 | Liqueurs and spirits |
| 93 | Alcoholic soft drinks |
| 94 | Sweeteners and syrups |
| 95 | Infant formula |
| 96 | Baby and toddler ready meals |
| 97 | Ready-to-eat soups |
| 98 | Powdered soups |
| 99 | Powdered coffee creamers |
| 100 | Tzatziki |
| 101 | Coconut cream |
| 102 | Cheese sauce |
| 103 | Fruit snack bars |

**Supplementary Table 3. Timing of anthropometric and body composition data collection across follow up of participants of the ALSPAC cohort**

| Measurement^¥^ | Age of participants (years)* | | | | | | | | | |
| --- | --- | --- | --- | --- | --- | --- | --- | --- | --- | --- |
|  | 7 | 8 | 9 | 10 | 11 | 12 | 13 | 15 | 17 | 24 |
| Body mass index | ✓ | ✓ | ✓ | ✓ | ✓ | ✓ | ✓ | ✓ | ✓ | ✓ |
| Waist-to-height ratio | ✓ |  | ✓ | ✓ | ✓ | ✓ | ✓ | ✓ |  | ✓ |
| Body fat percentage |  |  | ✓ |  | ✓ |  | ✓ | ✓ | ✓ | ✓ |
| Fat mass index |  |  | ✓ |  | ✓ |  | ✓ | ✓ | ✓ | ✓ |

**Note:** *Data collection time points are presented according to participants’ age at assessment; assessments were conducted between 1 September 1998 to 15 October 2017.

^¥^ Mean number of measurements (standard deviation; range): body mass index:7.4 (SD 2.4; 2, 10); waist-to-height ratio: 6.1 (SD 1.8; 2, 8); body fat percentage: 4.5 (SD 1.3; 2, 6); fat mass index: 4.5 (SD 1.3; 2, 6).

**Supplementary Table 4. Multivariable Cox regression analysis of the associations between baseline dietary measures (% kcal/day) and incident obesity among children in the ALSPAC cohort**

|  |  |  | Cox regression analysis^a^ | | | |
| --- | --- | --- | --- | --- | --- | --- |
| Baseline dietary exposures  (% kcal/day) | Consumption  quartile | Incidence  (per 1,000 person-years) | Model 1^b^ | | Model 2^c^ | |
|  |  |  | Hazard ratio^d^  (95% CI) | P for trend^e^ | Hazard ratio  (95% CI) | P for trend^e^ |
| Obesity defined based on BMI | | | | | | |
| n for cases/non-cases = 1,262 / 6,230 | | | | | | |
| UPF | per 10% increase | - | 1.13 (1.08, 1.19)*** | - | 1.08 (1.03, 1.13)** | - |
|  | 1 (Lowest) | 14.6 | Reference | <0.001 | Reference | 0.003 |
|  | 2 | 15.0 | 1.0 (0.9, 1.2) |  | 1.0 (0.8, 1.2) |  |
|  | 3 | 18.0 | 1.2 (1.0, 1.4)* |  | 1.2 (1.0, 1.4) |  |
|  | 4 (Highest) | 20.8 | 1.4 (1.2, 1.6)*** |  | 1.2 (1.0, 1.4)* |  |
| HFSS-UK | per 10% increase | - | 1.04 (0.99, 1.09) | - | 1.02 (0.97, 1.07) | - |
|  | 1 (Lowest) | 15.4 | Reference | 0.1 | Reference | 0.6 |
|  | 2 | 17.0 | 1.1 (0.9, 1.3) |  | 1.1 (0.9, 1.3) |  |
|  | 3 | 18.5 | 1.2 (1.0, 1.4)* |  | 1.1 (1.0, 1.3) |  |
|  | 4 (Highest) | 17.3 | 1.1 (0.9, 1.3) |  | 1.0 (0.9, 1.2) |  |
| HFSS-UK 2018 | per 10% increase | - | 1.07 (1.02, 1.12)** | - | 1.04 (0.99, 1.09) | - |
|  | 1 (Lowest) | 15.4 | Reference | 0.02 | Reference | 0.2 |
|  | 2 | 16.4 | 1.1 (0.9, 1.2) |  | 1.0 (0.9, 1.2) |  |
|  | 3 | 17.8 | 1.1 (1.0, 1.3) |  | 1.1 (1.0, 1.3) |  |
|  | 4 (Highest) | 18.6 | 1.2 (1.02, 1.4)* |  | 1.1 (0.9, 1.3) |  |
| HFSS-PAHO | per 10% increase | - | 1.12 (1.07, 1.18)*** | - | 1.08 (1.02, 1.13)** | - |
|  | 1 (Lowest) | 14.7 | Reference | <0.001 | Reference | 0.003 |
|  | 2 | 15.5 | 1.0 (0.9, 1.2) |  | 1.0 (0.9, 1.2) |  |
|  | 3 | 17.0 | 1.1 (1.0, 1.3) |  | 1.1 (0.9, 1.3) |  |
|  | 4 (Highest) | 21.1 | 1.4 (1.2, 1.6)*** |  | 1.2 (1.1, 1.4)** |  |
| Obesity defined based on waist-to-height ratio | | | | | | |
| n for cases/non-cases = 1,902 / 5,382 | | | | | | |
| UPF | per 10% increase | - | 1.10 (1.05, 1.14)*** | - | 1.05 (1.01, 1.10)** | - |
|  | 1 (Lowest) | 26.1 | Reference | <0.001 | Reference | 0.005 |
|  | 2 | 25.2 | 1.0 (0.8, 1.1) |  | 0.9 (0.8, 1.1) |  |
|  | 3 | 29.7 | 1.1 (1.0, 1.3) |  | 1.1 (1.0, 1.2) |  |
|  | 4 (Highest) | 34.0 | 1.3 (1.1, 1.5)*** |  | 1.2 (1.02, 1.3)* |  |
| HFSS-UK | per 10% increase | - | 1.04 (1.004, 1.09)* | - | 1.03 (0.99, 1.07) | - |
|  | 1 (Lowest) | 27.4 | Reference | 0.1 | Reference | 0.5 |
|  | 2 | 27.0 | 1.0 (0.9, 1.1) |  | 1.0 (0.9, 1.1) |  |
|  | 3 | 30.8 | 1.1 (1.0, 1.3) |  | 1.1 (0.9, 1.2) |  |
|  | 4 (Highest) | 29.3 | 1.1 (0.9, 1.2) |  | 1.0 (0.9, 1.2) |  |
| HFSS-UK 2018 | per 10% increase | - | 1.05 (1.01, 1.09)* | - | 1.03 (0.99, 1.07) | - |
|  | 1 (Lowest) | 26.6 | Reference | 0.005 | Reference | 0.04 |
|  | 2 | 27.1 | 1.0 (0.9, 1.1) |  | 1.0 (0.9, 1.1) |  |
|  | 3 | 29.2 | 1.1 (0.9, 1.2) |  | 1.1 (0.9, 1.2) |  |
|  | 4 (Highest) | 31.7 | 1.2 (1.0, 1.3)** |  | 1.1 (1.0, 1.3) |  |
| HFSS-PAHO | per 10% increase | - | 1.09 (1.05, 1.14)*** | - | 1.06 (1.02, 1.10)** | - |
|  | 1 (Lowest) | 25.9 | Reference | <0.001 | Reference | 0.004 |
|  | 2 | 26.2 | 1.0 (0.9, 1.1) |  | 1.0 (0.8, 1.1) |  |
|  | 3 | 29.1 | 1.1 (1.0, 1.3) |  | 1.1 (1.0, 1.2) |  |
|  | 4 (Highest) | 33.7 | 1.3 (1.1, 1.5)*** |  | 1.2 (1.0, 1.3)* |  |
| Obesity defined based on fat percentage | | | | | | |
| n for cases/non-cases = 808 / 5,150 | | | | | | |
| UPF | per 10% increase | - | 1.14 (1.08, 1.21)*** | - | 1.10 (1.04, 1.17)** | - |
|  | 1 (Lowest) | 13.0 | Reference | <0.001 | Reference | 0.003 |
|  | 2 | 13.5 | 1.0 (0.8, 1.3) |  | 1.0 (0.8, 1.2) |  |
|  | 3 | 15.5 | 1.2 (1.0, 1.4) |  | 1.1 (0.9, 1.4) |  |
|  | 4 (Highest) | 19.3 | 1.5 (1.2, 1.8)*** |  | 1.3 (1.1, 1.6)** |  |
| HFSS-UK | per 10% increase | - | 1.10 (1.03, 1.16)** | - | 1.07 (1.004, 1.14)* | - |
|  | 1 (Lowest) | 13.2 | Reference | 0.006 | Reference | 0.04 |
|  | 2 | 13.7 | 1.0 (0.9, 1.3) |  | 1.0 (0.8, 1.3) |  |
|  | 3 | 17.9 | 1.4 (1.1, 1.7)** |  | 1.3 (1.0, 1.5)* |  |
|  | 4 (Highest) | 16.2 | 1.2 (1.0, 1.5)* |  | 1.2 (1.0, 1.4) |  |
| HFSS-UK 2018 | per 10% increase | - | 1.09 (1.03, 1.16)** | - | 1.07 (1.01, 1.14)* | - |
|  | 1 (Lowest) | 12.7 | Reference | <0.001 | Reference | 0.005 |
|  | 2 | 14.6 | 1.1 (0.9, 1.4) |  | 1.1 (0.9, 1.4) |  |
|  | 3 | 16.3 | 1.3 (1.1, 1.6)* |  | 1.3 (1.0, 1.5)* |  |
|  | 4 (Highest) | 17.5 | 1.4 (1.1, 1.7)** |  | 1.3 (1.1, 1.6)** |  |
| HFSS-PAHO | per 10% increase | - | 1.14 (1.07, 1.21)*** | - | 1.10 (1.03, 1.17)** | - |
|  | 1 (Lowest) | 12.6 | Reference | <0.001 | Reference | 0.001 |
|  | 2 | 14.0 | 1.1 (0.9, 1.4) |  | 1.0 (0.8, 1.3) |  |
|  | 3 | 15.8 | 1.3 (1.03, 1.5)* |  | 1.2 (1.0, 1.5)* |  |
|  | 4 (Highest) | 18.9 | 1.5 (1.2, 1.8)*** |  | 1.3 (1.1, 1.6)** |  |
| Obesity defined based on fat mass index | | | | | | |
| n for cases/non-cases = 924 / 4,689 | | | | | | |
| UPF | per 10% increase | - | 1.11 (1.05, 1.17)*** | - | 1.07 (1.01, 1.13)* | - |
|  | 1 (Lowest) | 16.9 | Reference | <0.001 | Reference | 0.03 |
|  | 2 | 17.2 | 1.0 (0.8, 1.2) |  | 1.0 (0.8, 1.2) |  |
|  | 3 | 18.2 | 1.1 (0.9, 1.3) |  | 1.0 (0.8, 1.2) |  |
|  | 4 (Highest) | 23.0 | 1.4 (1.1, 1.6)*** |  | 1.2 (1.01, 1.4)* |  |
| HFSS-UK | per 10% increase | - | 1.04 (0.98, 1.10) | - | 1.01 (0.96, 1.07) | - |
|  | 1 (Lowest) | 17.8 | Reference | 0.3 | Reference | 0.8 |
|  | 2 | 17.1 | 1.0 (0.8, 1.2) |  | 1.0 (0.8, 1.1) |  |
|  | 3 | 22.0 | 1.2 (1.0, 1.5)* |  | 1.2 (1.0, 1.4) |  |
|  | 4 (Highest) | 18.0 | 1.0 (0.8, 1.2) |  | 1.0 (0.8, 1.2) |  |
| HFSS-UK 2018 | per 10% increase | - | 1.05 (0.99, 1.11) | - | 1.03 (0.97, 1.09) | - |
|  | 1 (Lowest) | 17.1 | Reference | 0.1 | Reference | 0.4 |
|  | 2 | 19.0 | 1.1 (0.9, 1.3) |  | 1.1 (0.9, 1.3) |  |
|  | 3 | 19.0 | 1.1 (0.9, 1.3) |  | 1.1 (0.9, 1.3) |  |
|  | 4 (Highest) | 19.9 | 1.2 (1.0, 1.4) |  | 1.1 (0.9, 1.3) |  |
| HFSS-PAHO | per 10% increase | - | 1.12 (1.06, 1.18)*** | - | 1.08 (1.01, 1.14)* | - |
|  | 1 (Lowest) | 16.5 | Reference | <0.001 | Reference | 0.009 |
|  | 2 | 16.8 | 1.0 (0.8, 1.2) |  | 1.0 (0.8, 1.2) |  |
|  | 3 | 19.2 | 1.2 (1.0, 1.4) |  | 1.1 (0.9, 1.4) |  |
|  | 4 (Highest) | 22.8 | 1.4 (1.2, 1.6)*** |  | 1.2 (1.0, 1.5)* |  |

**^a^** Cox proportional hazards regression models were used to assess the associations between baseline dietary exposures and incident obesity. The percentage of daily food intake contributed by ultra-processed foods, HFSS-UK (2004/05 model), HFSS PAHO and HFSS-UK2018 (2018 model) at baseline was categorised into quartiles based on their distribution as a percentage of total energy intake. Applications of the HFSS definitions were restricted to processed and ultra-processed foods (groups Nova 3 and 4). Median (IQR) follow-up time (years): BMI-defined obesity, 10.0 (4.9, 16.3); waist-to-height ratio-defined obesity, 7.8 (4.3, 16.2); body fat percentage-defined obesity, 8.0 (4.3, 14.1); fat mass index-defined obesity, 7.9 (4.3, 14.0).

**^b^ Model 1 was unadjusted and included only the baseline dietary exposure.**

**^c^ Model 2** was adjusted for sex, ethnicity, birthweight, baseline moderate-to-vigorous physical activity, maternal pre-pregnancy BMI, maternal marital status, maternal highest educational attainment, and the Index of Multiple Deprivation 2004.

^d^ P-value < 0.05, ** P-value < 0.01, *** P-value < 0.001

^e^ P value for trend across quartiles of consumption

**Abbreviations:** ALSPAC, Avon Longitudinal Study of Parents and Children; UPF, ultra-processed foods; HFSS food, foods high in fat, salt, and sugar; CI, confidence interval; kcal, kilocalories; %kcal/day, percentage of total daily energy intake (kcal/day) contributed by the dietary exposure of interest; HFSS-UK, foods classified as high in fat, salt, and sugar according to the UK Food Standard Agency Nutrient Profile Model 2004-2005; HFSS-PAHO, foods classified as high in fat, salt, and sugar according to the Pan American Health Organization Nutrient Profile Model; HFSS-UK2018, foods classified as high in fat, salt, and sugar according to the UK Food Standard Agency Nutrient Profile Model 2018.

**Supplementary Table 5. Cox regression analysis of the association between foods classified as both UPF and HFSS (UPF-HFSS intersection) expressed as % g/day and obesity outcomes in the ALSPAC cohort study**

|  |  |  | Cox regression analysis^a^ | | | |
| --- | --- | --- | --- | --- | --- | --- |
| Baseline dietary exposures  (%g /day) | Consumption  quartile | Incidence  (per 1,000 person-years) | Model 1^b^ | | Model 2^c^ | |
|  |  |  | Hazard ratio^d^  (95% CI) | P for trend^e^ | Hazard ratio^d^  (95% CI) | P for trend^e^ |
| Obesity defined based on BMI | | | | | | |
| UPF-HFSS-UK | per 10% increase | - | 1.06 (1.00, 1.13)* | - | 1.04 (0.98, 1.11) | - |
|  | 1 (Lowest) | 16.1 | Reference | 0.40 | Reference | 0.72 |
|  | 2 | 17.0 | 1.1 (0.9, 1.2) |  | 1.0 (0.9, 1.2) |  |
|  | 3 | 18.0 | 1.1 (0.9, 1.3) |  | 1.1 (0.9, 1.3) |  |
|  | 4 (Highest) | 17.0 | 1.1 (0.9, 1.2) |  | 1.0 (0.9, 1.2) |  |
| UPF-HFSS-UK 2018 | per 10% increase | - | 1.07 (1.03, 1.12)*** | - | 1.04 (1.001, 1.08)* | - |
|  | 1 (Lowest) | 14.9 | Reference | <0.001 | Reference | 0.048 |
|  | 2 | 16.3 | 1.1 (0.9, 1.3) |  | 1.1 (0.9, 1.2) |  |
|  | 3 | 17.5 | 1.2 (1.0, 1.4) |  | 1.1 (0.9, 1.3) |  |
|  | 4 (Highest) | 19.6 | 1.3 (1.1, 1.5)** |  | 1.2 (1.0, 1.4) |  |
| UPF-HFSS-PAHO | per 10% increase | - | 1.13 (1.09, 1.17)*** | - | 1.09 (1.05, 1.13)*** | - |
|  | 1 (Lowest) | 13.8 | Reference | <0.001 | Reference | <0.001 |
|  | 2 | 14.9 | 1.1 (0.9, 1.2) |  | 1.0 (0.9, 1.2) |  |
|  | 3 | 17.4 | 1.2 (1.1, 1.4)* |  | 1.1 (1.0, 1.3) |  |
|  | 4 (Highest) | 22.7 | 1.6 (1.4, 1.8)*** |  | 1.4 (1.2, 1.6)*** |  |
| Obesity defined based on waist-to-height ratio | | | | | | |
| UPF-HFSS-UK | per 10% increase | - | 1.06 (1.01, 1.11)* | - | 1.05 (1.00, 1.10)* | - |
|  | 1 (Lowest) | 28.0 | Reference | 0.4 | Reference | 0.6 |
|  | 2 | 28.1 | 1.0 (0.9, 1.1) |  | 1.0 (0.9, 1.1) |  |
|  | 3 | 28.5 | 1.0 (0.9, 1.1) |  | 1.0 (0.9, 1.1) |  |
|  | 4 (Highest) | 29.7 | 1.1 (0.9, 1.2) |  | 1.0 (0.9, 1.2) |  |
| UPF-HFSS-UK 2018 | per 10% increase | - | 1.06 (1.02, 1.09)*** | - | 1.03 (1.00, 1.07) | - |
|  | 1 (Lowest) | 26.2 | Reference | 0.002 | Reference | 0.08 |
|  | 2 | 27.9 | 1.1 (0.9, 1.2) |  | 1.0 (0.9, 1.2) |  |
|  | 3 | 28.3 | 1.1 (0.9, 1.2) |  | 1.0 (0.9, 1.2) |  |
|  | 4 (Highest) | 32.2 | 1.2 (1.1, 1.4)** |  | 1.1 (1.0, 1.3) |  |
| UPF-HFSS-PAHO | per 10% increase | - | 1.11 (1.08, 1.14)*** | - | 1.07 (1.04, 1.10)*** | - |
|  | 1 (Lowest) | 24.2 | Reference | <0.001 | Reference | <0.001 |
|  | 2 | 25.5 | 1.0 (0.9, 1.2) |  | 1.0 (0.9, 1.1) |  |
|  | 3 | 30.0 | 1.2 (1.1, 1.4)** |  | 1.1 (1.0, 1.3) |  |
|  | 4 (Highest) | 35.9 | 1.5 (1.3, 1.6)*** |  | 1.3 (1.1, 1.5)*** |  |
| Obesity defined based on fat percentage | | | | | | |
| UPF-HFSS-UK | per 10% increase | - | 1.10 (1.02, 1.18)* | - | 1.10 (1.02, 1.18)* | - |
|  | 1 (Lowest) | 13.9 | Reference | 0.1 | Reference | 0.1 |
|  | 2 | 14.1 | 1.0 (0.8, 1.3) |  | 1.0 (0.8, 1.3) |  |
|  | 3 | 16.9 | 1.2 (1.0, 1.5) |  | 1.2 (1.0, 1.4) |  |
|  | 4 (Highest) | 15.9 | 1.1 (0.9, 1.4) |  | 1.2 (1.0, 1.4) |  |
| UPF-HFSS-UK 2018 | per 10% increase | - | 1.09 (1.04, 1.14)*** | - | 1.07 (1.01, 1.12)* | - |
|  | 1 (Lowest) | 12.6 | Reference | <0.001 | Reference | 0.01 |
|  | 2 | 14.9 | 1.2 (1.0, 1.4) |  | 1.1 (0.9, 1.4) |  |
|  | 3 | 15.9 | 1.3 (1.03, 1.5)* |  | 1.2 (1.01, 1.5)* |  |
|  | 4 (Highest) | 17.7 | 1.4 (1.2, 1.7)*** |  | 1.3 (1.1, 1.6)* |  |
| UPF-HFSS-PAHO | per 10% increase | - | 1.12 (1.08, 1.17)*** | - | 1.10 (1.05, 1.15)*** | - |
|  | 1 (Lowest) | 12.4 | Reference | <0.001 | Reference | <0.001 |
|  | 2 | 13.3 | 1.1 (0.9, 1.3) |  | 1.1 (0.9, 1.3) |  |
|  | 3 | 16.9 | 1.4 (1.1, 1.6)** |  | 1.3 (1.1, 1.6)* |  |
|  | 4 (Highest) | 19.1 | 1.5 (1.3, 1.9)*** |  | 1.4 (1.2, 1.7)*** |  |
| Obesity defined based on fat mass index | | | | | | |
| UPF-HFSS-UK | per 10% increase | - | 1.02 (0.95, 1.10) | - | 1.01 (0.94, 1.09) | - |
|  | 1 (Lowest) | 19.1 | Reference | 0.9 | Reference | 0.9 |
|  | 2 | 17.6 | 0.9 (0.8, 1.1) |  | 0.9 (0.8, 1.1) |  |
|  | 3 | 19.4 | 1.0 (0.8, 1.2) |  | 1.0 (0.8, 1.2) |  |
|  | 4 (Highest) | 18.8 | 1.0 (0.8, 1.2) |  | 1.0 (0.8, 1.2) |  |
| UPF-HFSS-UK 2018 | per 10% increase | - | 1.07 (1.03, 1.12)** | - | 1.05 (1.002, 1.10)* | - |
|  | 1 (Lowest) | 15.9 | Reference | <0.001 | Reference | 0.01 |
|  | 2 | 18.1 | 1.1 (0.9, 1.4) |  | 1.1 (0.9, 1.3) |  |
|  | 3 | 19.5 | 1.2 (1.03, 1.5)* |  | 1.2 (1.0, 1.4) |  |
|  | 4 (Highest) | 21.7 | 1.4 (1.1, 1.6)*** |  | 1.2 (1.04, 1.5)* |  |
| UPF-HFSS-PAHO | per 10% increase | - | 1.12 (1.07, 1.16)*** | - | 1.09 (1.04, 1.13)*** | - |
|  | 1 (Lowest) | 15.0 | Reference | <0.001 | Reference | <0.001 |
|  | 2 | 16.5 | 1.1 (0.9, 1.3) |  | 1.1 (0.9, 1.3) |  |
|  | 3 | 21.5 | 1.4 (1.2, 1.7)*** |  | 1.4 (1.1, 1.6)** |  |
|  | 4 (Highest) | 23.0 | 1.5 (1.3, 1.8)*** |  | 1.4 (1.1, 1.7)*** |  |

**^a^** Cox proportional hazards regression models were used to assess the associations between baseline dietary exposures of foods classified as both UPF and HFSS (% g/day) and incident obesity.

**^b^ Model 1 was unadjusted and included only the baseline dietary exposure.**

**^c^ Model 2** was adjusted for sex, ethnicity, birthweight, baseline moderate-to-vigorous physical activity, maternal pre-pregnancy BMI, maternal marital status, maternal highest educational attainment, and the Index of Multiple Deprivation 2004.

^d^ P-value < 0.05, ** P-value < 0.01, *** P-value < 0.001

^e^ P value for trend across quartiles of consumption

**Abbreviations:** ALSPAC, Avon Longitudinal Study of Parents and Children; CI, confidence interval; g, grams; % g/day, percentage of total daily food and beverage intake (g/day) contributed by the dietary exposure of interest; UPF-HFSS-UK, ultra-processed foods classified as high in fat, salt, and sugar according to the UK Food Standard Agency Nutrient Profile Model 2004-2005; UPF-HFSS-UK 2018, ultra-processed foods classified as high in fat, salt, and sugar according to the UK Food Standard Agency Nutrient Profile Model 2018; UPF-HFSS-PAHO, ultra-processed foods classified as high in fat, salt, and sugar according to the Pan American Health Organization Nutrient Profile Model.

**Supplementary Table 6. Cox regression analysis of the association between foods classified as both UPF and HFSS (UPF-HFSS intersection) expressed as % kcal/day and obesity outcomes in the ALSPAC cohort study**

|  |  |  | Cox regression analysis^a^ | | | |
| --- | --- | --- | --- | --- | --- | --- |
| Baseline dietary exposures  (%kcal /day) | Consumption  quartile | Incidence  (per 1,000 person-years) | Model 1^b^ | | Model 2^c^ | |
|  |  |  | Hazard ratio^d^  (95% CI) | P for trend^e^ | Hazard ratio^d^  (95% CI) | P for trend^e^ |
| Obesity defined based on BMI | | | | | | |
| UPF-HFSS-UK | per 10% increase | - | 1.05 (1.004, 1.1)* | - | 1.02 (0.97, 1.07) | - |
|  | 1 (Lowest) | 15.1 | Reference | 0.03 | Reference | 0.4 |
|  | 2 | 16.7 | 1.1 (0.9, 1.3) |  | 1.1 (0.9, 1.3) |  |
|  | 3 | 18.6 | 1.2 (1.0, 1.4)* |  | 1.1 (1.0, 1.3) |  |
|  | 4 (Highest) | 17.8 | 1.2 (1.0, 1.4) |  | 1.1 (0.9, 1.2) |  |
| UPF-HFSS-UK2018 | per 10% increase | - | 1.08 (1.03, 1.13)** | - | 1.04 (0.99, 1.09) | - |
|  | 1 (Lowest) | 15.8 | Reference | 0.01 | Reference | 0.2 |
|  | 2 | 15.4 | 1.0 (0.8, 1.1) |  | 0.9 (0.8, 1.1) |  |
|  | 3 | 18.1 | 1.1 (1.0, 1.3) |  | 1.1 (0.9, 1.2) |  |
|  | 4 (Highest) | 19.0 | 1.2 (1.0, 1.4)* |  | 1.1 (0.9, 1.2) |  |
| UPF-HFSS-PAHO | per 10% increase | - | 1.13 (1.08, 1.18)*** | - | 1.08 (1.03, 1.13)** | - |
|  | 1 (Lowest) | 14.5 | Reference | <0.001 | Reference | 0.004 |
|  | 2 | 15.2 | 1.0 (0.9, 1.2) |  | 1.0 (0.9, 1.2) |  |
|  | 3 | 18.1 | 1.2 (1.0, 1.4)* |  | 1.2 (1.0, 1.4) |  |
|  | 4 (Highest) | 20.7 | 1.4 (1.2, 1.6)*** |  | 1.2 (1.0, 1.4)* |  |
| Obesity defined based on waist-to-height ratio | | | | | | |
| UPF-HFSS-UK | per 10% increase | - | 1.05 (1.01, 1.09)* | - | 1.02 (0.98, 1.06) | - |
|  | 1 (Lowest) | 26.7 | Reference | 0.04 | Reference | 0.49 |
|  | 2 | 27.0 | 1.0 (0.9, 1.1) |  | 1.0 (0.9, 1.1) |  |
|  | 3 | 31.3 | 1.1 (1.0, 1.3)* |  | 1.1 (1.0, 1.2) |  |
|  | 4 (Highest) | 29.7 | 1.1 (1.0, 1.2) |  | 1.0 (0.9, 1.2) |  |
| UPF-HFSS-UK 2018 | per 10% increase | - | 1.05 (1.01, 1.10)** | - | 1.03 (0.99, 1.07) | - |
|  | 1 (Lowest) | 28.0 | Reference | 0.03 | Reference | 0.4 |
|  | 2 | 25.0 | 0.9 (0.8, 1.0) |  | 0.9 (0.8, 0.98)* |  |
|  | 3 | 30.4 | 1.1 (0.9, 1.2) |  | 1.0 (0.9, 1.1) |  |
|  | 4 (Highest) | 31.2 | 1.1 (1.0, 1.2) |  | 1.0 (0.9, 1.1) |  |
| UPF-HFSS-PAHO | per 10% increase | - | 1.10 (1.05, 1.14)*** | - | 1.05 (1.01, 1.09)* | - |
|  | 1 (Lowest) | 26.1 | Reference | <0.001 | Reference | 0.008 |
|  | 2 | 25.3 | 1.0 (0.8, 1.1) |  | 0.9 (0.8, 1.1) |  |
|  | 3 | 29.6 | 1.1 (1.0, 1.3) |  | 1.1 (0.9, 1.2) |  |
|  | 4 (Highest) | 34.0 | 1.3 (1.1, 1.5)*** |  | 1.1 (1.01, 1.3)* |  |
| Obesity defined based on fat percentage | | | | | | |
| UPF-HFSS-UK | per 10% increase | - | 1.10 (1.03, 1.16)** | - | 1.06 (1.00, 1.13)* | - |
|  | 1 (Lowest) | 12.9 | Reference | <0.001 | Reference | 0.006 |
|  | 2 | 12.9 | 1.0 (0.8, 1.2) |  | 1.0 (0.8, 1.2) |  |
|  | 3 | 17.8 | 1.4 (1.1, 1.7)** |  | 1.3 (1.0, 1.5)* |  |
|  | 4 (Highest) | 17.5 | 1.3 (1.1, 1.6)** |  | 1.2 (1.0, 1.5)* |  |
| UPF-HFSS-UK 2018 | per 10% increase | - | 1.10 (1.03, 1.16)** | - | 1.07 (1.004, 1.13)* | - |
|  | 1 (Lowest) | 13.0 | Reference | <0.001 | Reference | 0.007 |
|  | 2 | 13.5 | 1.0 (0.8, 1.3) |  | 1.0 (0.8, 1.2) |  |
|  | 3 | 16.7 | 1.3 (1.1, 1.6)* |  | 1.2 (1.0, 1.4) |  |
|  | 4 (Highest) | 17.9 | 1.4 (1.1, 1.7)** |  | 1.3 (1.0, 1.5)* |  |
| UPF-HFSS-PAHO | per 10% increase | - | 1.14 (1.08, 1.21)*** | - | 1.10 (1.03, 1.17)** | - |
|  | 1 (Lowest) | 13.0 | Reference | <0.001 | Reference | 0.004 |
|  | 2 | 13.6 | 1.0 (0.9, 1.3) |  | 1.0 (0.8, 1.2) |  |
|  | 3 | 15.6 | 1.2 (1.0, 1.5) |  | 1.1 (0.9, 1.4) |  |
|  | 4 (Highest) | 19.1 | 1.5 (1.2, 1.8)*** |  | 1.3 (1.1, 1.6)* |  |
| Obesity defined based on fat mass index | | | | | | |
| UPF-HFSS-UK | per 10% increase | - | 1.05 (0.99, 1.11) | - | 1.01 (0.96, 1.07) | - |
|  | 1 (Lowest) | 17.6 | Reference | 0.1 | Reference | 0.6 |
|  | 2 | 17.4 | 1.0 (0.8, 1.2) |  | 1.0 (0.8, 1.2) |  |
|  | 3 | 20.0 | 1.1 (0.9, 1.4) |  | 1.1 (0.9, 1.3) |  |
|  | 4 (Highest) | 19.9 | 1.1 (0.9, 1.3) |  | 1.0 (0.9, 1.2) |  |
| UPF-HFSS-UK 2018 | per 10% increase | - | 1.05 (1.00, 1.11) | - | 1.02 (0.97, 1.08) | - |
|  | 1 (Lowest) | 18.0 | Reference | 0.1 | Reference | 0.5 |
|  | 2 | 17.2 | 1.0 (0.8, 1.1) |  | 0.9 (0.8, 1.1) |  |
|  | 3 | 19.4 | 1.1 (0.9, 1.3) |  | 1.0 (0.8, 1.2) |  |
|  | 4 (Highest) | 20.4 | 1.1 (0.9, 1.4) |  | 1.0 (0.9, 1.2) |  |
| UPF-HFSS-PAHO | per 10% increase | - | 1.11 (1.05, 1.17)*** | - | 1.07 (1.01, 1.13)* | - |
|  | 1 (Lowest) | 16.9 | Reference | <0.001 | Reference | 0.047 |
|  | 2 | 17.2 | 1.0 (0.8, 1.2) |  | 1.0 (0.8, 1.2) |  |
|  | 3 | 18.4 | 1.1 (0.9, 1.3) |  | 1.0 (0.8, 1.2) |  |
|  | 4 (Highest) | 22.8 | 1.4 (1.1, 1.6)*** |  | 1.2 (1.0, 1.4) |  |

**^a^** Cox proportional hazards regression models were used to assess the associations between baseline dietary exposures of foods classified as both UPF and HFSS (% kcal/day) and incident obesity.

**^b^ Model 1 was unadjusted and included only the baseline dietary exposure.**

**^c^ Model 2** was adjusted for sex, ethnicity, birthweight, baseline moderate-to-vigorous physical activity, maternal pre-pregnancy BMI, maternal marital status, maternal highest educational attainment, and the Index of Multiple Deprivation 2004.

^d^ P-value < 0.05, ** P-value < 0.01, *** P-value < 0.001

^e^ P value for trend across quartiles of consumption

**Abbreviations:** ALSPAC, Avon Longitudinal Study of Parents and Children; CI, confidence interval; g, grams; % kcal/day, percentage of total daily energy intake (kcal/day) contributed by the dietary exposure of interest; UPF-HFSS-UK, ultra-processed foods classified as high in fat, salt, and sugar according to the UK Food Standard Agency Nutrient Profile Model 2004-2005; UPF-HFSS-UK2018, ultra-processed foods classified as high in fat, salt, and sugar according to the UK Food Standard Agency Nutrient Profile Model 2018; UPF-HFSS-PAHO, ultra-processed foods classified as high in fat, salt, and sugar according to the Pan American Health Organization Nutrient Profile Model.

**Supplementary Table 7: Multivariable Cox regression analysis of the associations between baseline dietary measures derived from the UK Food Standards Agency Nutrient Profiling Models (% g/day) and incident obesity among children in the ALSPAC cohort.**

The Nutrient Profiling Models were applied to all food groups without exemption.

|  |  |  | Cox regression analysis^a^ | | | |
| --- | --- | --- | --- | --- | --- | --- |
| Baseline dietary exposures  (% g/day) | Consumption  quartile | Incidence  (per 1,000 person-years) | Model 1^b^ | | Model 2^c^ | |
|  |  |  | Hazard ratio^d^  (95% CI) | P for trend^e^ | Hazard ratio^d^  (95% CI) | P for trend^e^ |
| Obesity defined based on BMI | | | | | | |
| n for cases/non-cases = 1,262 / 6,230 | | | | | | |
| HFSS-UK | per 10% increase | - | 0.95 (0.91, 0.99)** | - | 0.94 (0.91, 0.99)** | - |
|  | 1 (Lowest) | 18.6 | Reference | 0.008 | Reference | 0.008 |
|  | 2 | 18.3 | 1.0 (0.8, 1.1) |  | 1.0 (0.8, 1.1) |  |
|  | 3 | 15.7 | 0.8 (0.7, 0.98)* |  | 0.8 (0.7, 0.98)* |  |
|  | 4 (Highest) | 15.6 | 0.8 (0.7, 0.98)* |  | 0.8 (0.7, 0.98)* |  |
| HFSS-UK2018 | per 10% increase | - | 0.99 (0.96, 1.03) | - | 0.97 (0.94, 1.01) | - |
|  | 1 (Lowest) | 16.9 | Reference | 0.9 | Reference | 0.3 |
|  | 2 | 17.3 | 1.0 (0.9, 1.2) |  | 1.0 (0.9, 1.2) |  |
|  | 3 | 16.1 | 0.9 (0.8, 1.1) |  | 0.9 (0.8, 1.1) |  |
|  | 4 (Highest) | 17.7 | 1.0 (0.9, 1.2) |  | 1.0 (0.8, 1.1)* |  |
| Obesity defined based on waist-to-height ratio | | | | | | |
| n for cases/non-cases = 1,902 / 5,382 | | | | | | |
| HFSS-UK | per 10% increase | - | 0.97 (0.94, 1.00) | - | 0.97 (0.94, 1.01) | - |
|  | 1 (Lowest) | 29.3 | Reference | 0.09 | Reference | 0.1 |
|  | 2 | 31.1 | 1.0 (0.9, 1.2) |  | 1.0 (0.9, 1.2) |  |
|  | 3 | 26.2 | 0.9 (0.8, 1.0)* |  | 0.9 (0.8, 1.0)* |  |
|  | 4 (Highest) | 27.8 | 0.9 (0.8, 1.1) |  | 1.0 (0.8, 1.1) |  |
| HFSS-UK2018 | per 10% increase | - | 1.01 (0.98, 1.04)* | - | 0.99 (0.96, 1.02) | - |
|  | 1 (Lowest) | 28.4 | Reference | 0.5 | Reference | 0.7 |
|  | 2 | 28.5 | 1.0 (0.9, 1.1) |  | 1.0 (0.9, 1.2) |  |
|  | 3 | 27.4 | 1.0 (0.8, 1.1) |  | 0.9 (0.8, 1.1) |  |
|  | 4 (Highest) | 30.1 | 1.1 (0.9, 1.2) |  | 1.0 (0.9, 1.1) |  |
| Obesity defined based on fat percentage | | | | | | |
| n for cases/non-cases = 808 / 5,150 | | | | | | |
| HFSS-UK | per 10% increase | - | 0.97 (0.93, 1.03) | - | 1.00 (0.95, 1.06) | - |
|  | 1 (Lowest) | 14.8 | Reference | 0.3 | Reference | 0.9 |
|  | 2 | 17.5 | 1.2 (1.0, 1.4) |  | 1.2 (1.0, 1.4) |  |
|  | 3 | 14.2 | 0.9 (0.8, 1.2) |  | 1.0 (0.8, 1.2) |  |
|  | 4 (Highest) | 14.4 | 1.0 (0.8, 1.2) |  | 1.1 (0.9, 1.3) |  |
| HFSS-UK2018 | per 10% increase | - | 1.01 (0.97, 1.06) | - | 1.01 (0.97, 1.06) | - |
|  | 1 (Lowest) | 14.6 | Reference | 0.6 | Reference | 0.9 |
|  | 2 | 14.9 | 1.0 (0.8, 1.2) |  | 1.1 (0.9, 1.3) |  |
|  | 3 | 16.1 | 1.1 (0.9, 1.3) |  | 1.1 (0.9, 1.3) |  |
|  | 4 (Highest) | 15.1 | 1.0 (0.8, 1.3) |  | 1.1 (0.9, 1.3) |  |
| Obesity defined based on fat mass index | | | | | | |
| n for cases/non-cases = 924 / 4,689 | | | | | | |
| HFSS-UK | per 10% increase | - | 0.95 (0.90, 1.00)* | - | 0.97 (0.93, 1.02) | - |
|  | 1 (Lowest) | 19.4 | Reference | 0.06 | Reference | 0.3 |
|  | 2 | 20.4 | 1.0 (0.9, 1.2) |  | 1.0 (0.9, 1.3) |  |
|  | 3 | 18.4 | 0.9 (0.8, 1.1) |  | 1.0 (0.8, 1.2) |  |
|  | 4 (Highest) | 16.8 | 0.9 (0.7, 1.0) |  | 0.9 (0.8, 1.1) |  |
| HFSS-UK2018 | per 10% increase | - | 1.01 (0.96, 1.05) | - | 1.00 (0.96, 1.05) | - |
|  | 1 (Lowest) | 18.2 | Reference | 0.4 | Reference | 0.4 |
|  | 2 | 18.0 | 1.0 (0.8, 1.2) |  | 1.0 (0.9, 1.2) |  |
|  | 3 | 19.6 | 1.1 (0.9, 1.3) |  | 1.1 (0.9, 1.3) |  |
|  | 4 (Highest) | 19.0 | 1.1 (0.9, 1.3) |  | 1.1 (0.9, 1.3) |  |

**^a^** Cox proportional hazards regression models were used to assess the associations between baseline dietary exposures and incident obesity. The percentage of daily food intake (g/day) across all food groups contributed by HFSS-UK (2004/05 model), and HFSS-UK (2018 model). Intakes at baseline were categorised into quartiles based on the percentage of total food and beverage intake (% g/day). Median (IQR) follow-up time (years): BMI-defined obesity, 10.0 (4.9, 16.3); waist-to-height ratio-defined obesity, 7.8 (4.3, 16.2); body fat percentage-defined obesity, 8.0 (4.3, 14.1); fat mass index-defined obesity, 7.9 (4.3, 14.0).

**^b^ Model 1 was unadjusted and included only the baseline dietary exposure.**

**^c^ Model 2** was adjusted for sex, ethnicity, birthweight, baseline moderate-to-vigorous physical activity, maternal pre-pregnancy BMI, maternal marital status, maternal highest educational attainment, and the Index of Multiple Deprivation 2004.

^d^ P-value < 0.05, ** P-value < 0.01, *** P-value < 0.001

^e^ P value for trend across quartiles of consumption

**Abbreviations:** ALSPAC, Avon Longitudinal Study of Parents and Children; HFSS food, foods high in fat, salt, and sugar; CI, confidence interval; g, grams; % g/day, percentage of total daily food and beverage intake (g/day) contributed by the dietary exposure of interest; HFSS-UK, foods classified as high in fat, salt, and sugar according to the UK Food Standard Agency Nutrient Profile Model 2004-2005; HFSS-UK2018, foods classified as high in fat, salt, and sugar according to the UK Food Standard Agency Nutrient Profile Model 2018.

**Supplementary Table 8: Multivariable Cox regression analysis of the associations between baseline dietary measures derived from the UK Food Standards Agency Nutrient Profiling Models (% kcal/day) and incident obesity among children in the ALSPAC cohort.**

The Nutrient Profiling Models were applied to all food groups without exemption.

|  |  |  | Cox regression analysis^a^ | | | |
| --- | --- | --- | --- | --- | --- | --- |
| Baseline dietary exposures  (% kcal/day) | Consumption  quartile | Incidence  (per 1,000 person-years) | Model 1^b^ | | Model 2^c^ | |
|  |  |  | Hazard ratio^d^  (95% CI) | P for trend^e^ | Hazard ratio  (95% CI) | P for trend^e^ |
| Obesity defined based on BMI | | | | | | |
| n for cases/non-cases = 1,262 / 6,230 | | | | | | |
| HFSS-UK | per 10% increase | - | 0.97 (0.93, 1.03) | - | 0.96 (0.91, 1.01) | - |
|  | 1 (Lowest) | 18.2 | Reference | 0.5 | Reference | 0.2 |
|  | 2 | 16.9 | 0.9 (0.8, 1.1) |  | 0.9 (0.8, 1.1) |  |
|  | 3 | 15.4 | 0.8 (0.7, 1.0)* |  | 0.8 (0.7, 1.0)* |  |
|  | 4 (Highest) | 17.6 | 1.0 (0.8, 1.1) |  | 0.9 (0.8, 1.1) |  |
| HFSS-UK 2018 | per 10% increase | - | 1.00 (0.95, 1.06) | - | 0.99 (0.93, 1.04) |  |
|  | 1 (Lowest) | 17.0 | Reference | 0.6 | Reference | 0.9 |
|  | 2 | 16.7 | 1.0 (0.8, 1.1) |  | 1.0 (0.8, 1.1) |  |
|  | 3 | 16.6 | 1.0 (0.8, 1.1) |  | 1.0 (0.8, 1.1) |  |
|  | 4 (Highest) | 17.8 | 1.0 (0.9, 1.2) |  | 1.0 (0.8, 1.2) |  |
| Obesity defined based on waist-to-height ratio | | | | | | |
| n for cases/non-cases = 1,902 / 5,382 | | | | | | |
| HFSS-UK | per 10% increase | - | 0.99 (0.94, 1.03) | - | 0.98 (0.94, 1.02) |  |
|  | 1 (Lowest) | 29.7 | Reference | 0.1 | Reference | 0.6 |
|  | 2 | 27.9 | 0.9 (0.8, 1.1) |  | 0.9 (0.8, 1.1) |  |
|  | 3 | 26.2 | 0.9 (0.8, 1.0)* |  | 0.9 (0.8, 1.0)* |  |
|  | 4 (Highest) | 30.6 | 1.0 (0.9, 1.2) |  | 1.0 (0.9, 1.1) |  |
| HFSS-UK 2018 | per 10% increase | - | 1.00 (0.95, 1.04) |  | 0.98 (0.94, 1.03) |  |
|  | 1 (Lowest) | 28.1 | Reference | 0.6 | Reference | 0.9 |
|  | 2 | 28.7 | 1.0 (0.9, 1.2) |  | 1.0 (0.9, 1.2) |  |
|  | 3 | 27.9 | 1.0 (0.9, 1.2) |  | 1.0 (0.9, 1.1) |  |
|  | 4 (Highest) | 29.7 | 1.1 (0.9, 1.2) |  | 1.0 (0.9, 1.2) |  |
| Obesity defined based on fat percentage | | | | | | |
| n for cases/non-cases = 808 / 5,150 | | | | | | |
| HFSS-UK | per 10% increase | - | 1.02 (0.96, 1.10) | - | 1.03 (0.97, 1.10) | - |
|  | 1 (Lowest) | 14.4 | Reference | 0.4 | Reference | 0.3 |
|  | 2 | 15.4 | 1.1 (0.9, 1.3) |  | 1.1 (0.9, 1.3) |  |
|  | 3 | 15.2 | 1.0 (0.9, 1.3) |  | 1.1 (0.9, 1.3) |  |
|  | 4 (Highest) | 15.9 | 1.1 (0.9, 1.3) |  | 1.1 (0.9, 1.4) |  |
| HFSS-UK 2018 | per 10% increase | - | 1.03 (0.96, 1.10) | - | 1.04 (0.96, 1.12) | - |
|  | 1 (Lowest) | 13.5 | Reference | 0.3 | Reference | 0.1 |
|  | 2 | 15.8 | 1.2 (1.0, 1.4) |  | 1.2 (1.0, 1.4) |  |
|  | 3 | 16.6 | 1.2 (1.0, 1.5)* |  | 1.3 (1.1, 1.6)* |  |
|  | 4 (Highest) | 15.0 | 1.1 (0.9, 1.4) |  | 1.1 (0.9, 1.4) |  |
| Obesity defined based on fat mass index | | | | | | |
| n for cases/non-cases = 924 / 4,689 | | | | | | |
| HFSS-UK | per 10% increase | - | 0.98 (0.93, 1.04) | - | 0.98 (0.93, 1.05) | - |
|  | 1 (Lowest) | 18.7 | Reference | 1.0 | Reference | 1.0 |
|  | 2 | 19.6 | 1.0 (0.9, 1.3) |  | 1.1 (0.9, 1.3) |  |
|  | 3 | 16.9 | 0.9 (0.7, 1.1) |  | 0.9 (0.8, 1.1) |  |
|  | 4 (Highest) | 19.5 | 1.0 (0.9, 1.3) |  | 1.1 (0.9, 1.3) |  |
| HFSS-UK 2018 | per 10% increase | - | 0.98 (0.93, 1.05) | - | 1.00 (0.94, 1.06) | - |
|  | 1 (Lowest) | 19.0 | Reference | 0.9 | Reference | 0.7 |
|  | 2 | 17.5 | 0.9 (0.8, 1.1) |  | 0.9 (0.8, 1.1) |  |
|  | 3 | 19.9 | 1.1 (0.9, 1.3) |  | 1.1 (0.9, 1.3) |  |
|  | 4 (Highest) | 18.4 | 1.0 (0.8, 1.2) |  | 1.0 (0.8, 1.2) |  |

**^a^** Cox proportional hazards regression models were used to assess the associations between baseline dietary exposures and incident obesity. The percentage of daily energy intake across all food groups contributed by HFSS-UK (2004/05 model) and HFSS-UK2018 (2018 model). Intakes at baseline were categorised into quartiles based on their distribution as a percentage of total energy intake. Median (IQR) follow-up time (years): BMI-defined obesity, 10.0 (4.9, 16.3); waist-to-height ratio-defined obesity, 7.8 (4.3, 16.2); body fat percentage-defined obesity, 8.0 (4.3, 14.1); fat mass index-defined obesity, 7.9 (4.3, 14.0).

**^b^ Model 1 was unadjusted and included only the baseline dietary exposure.**

**^c^ Model 2** was adjusted for sex, ethnicity, birthweight, baseline moderate-to-vigorous physical activity, maternal pre-pregnancy BMI, maternal marital status, maternal highest educational attainment, and the Index of Multiple Deprivation 2004.

^d^ P-value < 0.05, ** P-value < 0.01, *** P-value < 0.001

^e^ P value for trend across quartiles of consumption

**Abbreviations:** ALSPAC, Avon Longitudinal Study of Parents and Children; HFSS food, foods high in fat, salt, and sugar; CI, confidence interval; g, grams; %g/day, percentage of total daily food and beverage intake (g/day) contributed by the dietary exposure of interest; HFSS-UK, foods classified as high in fat, salt, and sugar according to the UK Food Standard Agency Nutrient Profile Model 2004-2005; HFSS-UK 2018, foods classified as high in fat, salt, and sugar according to the UK Food Standard Agency Nutrient Profile Model 2018.

**Supplementary Table 9.** **Complete-case Cox regression analysis of associations between ultra-processed food and HFSS consumption (% g/day) and obesity outcomes in the ALSPAC cohort (N = 5,098)**

|  |  |  | Cox regression analysis^a^ | | | |
| --- | --- | --- | --- | --- | --- | --- |
| Baseline dietary exposures  (% g/day) | Consumption  quartile | Incidence  (per 1,000 person-years) | Model 1^b^ | | Model 2^c^ | |
|  |  |  | Hazard ratio^d^  (95% CI) | P for trend^e^ | Hazard ratio  (95% CI) | P for trend^e^ |
| Obesity defined based on BMI | | | | | | |
| UPF | 1 (Lowest) | 13.4 | Reference | <0.001 | Reference | <0.001 |
|  | 2 | 14.5 | 1.1 (0.9, 1.3) |  | 1.0 (0.8, 1.2) |  |
|  | 3 | 17.1 | 1.3 (1.0, 1.5)* |  | 1.1 (0.9, 1.4) |  |
|  | 4 (Highest) | 22.4 | 1.6 (1.3, 1.9)*** |  | 1.4 (1.1, 1.6)** |  |
| HFSS-UK | 1 (Lowest) | 15.7 | Reference | 0.4 | Reference | 0.5 |
|  | 2 | 16.1 | 1.0 (0.9, 1.2) |  | 1.0 (0.8, 1.2) |  |
|  | 3 | 18.0 | 1.1 (0.9, 1.4) |  | 1.1 (0.9, 1.3) |  |
|  | 4 (Highest) | 16.4 | 1.0 (0.9, 1.3) |  | 1.0 (0.8, 1.3) |  |
| HFSS-UK 2018 | 1 (Lowest) | 14.8 | Reference | 0.002 | Reference | 0.049 |
|  | 2 | 15.5 | 1.0 (0.9, 1.3) |  | 1.0 (0.8, 1.2) |  |
|  | 3 | 16.1 | 1.1 (0.9, 1.3) |  | 1.0 (0.9, 1.3) |  |
|  | 4 (Highest) | 20.1 | 1.3 (1.1, 1.6)** |  | 1.2 (1.0, 1.5) |  |
| HFSS-PAHO | 1 (Lowest) | 13.6 | Reference | <0.001 | Reference | <0.001 |
|  | 2 | 14.0 | 1.0 (0.8, 1.2) |  | 1.0 (0.8, 1.2) |  |
|  | 3 | 17.4 | 1.3 (1.0, 1.5)* |  | 1.2 (1.0, 1.5)* |  |
|  | 4 (Highest) | 22.3 | 1.6 (1.3, 1.9)*** |  | 1.3 (1.1, 1.6)** |  |
| Obesity defined based on waist-to-height ratio | | | | | | |
| UPF | 1 (Lowest) | 24.0 | Reference | <0.001 | Reference | <0.001 |
|  | 2 | 24.2 | 1.0 (0.8, 1.2) |  | 1.0 (0.8, 1.1) |  |
|  | 3 | 29.8 | 1.2 (1.1, 1.4)** |  | 1.1 (1.0, 1.3) |  |
|  | 4 (Highest) | 36.3 | 1.5 (1.3, 1.7)*** |  | 1.3 (1.1, 1.5)** |  |
| HFSS-UK | 1 (Lowest) | 27.3 | Reference | 0.1 | Reference | 0.1 |
|  | 2 | 25.5 | 0.9 (0.8, 1.1) |  | 0.9 (0.8, 1.1) |  |
|  | 3 | 30.0 | 1.1 (0.9, 1.3) |  | 1.1 (0.9, 1.3) |  |
|  | 4 (Highest) | 29.9 | 1.1 (0.9, 1.3) |  | 1.1 (0.9, 1.3) |  |
| HFSS-UK 2018 | 1 (Lowest) | 25.9 | Reference | 0.002 | Reference | 0.04 |
|  | 2 | 26.7 | 1.0 (0.9, 1.2) |  | 1.0 (0.9, 1.2) |  |
|  | 3 | 27.8 | 1.1 (0.9, 1.3) |  | 1.1 (0.9, 1.3) |  |
|  | 4 (Highest) | 32.7 | 1.3 (1.1, 1.5)** |  | 1.2 (1.0, 1.3) |  |
| HFSS-PAHO | 1 (Lowest) | 23.8 | Reference | <0.001 | Reference | <0.001 |
|  | 2 | 24.5 | 1.0 (0.9, 1.2) |  | 1.0 (0.9, 1.2) |  |
|  | 3 | 29.6 | 1.2 (1.1, 1.4)** |  | 1.2 (1.0, 1.4)* |  |
|  | 4 (Highest) | 36.3 | 1.5 (1.3, 1.7)*** |  | 1.3 (1.1, 1.5)** |  |
| Obesity defined based on fat percentage | | | | | | |
| UPF | 1 (Lowest) | 12.4 | Reference | <0.001 | Reference | <0.001 |
|  | 2 | 12.7 | 1.0 (0.8, 1.3) |  | 1.0 (0.8, 1.3) |  |
|  | 3 | 17.0 | 1.4 (1.1, 1.7)** |  | 1.3 (1.0, 1.6)* |  |
|  | 4 (Highest) | 19.9 | 1.6 (1.3, 2.0)*** |  | 1.4 (1.1, 1.8)** |  |
| HFSS-UK | 1 (Lowest) | 13.7 | Reference | 0.047 | Reference | 0.02 |
|  | 2 | 13.9 | 1.0 (0.8, 1.3) |  | 1.0 (0.8, 1.3) |  |
|  | 3 | 16.7 | 1.2 (1.0, 1.5) |  | 1.2 (1.0, 1.5) |  |
|  | 4 (Highest) | 16.5 | 1.2 (1.0, 1.5) |  | 1.2 (1.0, 1.6) |  |
| HFSS-UK 2018 | 1 (Lowest) | 12.8 | Reference | <0.001 | Reference | 0.002 |
|  | 2 | 13.8 | 1.1 (0.9, 1.4) |  | 1.1 (0.9, 1.4) |  |
|  | 3 | 15.3 | 1.2 (1.0, 1.5) |  | 1.2 (0.9, 1.5) |  |
|  | 4 (Highest) | 19.4 | 1.5 (1.2, 1.9)*** |  | 1.4 (1.1, 1.8)** |  |
| HFSS-PAHO | 1 (Lowest) | 12.4 | Reference | <0.001 | Reference | <0.001 |
|  | 2 | 13.6 | 1.1 (0.9, 1.4) |  | 1.1 (0.9, 1.4) |  |
|  | 3 | 15.4 | 1.2 (1.0, 1.6) |  | 1.2 (1.0, 1.5) |  |
|  | 4 (Highest) | 20.4 | 1.6 (1.3, 2.0)*** |  | 1.5 (1.2, 1.8)** |  |
| Obesity defined based on fat mass index | | | | | | |
| UPF | 1 (Lowest) | 14.2 | Reference | <0.001 | Reference | <0.001 |
|  | 2 | 16.9 | 1.2 (1.0, 1.5) |  | 1.2 (1.0, 1.5) |  |
|  | 3 | 21.7 | 1.5 (1.2, 1.9)*** |  | 1.4 (1.2, 1.8)** |  |
|  | 4 (Highest) | 23.4 | 1.6 (1.3, 2.0)*** |  | 1.5 (1.2, 1.8)*** |  |
| HFSS-UK | 1 (Lowest) | 19.1 | Reference | 0.8 | Reference | 0.6 |
|  | 2 | 17.0 | 0.9 (0.7, 1.1) |  | 0.9 (0.7, 1.1) |  |
|  | 3 | 19.3 | 1.0 (0.8, 1.2) |  | 1.0 (0.8, 1.2) |  |
|  | 4 (Highest) | 19.1 | 1.0 (0.8, 1.2) |  | 1.0 (0.8, 1.3) |  |
| HFSS-UK 2018 | 1 (Lowest) | 15.8 | Reference | <0.001 | Reference | 0.004 |
|  | 2 | 17.5 | 1.1 (0.9, 1.4) |  | 1.1 (0.9, 1.4) |  |
|  | 3 | 19.0 | 1.2 (1.0, 1.5) |  | 1.2 (1.0, 1.5) |  |
|  | 4 (Highest) | 22.9 | 1.5 (1.2, 1.8)*** |  | 1.4 (1.1, 1.7)** |  |
| HFSS-PAHO | 1 (Lowest) | 15.0 | Reference | <0.001 | Reference | <0.001 |
|  | 2 | 16.7 | 1.1 (0.9, 1.4) |  | 1.1 (0.9, 1.4) |  |
|  | 3 | 19.9 | 1.3 (1.1, 1.7)** |  | 1.3 (1.1, 1.6)* |  |
|  | 4 (Highest) | 24.4 | 1.6 (1.3, 2.0)*** |  | 1.5 (1.2, 1.8)*** |  |

**^a^** Complete case analyses were conducting using Cox proportional hazards regression models to assess the associations between baseline dietary exposures and incident obesity, restricting the models to participants with no missing data for the variables included in the models, except for variables with pre-defined missing category. The percentage of daily food intake contributed by ultra-processed foods, HFSS-UK (2004/05 model), HFSS-UK (2018 model) and HFSS PAHO at baseline was categorised into quartiles based on their distribution as a percentage of total daily food and beverage intake (g/day).

**^b^ Model 1 was unadjusted and included only the baseline dietary exposure.**

**^c^ Model 2** was adjusted for sex, ethnicity, birthweight, baseline moderate-to-vigorous physical activity, maternal pre-pregnancy BMI, maternal marital status, maternal highest educational attainment, and the Index of Multiple Deprivation 2004.

^d^ P-value < 0.05, ** P-value < 0.01, *** P-value < 0.001

^e^ P value for trend across quartiles of consumption

**Abbreviations:** ALSPAC, Avon Longitudinal Study of Parents and Children; UPF, ultra-processed foods; HFSS food, foods high in fat, salt, and sugar; CI, confidence interval; g, grams; %g/day, percentage of total daily food and beverage intake (g/day) contributed by the dietary exposure of interest; HFSS-UK, foods classified as high in fat, salt, and sugar according to the UK Food Standard Agency Nutrient Profile Model 2004-2005; HFSS-PAHO, foods classified as high in fat, salt, and sugar according to the Pan American Health Organization Nutrient Profile Model; HFSS-UK2018, foods classified as high in fat, salt, and sugar according to the UK Food Standard Agency Nutrient Profile Model 2018.

**Supplementary Table 10. Complete-case Cox regression analysis of the associations between ultra-processed food and HFSS consumption (% kcal/day) and obesity outcomes in the ALSPAC cohort (N = 5,098)**

|  |  |  | Cox regression analysis^a^ | | | |
| --- | --- | --- | --- | --- | --- | --- |
| Baseline dietary exposures  (% kcal/day) | Consumption  quartile | Incidence  (per 1,000 person-years) | Model 1^b^ | | Model 2^c^ | |
|  |  |  | Hazard ratio^d^  (95% CI) | P for trend^e^ | Hazard ratio  (95% CI) | P for trend^e^ |
| Obesity defined based on BMI | | | | | | |
| UPF | 1 (Lowest) | 14.2 | Reference | <0.001 | Reference | 0.02 |
|  | 2 | 14.8 | 1.0 (0.9, 1.3) |  | 1.0 (0.8, 1.2) |  |
|  | 3 | 17.6 | 1.2 (1.0, 1.5)* |  | 1.2 (1.0, 1.4) |  |
|  | 4 (Highest) | 20.2 | 1.4 (1.2, 1.7)*** |  | 1.2 (1.0, 1.5) |  |
| HFSS-UK | 1 (Lowest) | 14.9 | Reference | 0.3 | Reference | 0.9 |
|  | 2 | 16.8 | 1.1 (0.9, 1.4) |  | 1.1 (0.9, 1.3) |  |
|  | 3 | 18.1 | 1.2 (1.0, 1.5)* |  | 1.1 (0.9, 1.4) |  |
|  | 4 (Highest) | 16.4 | 1.1 (0.9, 1.3) |  | 1.0 (0.8, 1.2) |  |
| HFSS-UK 2018 | 1 (Lowest) | 14.6 | Reference | 0.01 | Reference | 0.1 |
|  | 2 | 15.8 | 1.1 (0.9, 1.3) |  | 1.0 (0.9, 1.3) |  |
|  | 3 | 17.8 | 1.2 (1.0, 1.5)* |  | 1.2 (1.0, 1.4) |  |
|  | 4 (Highest) | 18.2 | 1.2 (1.0, 1.5)* |  | 1.1 (0.9, 1.4) |  |
| HFSS-PAHO | 1 (Lowest) | 13.5 | Reference | <0.001 | Reference | 0.01 |
|  | 2 | 16.0 | 1.2 (1.0, 1.4) |  | 1.1 (0.9, 1.3) |  |
|  | 3 | 17.1 | 1.2 (1.0, 1.5)* |  | 1.2 (1.0, 1.5)* |  |
|  | 4 (Highest) | 20.0 | 1.5 (1.2, 1.8)*** |  | 1.3 (1.0, 1.5)* |  |
| Obesity defined by waist-to-height ratio | | | | | | |
| UPF | 1 (Lowest) | 26.4 | Reference | <0.001 | Reference | 0.01 |
|  | 2 | 23.2 | 0.9 (0.8, 1.0) |  | 0.9 (0.7, 1.0) |  |
|  | 3 | 29.7 | 1.1 (1.0, 1.3) |  | 1.1 (0.9, 1.3) |  |
|  | 4 (Highest) | 34.2 | 1.3 (1.1, 1.5)*** |  | 1.1 (1.0, 1.3) |  |
| HFSS-UK | 1 (Lowest) | 26.4 | Reference | 0.1 | Reference | 0.4 |
|  | 2 | 26.7 | 1.0 (0.9, 1.2) |  | 1.0 (0.8, 1.2) |  |
|  | 3 | 30.7 | 1.2 (1.0, 1.4)* |  | 1.1 (1.0, 1.3) |  |
|  | 4 (Highest) | 28.9 | 1.1 (0.9, 1.3) |  | 1.0 (0.9, 1.2) |  |
| HFSS-UK 2018 | 1 (Lowest) | 26.1 | Reference | 0.007 | Reference | 0.1 |
|  | 2 | 26.5 | 1.0 (0.9, 1.2) |  | 1.0 (0.9, 1.2) |  |
|  | 3 | 28.6 | 1.1 (0.9, 1.3) |  | 1.1 (0.9, 1.3) |  |
|  | 4 (Highest) | 31.8 | 1.2 (1.1, 1.4)* |  | 1.1 (1.0, 1.3) |  |
| HFSS-PAHO | 1 (Lowest) | 24.5 | Reference | <0.001 | Reference | 0.003 |
|  | 2 | 26.3 | 1.1 (0.9, 1.3) |  | 1.0 (0.9, 1.2) |  |
|  | 3 | 29.0 | 1.2 (1.0, 1.4)* |  | 1.2 (1.0, 1.3) |  |
|  | 4 (Highest) | 33.4 | 1.4 (1.2, 1.6)*** |  | 1.2 (1.1, 1.4)** |  |
| Obesity defined by fat percentage | | | | | | |
| UPF | 1 (Lowest) | 13.2 | Reference | <0.001 | Reference | 0.03 |
|  | 2 | 13.5 | 1.0 (0.8, 1.3) |  | 1.0 (0.8, 1.2) |  |
|  | 3 | 14.9 | 1.1 (0.9, 1.4) |  | 1.1 (0.9, 1.3) |  |
|  | 4 (Highest) | 19.8 | 1.5 (1.2, 1.9)*** |  | 1.3 (1.0, 1.6)* |  |
| HFSS-UK | 1 (Lowest) | 13.5 | Reference | 0.03 | Reference | 0.1 |
|  | 2 | 13.5 | 1.0 (0.8, 1.3) |  | 1.0 (0.8, 1.2) |  |
|  | 3 | 17.6 | 1.3 (1.1, 1.6)* |  | 1.2 (1.0, 1.5) |  |
|  | 4 (Highest) | 16.2 | 1.2 (0.9, 1.5) |  | 1.1 (0.9, 1.4) |  |
| HFSS-UK 2018 | 1 (Lowest) | 12.4 | Reference | <0.001 | Reference | 0.004 |
|  | 2 | 14.7 | 1.2 (0.9, 1.5) |  | 1.2 (0.9, 1.5) |  |
|  | 3 | 15.8 | 1.3 (1.0, 1.6)* |  | 1.3 (1.0, 1.6) |  |
|  | 4 (Highest) | 18.2 | 1.5 (1.2, 1.8)*** |  | 1.4 (1.1, 1.8)** |  |
| HFSS-PAHO | 1 (Lowest) | 12.8 | Reference | <0.001 | Reference | 0.003 |
|  | 2 | 13.3 | 1.0 (0.8, 1.3) |  | 1.0 (0.8, 1.2) |  |
|  | 3 | 15.8 | 1.3 (1.0, 1.6) |  | 1.2 (1.0, 1.5) |  |
|  | 4 (Highest) | 19.4 | 1.5 (1.2, 1.9)*** |  | 1.3 (1.1, 1.6)* |  |
| Obesity defined by fat mass index | | | | | | |
| UPF | 1 (Lowest) | 16.4 | Reference | 0.002 | Reference | 0.1 |
|  | 2 | 17.7 | 1.1 (0.9, 1.3) |  | 1.0 (0.8, 1.3) |  |
|  | 3 | 17.8 | 1.1 (0.9, 1.4) |  | 1.0 (0.8, 1.3) |  |
|  | 4 (Highest) | 23.2 | 1.4 (1.2, 1.7)*** |  | 1.2 (1.0, 1.5) |  |
| HFSS-UK | 1 (Lowest) | 18.6 | Reference | 0.6 | Reference | 0.8 |
|  | 2 | 16.3 | 0.9 (0.7, 1.1) |  | 0.8 (0.7, 1.0) |  |
|  | 3 | 21.5 | 1.2 (1.0, 1.4) |  | 1.1 (0.9, 1.3) |  |
|  | 4 (Highest) | 18.0 | 1.0 (0.8, 1.2) |  | 0.9 (0.7, 1.1) |  |
| HFSS-UK 2018 | 1 (Lowest) | 17.2 | Reference | 0.1 | Reference | 0.3 |
|  | 2 | 18.2 | 1.1 (0.9, 1.3) |  | 1.1 (0.9, 1.3) |  |
|  | 3 | 19.0 | 1.1 (0.9, 1.4) |  | 1.1 (0.9, 1.3) |  |
|  | 4 (Highest) | 20.2 | 1.2 (0.9, 1.4) |  | 1.1 (0.9, 1.4) |  |
| HFSS-PAHO | 1 (Lowest) | 16.4 | Reference | <0.001 | Reference | 0.03 |
|  | 2 | 16.8 | 1.0 (0.8, 1.3) |  | 1.0 (0.8, 1.2) |  |
|  | 3 | 18.9 | 1.2 (1.0, 1.5) |  | 1.1 (0.9, 1.4) |  |
|  | 4 (Highest) | 22.9 | 1.4 (1.1, 1.7)** |  | 1.2 (1.0, 1.5) |  |

**^a^** Complete case analyses were conducting using Cox proportional hazards regression models to assess the associations between baseline dietary exposures and incident obesity, restricting the models to participants with no missing data for the variables included in the models, except for variables with pre-defined missing category. The percentage of daily food intake contributed by ultra-processed foods, HFSS-UK (2004/05 model), HFSS-UK (2018 model) and HFSS PAHO at baseline was categorised into quartiles based on their distribution as a percentage of total energy intake.

**^b^ Model 1 was unadjusted and included only the baseline dietary exposure.**

**^c^ Model 2** was adjusted for sex, ethnicity, birthweight, baseline moderate-to-vigorous physical activity, maternal pre-pregnancy BMI, maternal marital status, maternal highest educational attainment, and the Index of Multiple Deprivation 2004.

^d^ P-value < 0.05, ** P-value < 0.01, *** P-value < 0.001

^e^ P value for trend across quartiles of consumption

**Abbreviations:** ALSPAC, Avon Longitudinal Study of Parents and Children; UPF, ultra-processed foods; HFSS food, foods high in fat, salt, and sugar; CI, confidence interval; kcal, kilocalories; %g/day, percentage of total daily energy intake (kcal/day) contributed by the dietary exposure of interest; HFSS-UK, foods classified as high in fat, salt, and sugar according to the UK Food Standard Agency Nutrient Profile Model 2004-2005; HFSS-PAHO, foods classified as high in fat, salt, and sugar according to the Pan American Health Organization Nutrient Profile Model; HFSS-UK2018, foods classified as high in fat, salt, and sugar according to the UK Food Standard Agency Nutrient Profile Model 2018.

**Supplementary Table 11. Cox regression analysis of the association between UPF consumption (% g/day) and obesity outcomes, with additional adjustment for total energy intake, saturated fat, total sugar, sodium, and fibre**

| UPF consumption quartiles | Model 1^a^ | | Model 2^b^ | |
| --- | --- | --- | --- | --- |
|  | Hazard ratio (95% CI)^c^ | P for trend^d^ | Hazard ratio (95% CI)^c^ | P for trend^d^ |
| Obesity defined by BMI | | | | |
| per 10% increase | 1.09 (1.05, 1.13)*** | - | 1.07 (1.03, 1.11)*** | - |
| 1 (Lowest) | Reference | <0.001 | Reference | 0.002 |
| 2 | 1.0 (0.9, 1.2) |  | 1.0 (0.9, 1.2) |  |
| 3 | 1.1 (0.9, 1.3) |  | 1.1 (0.9, 1.3) |  |
| 4 (Highest) | 1.4 (1.2, 1.6)*** |  | 1.3 (1.1, 1.5)** |  |
| Obesity defined by waist-to-height ratio | | | | |
| per 10% increase | 1.07 (1.04, 1.10)*** | - | 1.07 (1.03, 1.10)*** | - |
| 1 (Lowest) | Reference | <0.001 | Reference | <0.001 |
| 2 | 1.0 (0.9, 1.1) |  | 1.0 (0.9, 1.1) |  |
| 3 | 1.1 (1.0, 1.3) |  | 1.1 (1.0, 1.3) |  |
| 4 (Highest) | 1.3 (1.1, 1.5)*** |  | 1.3 (1.1, 1.4)*** |  |
| Obesity defined by fat percentage | | | | |
| per 10% increase | 1.10 (1.05, 1.15)*** | - | 1.09 (1.04, 1.14)*** | - |
| 1 (Lowest) | Reference | <0.001 | Reference | 0.001 |
| 2 | 1.1 (0.9, 1.3) |  | 1.1 (0.9, 1.3) |  |
| 3 | 1.3 (1.0, 1.6)* |  | 1.2 (1.0, 1.5)* |  |
| 4 (Highest) | 1.4 (1.2, 1.7)*** |  | 1.4 (1.1, 1.7)** |  |
| Obesity defined by fat mass index | | | | |
| per 10% increase | 1.09 (1.04, 1.13)*** | - | 1.08 (1.04, 1.13)*** | - |
| 1 (Lowest) | Reference | <0.001 | Reference | <0.001 |
| 2 | 1.1 (0.9, 1.3) |  | 1.1 (0.9, 1.3) |  |
| 3 | 1.3 (1.1, 1.6)** |  | 1.3 (1.1, 1.6)** |  |
| 4 (Highest) | 1.4 (1.2, 1.7)*** |  | 1.4 (1.1, 1.7)** |  |

**Note:** Associations between dietary exposures and incident obesity were estimated using Cox regression models adjusted for sex, ethnicity, birthweight, baseline moderate-to-vigorous physical activity, maternal pre-pregnancy BMI, maternal marital status, maternal education, and Index of Multiple Deprivation.

^a^ Model 1: additionally adjusted for baseline total energy intake.

^b^ Model 2: additionally adjusted for baseline intakes of saturated fat, total sugar, sodium and fibre.

^c^ P-value < 0.05, ** P-value < 0.01, *** P-value < 0.001

^d^ P value for trend across quartiles of consumption

**Abbreviations:** UPF, ultra-processed foods; g, grams; %g/day, percentage of total daily food and beverage intake (g/day) contributed by the exposure of interest; CI, confidence interval

**Supplementary Table 12. Cox regression analysis of the association between UPF consumption (% kcal/day) and obesity outcomes, with additional adjustment for total energy intake, saturated fat, total sugar, sodium, and fibre**

| UPF consumption quartiles | Model 1^a^ | | Model 2^b^ | |
| --- | --- | --- | --- | --- |
|  | Hazard ratio (95% CI)^c^ | P for trend^d^ | Hazard ratio (95% CI)^c^ | P for trend^d^ |
| Obesity defined by BMI | | | | |
| per 10% increase | 1.08 (1.03, 1.13)** | - | 1.05 (1.000, 1.11)* | - |
| 1 | Reference | 0.003 | Reference | 0.07 |
| 2 | 1.0 (0.8, 1.2) |  | 1.0 (0.8, 1.1) |  |
| 3 | 1.2 (1.0, 1.4) |  | 1.1 (0.9, 1.3) |  |
| 4 | 1.2 (1.0, 1.4)* |  | 1.1 (1.0, 1.3) |  |
| Obesity defined by waist-to-height ratio | | | | |
| per 10% increase | 1.05 (1.01, 1.09)* | - | 1.04 (1.001, 1.09)* | - |
| 1 | Reference | 0.007 | Reference | 0.03 |
| 2 | 0.9 (0.8, 1.1) |  | 0.9 (0.8, 1.1) |  |
| 3 | 1.1 (1.0, 1.2) |  | 1.1 (0.9, 1.2) |  |
| 4 | 1.1 (1.0, 1.3)* |  | 1.1 (1.0, 1.3) |  |
| Obesity defined by fat percentage | | | | |
| per 10% increase | 1.10 (1.04, 1.17)** | - | 1.09 (1.02, 1.16)** | - |
| 1 | Reference | 0.003 | Reference | 0.01 |
| 2 | 1.0 (0.8, 1.2) |  | 1.0 (0.8, 1.2) |  |
| 3 | 1.1 (0.9, 1.4) |  | 1.1 (0.9, 1.3) |  |
| 4 | 1.3 (1.1, 1.6)** |  | 1.3 (1.0, 1.5)* |  |
| Obesity defined by fat mass index | | | | |
| per 10% increase | 1.06 (1.01, 1.13)* | - | 1.06 (1.00, 1.12) | - |
| 1 | Reference | 0.04 | Reference | 0.10 |
| 2 | 1.0 (0.8, 1.2) |  | 1.0 (0.8, 1.1) |  |
| 3 | 1.0 (0.8, 1.2) |  | 1.0 (0.8, 1.2) |  |
| 4 | 1.2 (1.0, 1.4) |  | 1.2 (1.0, 1.4) |  |

**Note:** Associations between dietary exposures and incident obesity were estimated using Cox regression models adjusted for sex, ethnicity, birthweight, baseline moderate-to-vigorous physical activity, maternal pre-pregnancy BMI, maternal marital status, maternal education, and Index of Multiple Deprivation.

^a^Model 1: additionally adjusted for baseline total energy intake.

^b^Model 2: additionally adjusted for baseline intakes of saturated fat, total sugar, sodium and fibre.

^c^ P-value < 0.05, ** P-value < 0.01, *** P-value < 0.001

^d^ P value for trend across quartiles of consumption

**Abbreviations:** UPF, ultra-processed foods; kcal, kilocalories; %kcal/day, percentage of total daily energy intake (kcal/day) contributed by the exposure of interest; CI, confidence interval

**Supplementary Figure 1.** **Overlap between foods high in fat, sugar and salt (HFSS) and processed and ultra-processed foods (Nova groups 3 and 4) consumed at baseline among study participants.**

**Figure 1.1.** Overlap using between HFSS-UK, HFSS-PAHO, and UPF.

A. Number of food items; B. Contribution of total daily food intake by weight (% g/day); C. Contribution of total daily energy intake (% kcal/day).

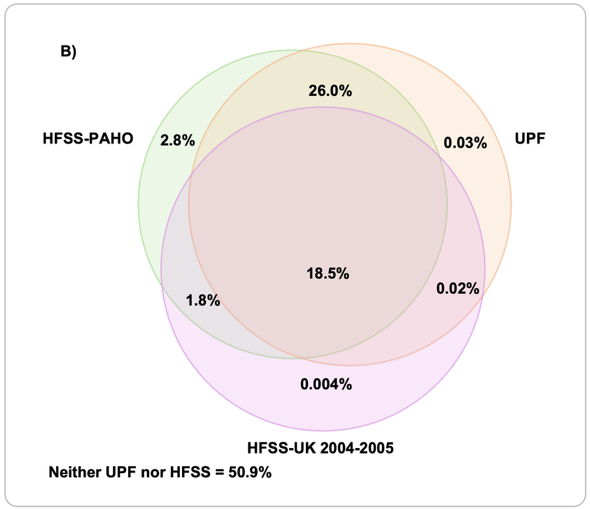

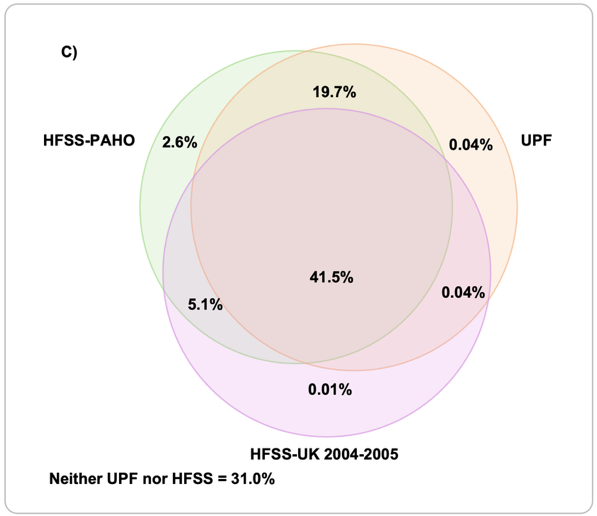

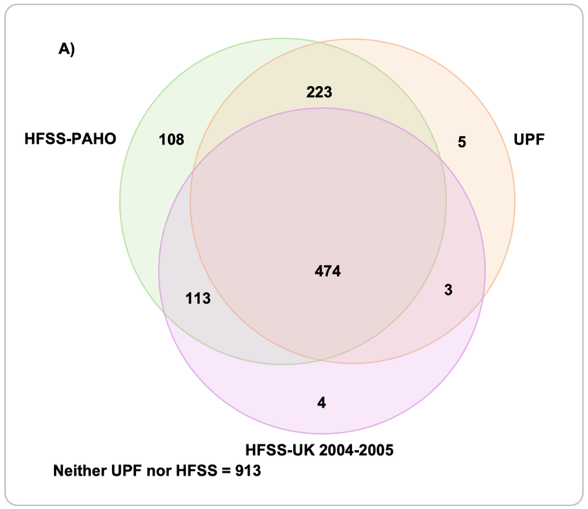

**Figure 1.2.** Overlap using between HFSS-UK 2018, HFSS-PAHO, and UPF.

A. Number of food items; B. Contribution of total daily food intake by weight (% g/day); C. Contribution of total daily energy intake (% kcal/day).

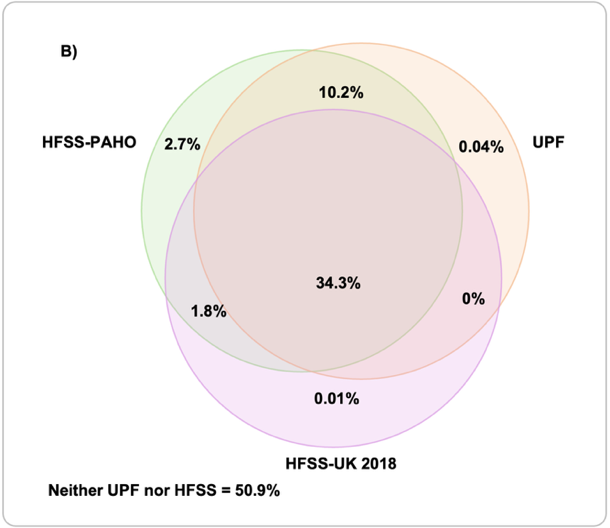

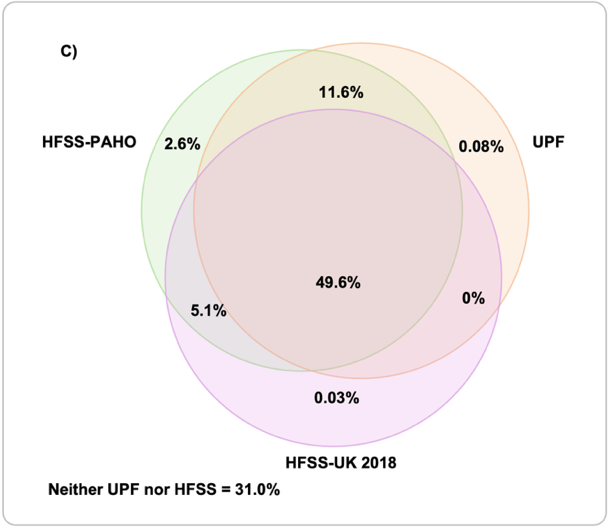

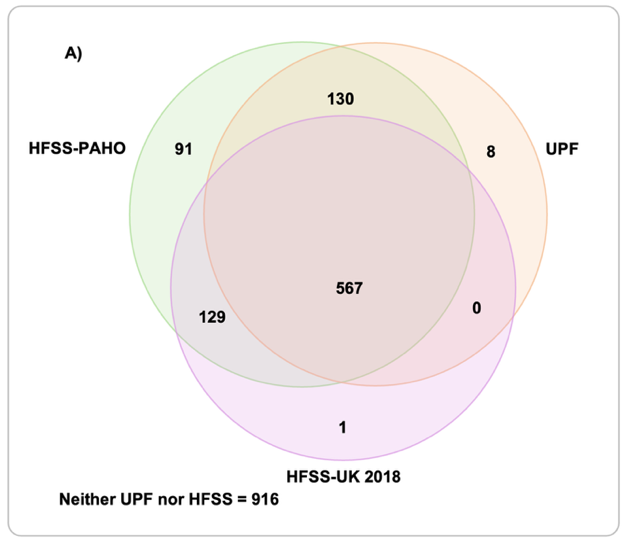

**Note:**

**Abbreviations:** UPF, ultra-processed foods; HFSS foods, foods high in fat, salt and sugar; HFSS-UK, foods high in fat, salt, and sugar classified according to the UK Food Standards Agency Nutrient Profile Model 2004-2005; HFSS-UK, foods high in fat, salt, and sugar classified according to the UK Food Standards Agency Nutrient Profile Model 2018; HFSS-PAHO, foods high in fat, salt, and sugar classified according to the Pan American Health Organization Nutrient Profile Model; g, grams; % g/day, percentage of total daily food and beverage intake (g/ day) contributed by the exposure of interest; kcal, kilocalories; %kcal/day, percentage of total daily energy intake (kcal/day) contributed by the exposure of interest.

**Supplementary Figure 2. Distribution of children across HFSS food consumption quartiles within UPF consumption quartiles (% g/day), according to the UK Nutrient Profiling Model (HFSS-UK) and the Pan American Health Organization Nutrient Profile Model (HFSS-PAHO)**

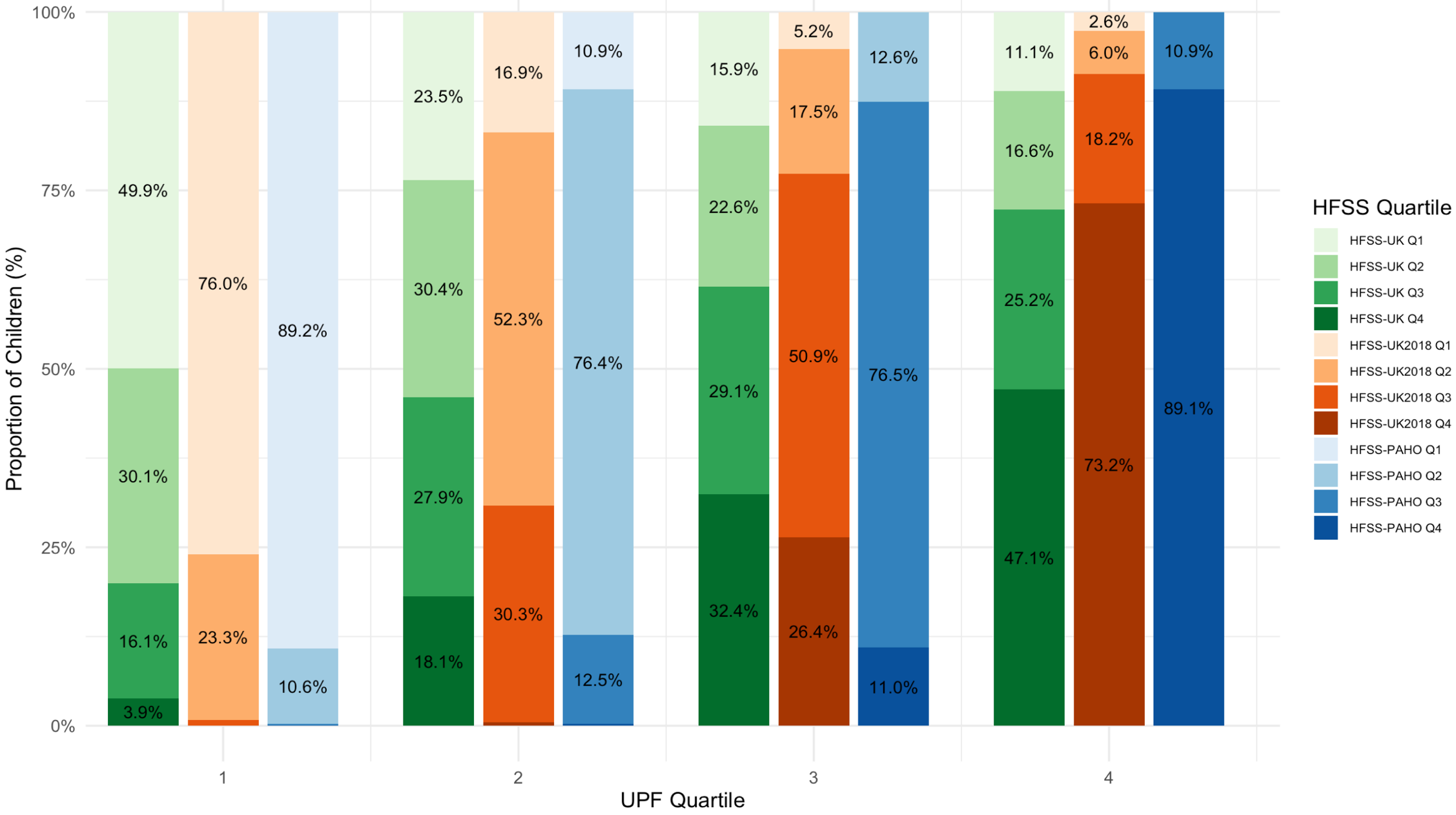

**Abbreviations:** UPF, ultra-processed foods; HFSS food, foods high in fat, salt, and sugar; % g/day, percentage of total daily food and beverage intake (g/day) contributed by the exposure of interest; HFSS-UK, foods high in fat, salt, and sugar classified according to the UK Food Standards Agency Nutrient Profile Model 2004-2005; HFSS-UK, foods high in fat, salt, and sugar classified according to the UK Food Standards Agency Nutrient Profile Model 2018; HFSS-PAHO, foods high in fat, salt, and sugar classified according to the Pan American Health Organization Nutrient Profile Model; Q, quartile.

**Note:** Percentages are not displayed for bars representing very small proportions. The proportions were: HFSS-UK2018 quartile 3 within UPF quartile 1 (0.007%); HFSS-PAHO quartile 3 within UPF quartile 1 (0.002%), HFSS-UK2018 quartile 4 within UPF quartile 2 (0.005%), HFSS-PAHO quartile 4 within UPF quartile 2 (0.003%).

**Supplementary Figure 3. Distribution of children across HFSS food consumption quartiles within UPF consumption quartiles (% kcal/day), according to the UK Nutrient Profiling Model (HFSS-UK) and the Pan American Health Organization Nutrient Profile Model (HFSS-PAHO)**

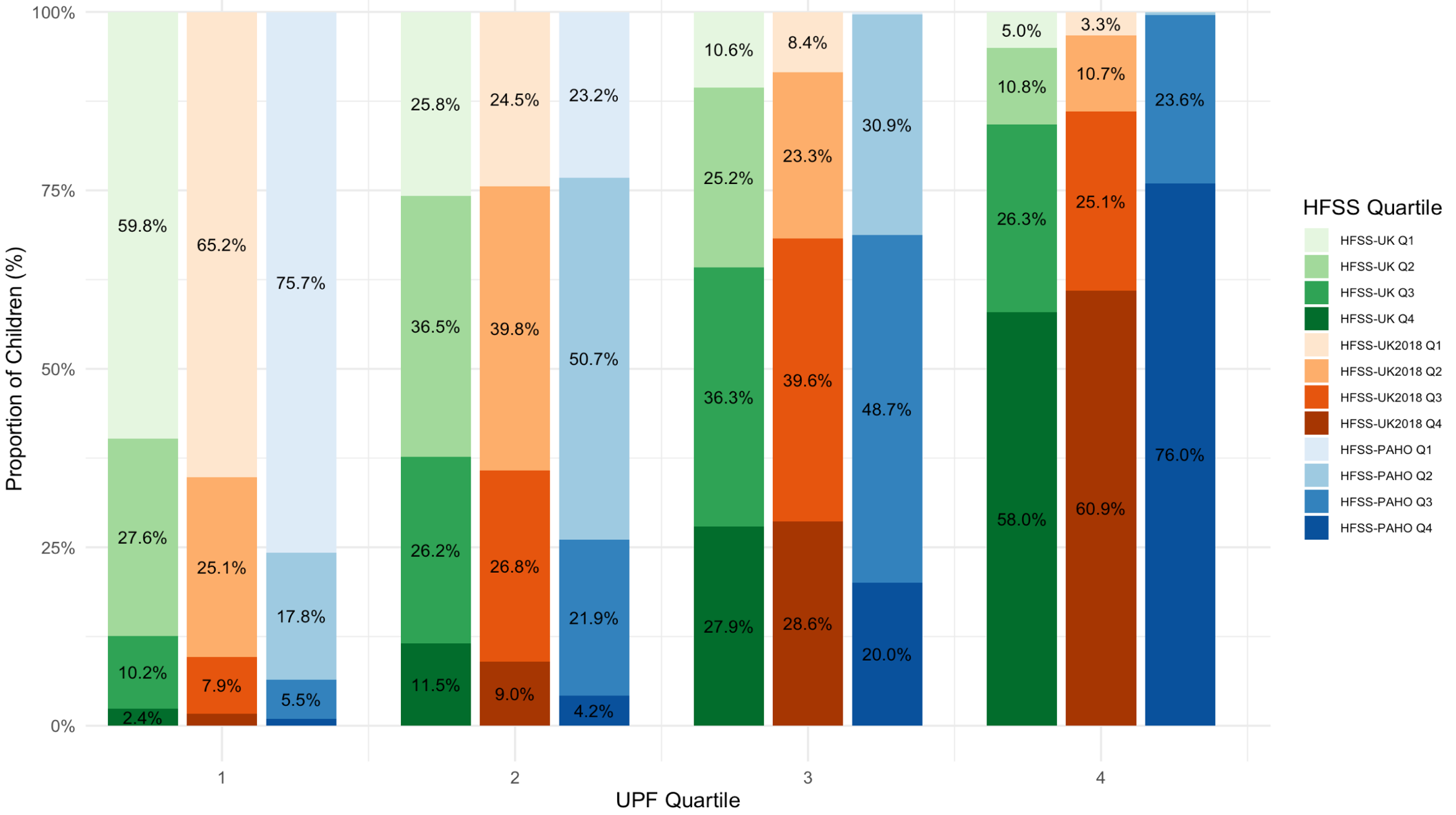

**Abbreviations:** UPF, ultra-processed foods; HFSS food, foods high in fat, salt, and sugar; kcal, kilocalories; %kcal/day, percentage of total daily energy intake (kcal/day) contributed by the exposure of interest; HFSS-UK, foods high in fat, salt, and sugar classified according to the UK Food Standards Agency Nutrient Profile Model; HFSS-PAHO, foods high in fat, salt, and sugar classified according to the Pan American Health Organization Nutrient Profile Model.

**Note:** Percentages are not displayed for bars representing very small proportions. The proportions were: HFSS-UK2018 quartile 3 within UPF quartile 1 (0.1%); HFSS-PAHO quartile 4 within UPF quartile 1 (0.01%), HFSS-PAHO quartile 1 within UPF quartile 3 (0.04), HFSS-PAHO quartile 2 within UPF quartile 4 (0.004).

**Supplementary Figure 4. Kaplan-Meier estimates of cumulative incidence of waist-to-height-ratio-defined obesity according to quartiles of baseline dietary exposure (% g/day)**

A. Ultra-processed food consumption (quartiles); B. HFSS-UK consumption (quartiles); C. HFSS-PAHO consumption (quartiles); D. HFSS-UK 2018 consumption (quartiles).

**B**

**A**

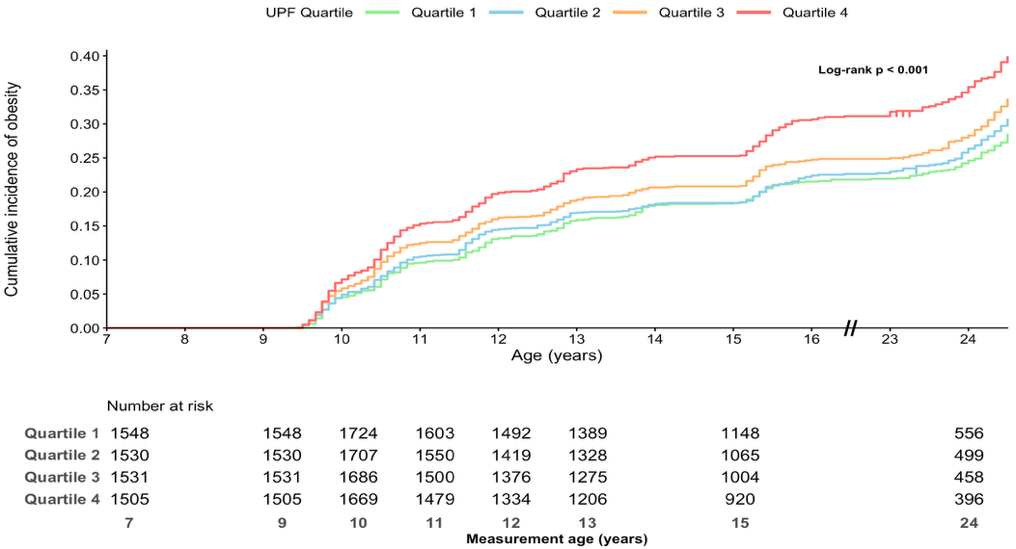

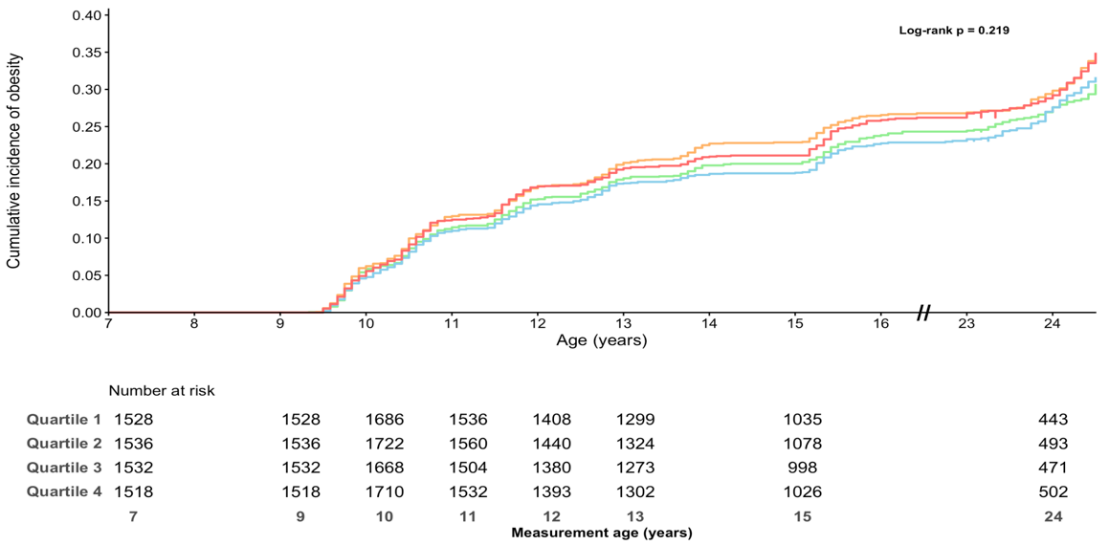

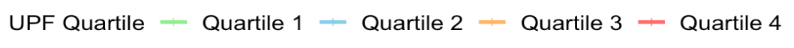

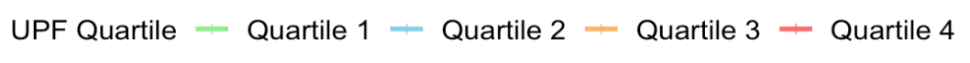

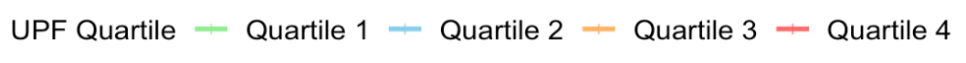

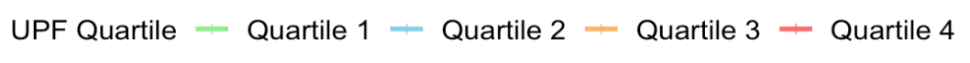

**D**

**C**

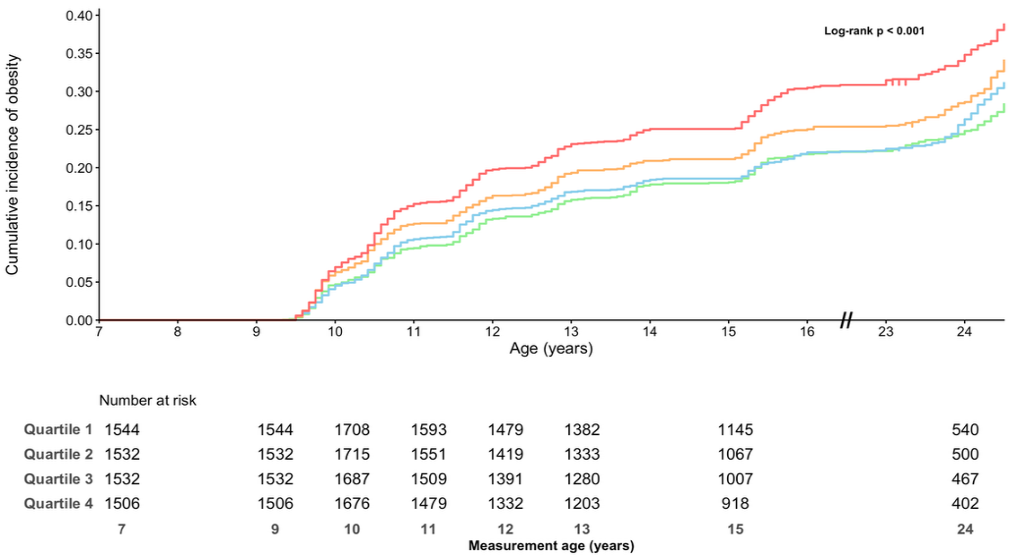

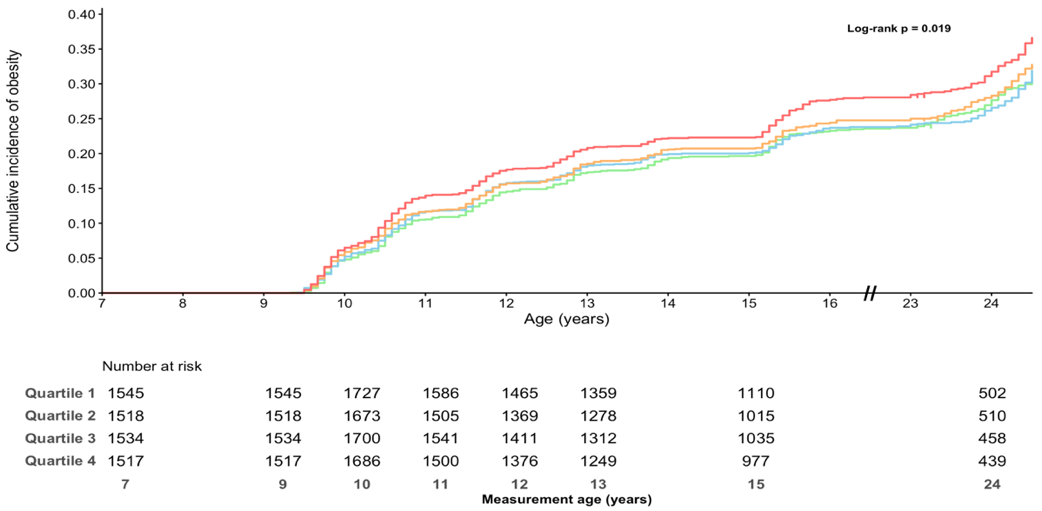

**Note: //** indicates an axis break. Ages 20–22 years were omitted from the x-axis due to a few incident obesity events during this period.

Curves represent 1 - Kaplan–Meier estimates of obesity-free survival (cumulative incidence of BMI-defined obesity). P values were calculated using the log-rank test. Curves are plotted against participants’ actual age at clinical assessment. Numbers at risk represent participants with a valid obesity assessment at each scheduled clinic visit who had not yet developed obesity, actual age at assessment may differ slightly from the scheduled visit age shown on the x-axis.

**Abbreviations:** UPF, ultra-processed foods; HFSS food, foods high in fat, salt, and sugar; g, grams; % g/day, percentage of total daily food and beverage intake (g/day) contributed by the exposure of interest; HFSS-UK, foods classified as high in fat, salt, and sugar according to the UK Food Standards Agency Nutrient Profile Model 2004-2005; HFSS-UK, foods classified as high in fat, salt, and sugar according to the UK Food Standards Agency Nutrient Profile Model 2018; HFSS-PAHO, foods classified as high in fat, salt, and sugar according to the Pan American Health Organization Nutrient Profile Model

**Supplementary Figure 5. Kaplan-Meier estimates of cumulative incidence of body fat percentage-defined obesity according to quartiles of baseline dietary exposure (% g/day)**

A. Ultra-processed food consumption (quartiles); B. HFSS-UK consumption (quartiles); C. HFSS-PAHO consumption (quartiles); D. HFSS-UK 2018 consumption (quartiles).

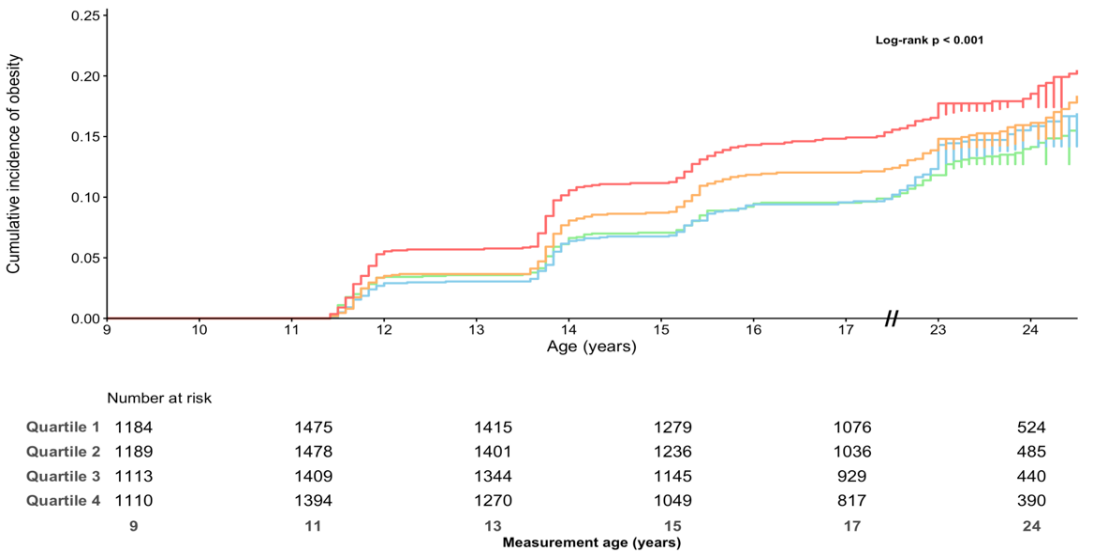

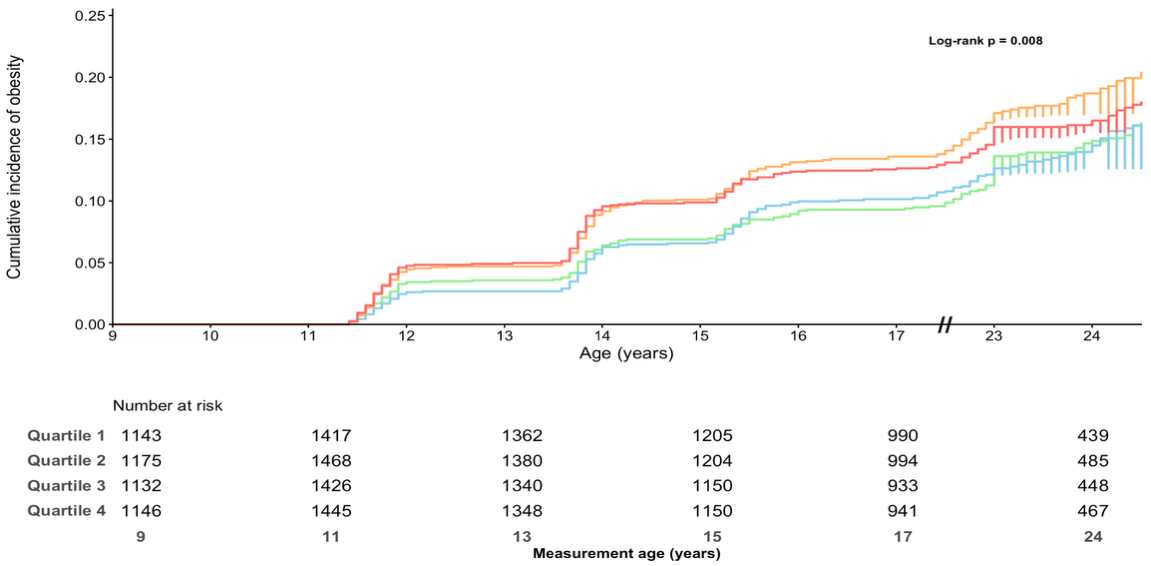

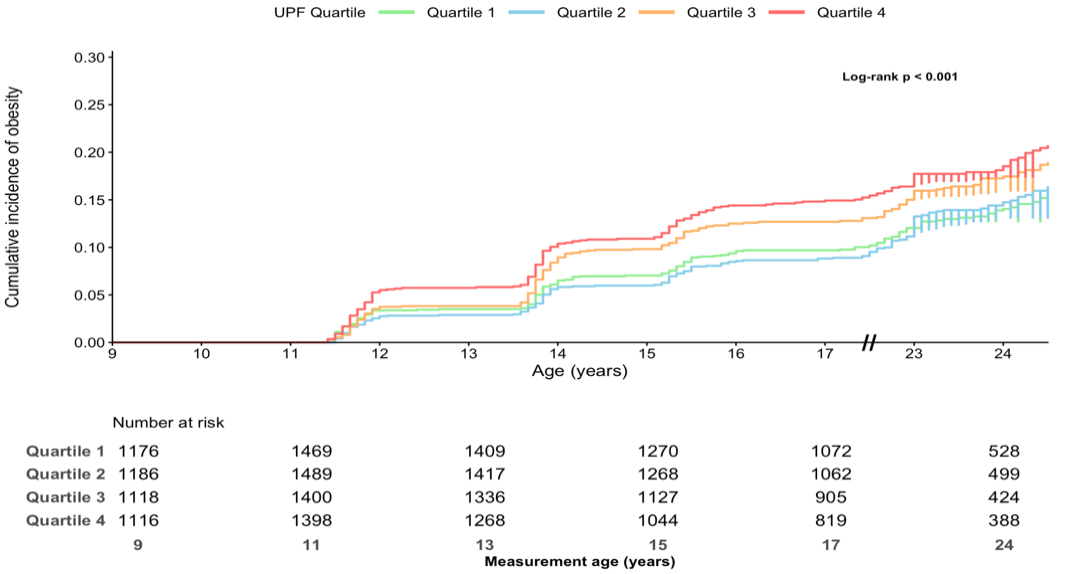

**D**

**C**

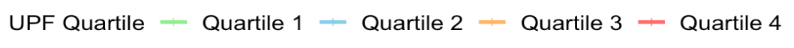

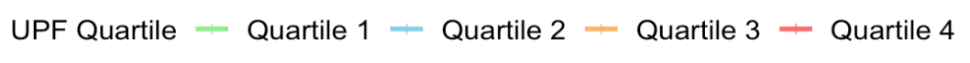

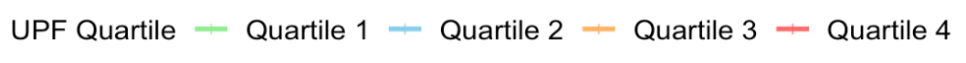

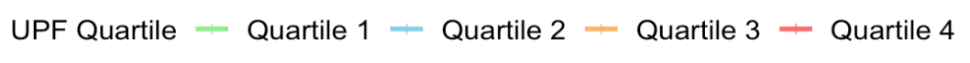

**B**

**A**

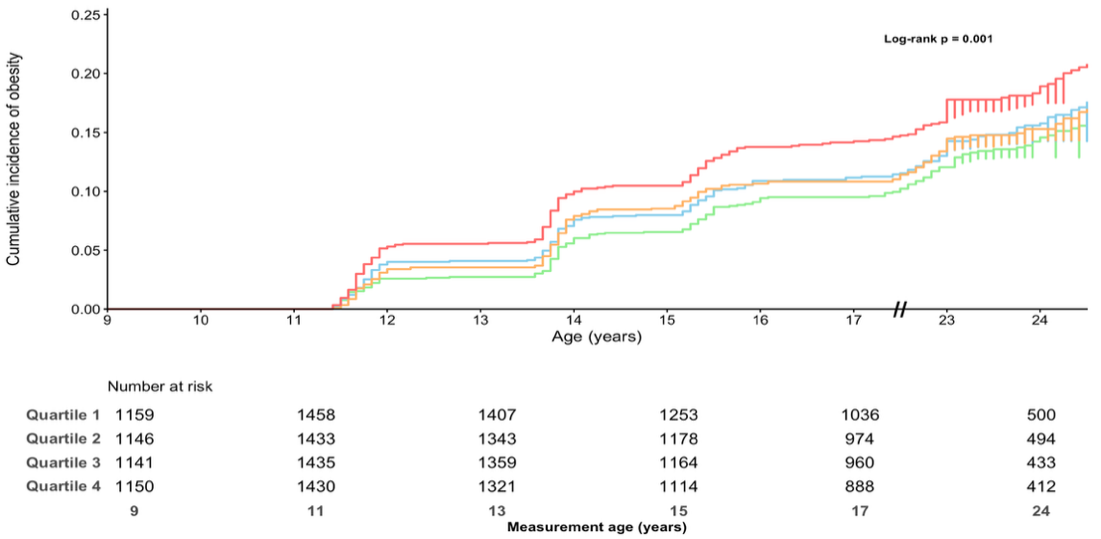

**Note: //** indicates an axis break. Ages 20–22 years were omitted from the x-axis due to a few incident obesity events during this period.

Curves represent 1 - Kaplan–Meier estimates of obesity-free survival (cumulative incidence of BMI-defined obesity). P values were calculated using the log-rank test. Curves are plotted against participants’ actual age at clinical assessment. Numbers at risk represent participants with a valid obesity assessment at each scheduled clinic visit who had not yet developed obesity, actual age at assessment may differ slightly from the scheduled visit age shown on the x-axis.

**Abbreviations:** UPF, ultra-processed foods; HFSS food, foods high in fat, salt, and sugar; g, grams; % g/day, percentage of total daily food and beverage intake (g/day) contributed by the exposure of interest; HFSS-UK, foods classified as high in fat, salt, and sugar according to the UK Food Standards Agency Nutrient Profile Model 2004-2005; HFSS-UK, foods classified as high in fat, salt, and sugar according to the UK Food Standards Agency Nutrient Profile Model 2018; HFSS-PAHO, foods classified as high in fat, salt, and sugar according to the Pan American Health Organization Nutrient Profile Model
